# Human genetic data evaluate, interpret and improve disease-relevant missense variant prediction

**DOI:** 10.64898/2026.12.09.26370062

**Authors:** Jeremy Guez, Trisha Karani, Emily Nason, Sophie Parsa, Gregory Rohlicek, Dinan H Elsyad, Ruchit Panchal, Julia Goodrich, Masahiro Kanai, F Kyle Satterstrom, Lethukuthula L Nkambule, Bram L Gorissen, Mark J Daly, Cotton Seed, Hilary K Finucane, Konrad J Karczewski

## Abstract

Missense variant effect predictors (VEPs) are widely used in human genetics and clinical variant interpretation, yet the biological determinants of their performance remain incompletely understood. Evaluating 18 VEPs across eight human genetic datasets, we show that method rankings depend on the selective regimes captured by each dataset. Decomposition into between-gene and within-gene components reveals consistent method-specific properties that explain part of this dependence. Further, clinically established predictors do not always generalize beyond ClinVar. We introduce a new label-free benchmark based on missense depletion in 230,747 previously unseen gnomAD v4 exomes, identifying biological information captured by current predictors and informative signals that remain underused. We integrate these analyses into GeneticsGym, a framework enabling users to benchmark, interpret and improve VEPs. Using population depletion as its only training signal, we develop CHIVES, an ensemble of existing predictors and biological features that achieves state-of-the-art performance on eight of the nine benchmarks.

## Introduction

Interpreting missense variation remains a central challenge in human genetics: missense variants make up a substantial fraction of coding variation, but only a small subset contributes meaningfully to disease^1,2^. Variant effect predictors (VEPs) are widely used to prioritize candidate disease variants and provide computational evidence in clinical interpretation^3,4^. Conservation-based, deep generative, and protein language models estimate protein effects or evolutionary fitness, population-genetic models estimate selection, and supervised clinical ensembles classify pathogenicity, while some methods combine several of these signals^5–10^. How informative these sources are for human genetic applications remains unclear, and because pathogenicity depends on disease mechanism, inheritance, penetrance and phenotype, no single dataset can provide a universal ground truth.

Available datasets also have practical limitations: many VEPs have been trained or tuned on clinically curated variant datasets such as ClinVar^11^ and HGMD^12^, creating circularity that can inflate performance on clinical variants^13^, and even temporal or blinded evaluations remain affected by clinical ascertainment^14,15^. Deep mutational scans, harmonized in ProteinGym^16^, correlate with clinical classifications^17^ but measure molecular effects in specific experimental settings that may not reflect disease mechanisms, and assess variant ranking within individual proteins rather than across genes. Human genetics provides complementary datasets spanning *de novo* disease cohorts, case–control sequencing, biobank associations, fine-mapped common variants, and population selection. Recent studies have evaluated subsets of these datasets using different predictors, metrics and rules for missing predictions^15,18–20^, choices that can make conclusions unstable^21^. It therefore remains unclear whether disagreements between datasets reflect analytical choices or genuine differences in the biological effects and selection regimes they capture.

Predicting the pathogenicity of a missense variant requires two distinct abilities. A variant affects health only if the substitution alters the protein and the protein contributes to disease risk: the first distinguishes consequential from tolerated substitutions within a gene (within-gene information), and the second prioritizes genes relative to one another (between-gene information)^22^. Several recent models build on this distinction^10,23,24^, and both within-gene performance and score interpretation vary across genes^25,26^. Yet the extent to which each VEP relies on within-gene versus between-gene information has not been quantified.

The biological information underlying within-gene performance is also poorly understood. Feature ablation and attribution have been used to interpret individual predictors^27,28^, but VEPs have not been systematically compared to determine which structural, evolutionary and biochemical signals they capture, how these signals relate to performance and which informative ones remain underused. Such an analysis requires an evaluation dataset with sufficient scale and minimal ascertainment bias, conditions that existing benchmarks do not jointly satisfy.

Population variation offers a way to address these questions without labeling individual variants. Pathogenic variants, particularly those underlying severe disease, tend to be under negative selection. Depletion relative to mutational expectation^2^ therefore provides a biologically relevant measure of VEP performance that can be evaluated at scale without clinical ascertainment bias. Previous depletion-based benchmarks^20^ relied on gnomAD v2.1.1, which itself informed the development of several predictors; an independent population dataset is needed to avoid this circularity.

Here, we introduce GeneticsGym, a harmonized framework for evaluating genome-wide missense VEPs. Evaluating 18 predictors across eight existing human genetic datasets, we show that their relative performance varies with the selective regimes these datasets capture, and that decomposing predictions into between-gene and within-gene components reveals stable, method-specific properties that explain part of this variation. From gnomAD v4^29^, we derive a label-free benchmark from 230,747 individuals included in neither gnomAD v2 nor UK Biobank^2,30^, whose scale allows us to dissect the structural, evolutionary and amino-acid information underlying predictor performance. Finally, we develop the Combined Human-variation Informed Variant Effect Score (CHIVES), an ensemble with population depletion as its only training signal, which outperforms all evaluated predictors on independent *de novo* and case–control datasets and matches the best of them on clinical variants.

## Results

### VEP evaluations are heterogeneous and claims are weakly supported

We surveyed 94 variant effect predictors using LLM-assisted structured literature extraction (Methods, Supplementary Note 1 and Supplementary Table 1) and identified three limitations in current benchmarking practice. First, most papers (70%) evaluated their method on at least one custom dataset, limiting comparability across studies. Second, approximately a quarter of all papers evaluated their method on ClinVar using AUROC alone (Fig. 1a; Extended Data Fig. 1a). This matters because predictors are mostly used to prioritize top-ranked variants in clinical settings^4,31^, whereas AUROC summarizes the entire ranking and can favor a different method (Extended Data Fig. 1b). Third, 79.1% of papers claimed state-of-the-art performance, yet 34.7% of these claims were supported by custom datasets alone or at most two established datasets (Fig. 1b).

**Fig. 1.**
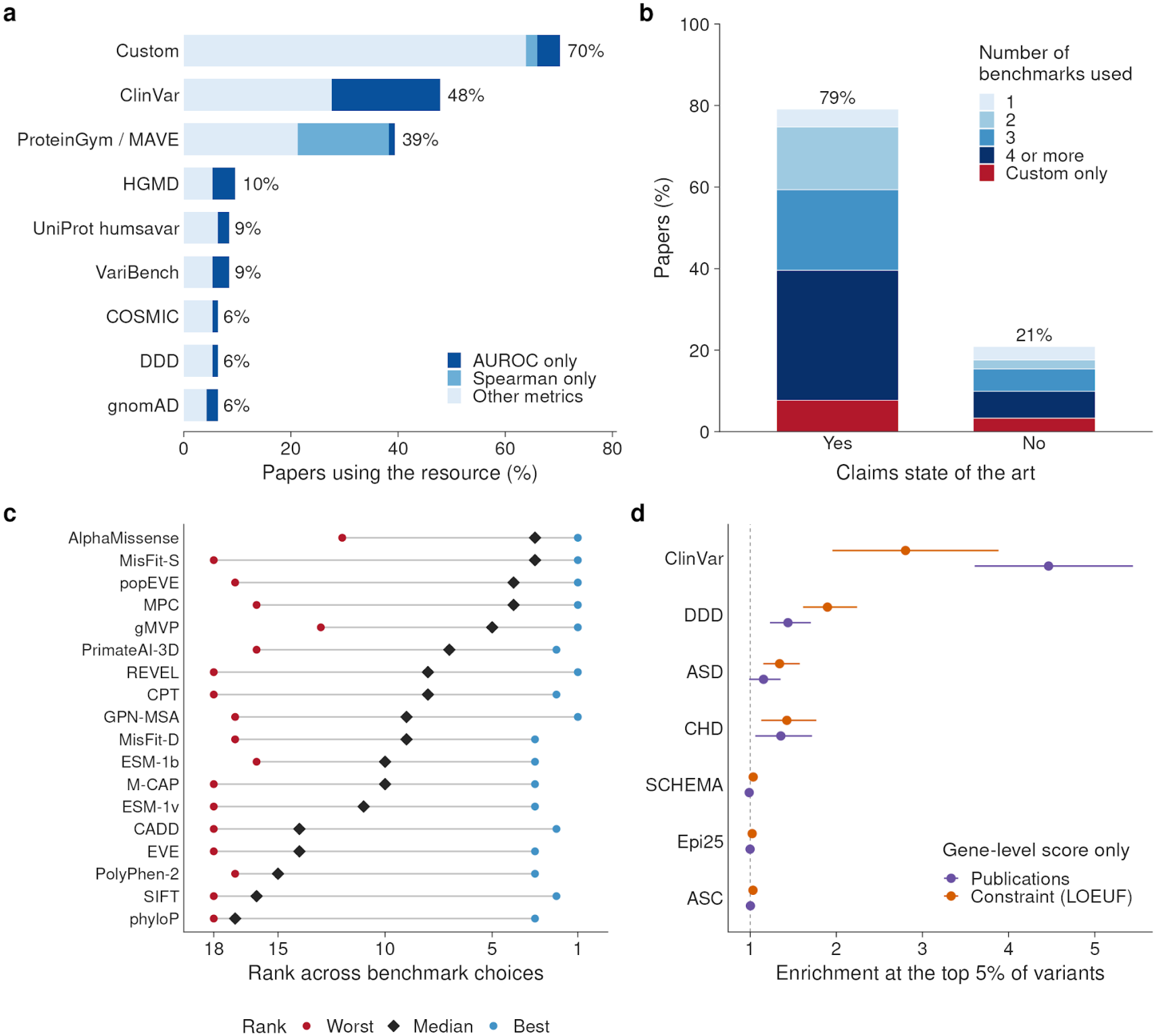
Benchmarking practice is heterogeneous and conclusions are highly sensitive to analytical choices. **a**, Most-used benchmark datasets across the 94 surveyed variant effect predictors (% of papers); shading marks papers reporting only AUROC or only Spearman correlation; the lightest shade covers every other metric or combination of metrics. **b**, Proportion of papers claiming state-of-the-art performance, stratified by the number of datasets supporting the claim; a paper counts as custom only when none of its datasets is used by another surveyed method. **c**, Method-rank sensitivity across a multiverse of 8 datasets × performance metrics × merging schemes (head-to-head, outer, inner): for each of 18 methods, the best (red), median (black) and worst (blue) rank attained. For fine-mapped GWAS, the percentile cutoffs are computed over the variants of the dataset (Methods). **d**, Enrichment at the top 5% of variants of scores that only know the gene, publication count (purple) and gene constraint (LOEUF, orange), on each dataset, with 95% CIs from 10,000 bootstrap resamplings of genes; on the same resamplings, publication count exceeds LOEUF on ClinVar (ratio 1.59, 95% CI 1.20–2.20, P < 0.001) and falls below it on DDD (ratio 0.76, 95% CI 0.61–0.94, P = 0.01; two-sided paired tests).

### Evaluations are highly sensitive to analytical choices

Following Raji et al.^32^, we define a benchmark as a combination of a dataset and a performance metric. We performed a multiverse analysis^33^, evaluating 18 methods (Supplementary Table 2) across eight human genetic datasets (Supplementary Table 3), six performance metrics (AUROC, AUPRC, pAUC and enrichment at the top 1%, 5% and 10%) and three merging schemes (head-to-head, outer and inner join; Methods). Every method ranked among the top three under at least one combination of analytical choices, yet ranked in the bottom half under another (Fig. 1c). Method rankings were most sensitive to the choice of dataset, followed by the performance metric, with little effect of the merging scheme (Extended Data Fig. 1c; Supplementary Notes 2 and 3).

A further challenge in VEP evaluation is clinical ascertainment. ClinVar, in particular, is strongly ascertained at the gene level^13,15^, as variant interpretation guidelines prioritize genes previously implicated in disease^34^ and biomedical research concentrates on a minority of well-studied genes^35^. Accordingly, half of ClinVar’s pathogenic variants are concentrated in only 175 genes, in line with previous estimates^36^, compared with 2,306 for case variants in DDD (Extended Data Fig. 2a; Supplementary Note 4). Publication count alone is more predictive of pathogenicity than gene constraint (LOEUF) on ClinVar (top-5% enrichment: 4.5 versus 2.8), whereas the reverse holds on DDD (1.4 versus 1.9; Fig. 1d; Extended Data Fig. 2b; Supplementary Note 4). ClinVar evaluation thus favors predictors that capture gene ascertainment over those that capture selective constraint.

### Method rankings vary across datasets along a spectrum of selection

Variant effect predictors are often used to prioritize a small number of candidate variants in clinical settings^4,31^, making performance among top-ranked variants more relevant than AUROC (Extended Data Fig. 1b). We therefore adopt top-5% enrichment as our primary metric (top 10% and 1% in Supplementary Note 3). Enrichment has a direct biological interpretation: it measures how much more frequently case than control variants are prioritized. On DDD, it yields significant differences (one-sided P < 0.05) in 22 of the 36 pairwise comparisons among the nine leading methods, compared with only 8 for AUROC. AUPRC and partial AUROC offer similar discriminatory power (22 and 24, respectively) but lack this direct interpretation (Methods; Fig. 2a; Extended Data Fig. 3a–c,e). For de novo cohorts, we also report the observed-to-expected ratio among top-ranked variants, which requires no controls and increases statistical power when they are scarce, as in DDD (Extended Data Figs. 3d,e and 4b,d; Supplementary Note 3.8).

**Fig. 2.**
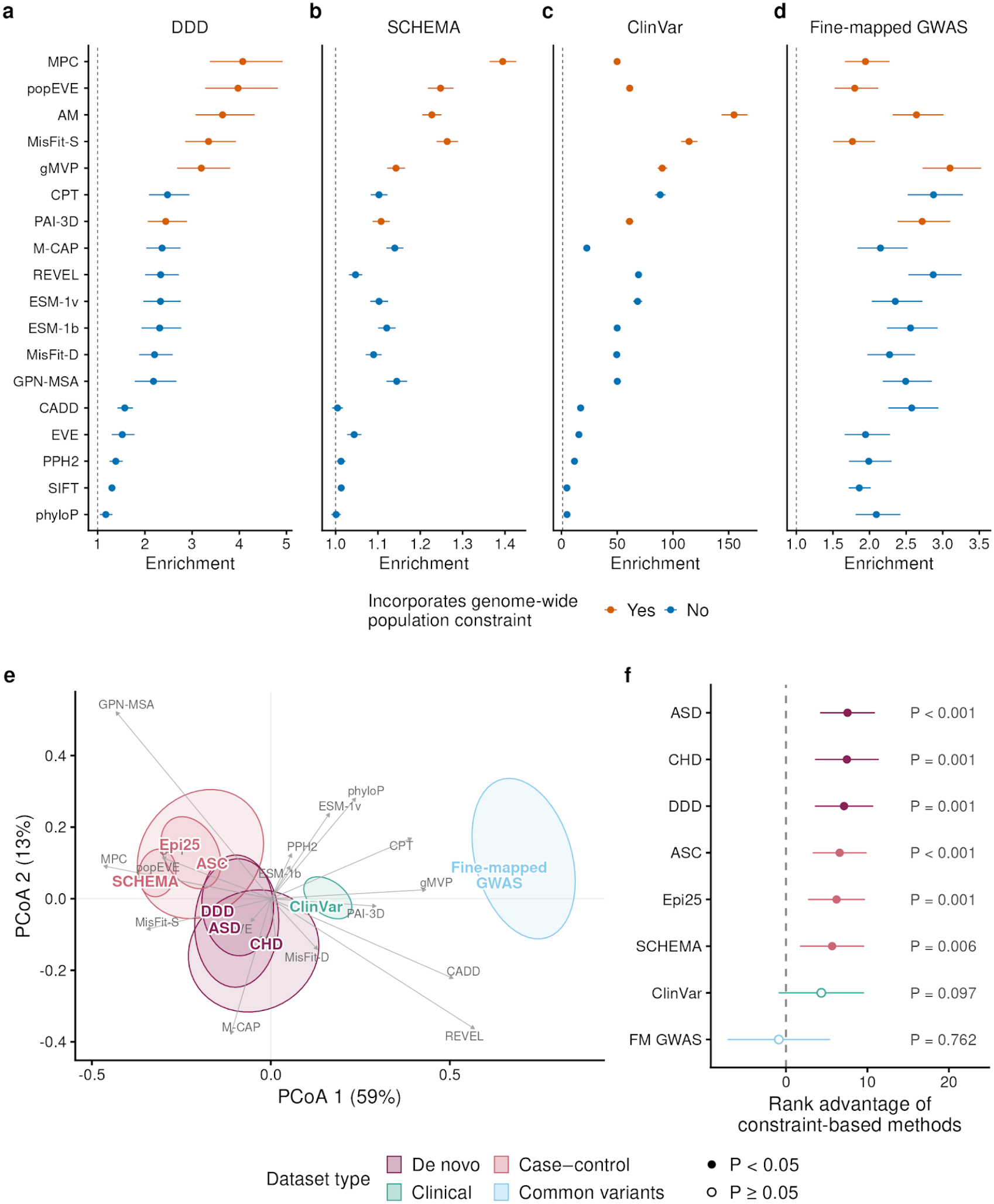
Enrichment-based comparison of variant effect predictors across datasets. **a–d**, Enrichment at the top 5% of scores of the 18 methods, outer merge, with 95% confidence intervals, colored by whether the method incorporates genome-wide population constraint (Methods), on DDD (a), SCHEMA (b), ClinVar (c) and fine-mapped GWAS (d). Methods are ordered by DDD enrichment in every panel (AM, AlphaMissense; PAI-3D, PrimateAI-3D; PPH2, PolyPhen-2); dashed line, no enrichment. The top 5% is genome-wide, except for fine-mapped GWAS, where it is taken over the variants of the dataset (Methods). Other datasets, Extended Data Fig. 4; inner merge, Supplementary Fig. 4. **e**, Multiverse ordination of the datasets: principal coordinate analysis of the rankings of the 18 methods (1 − Kendall τ_b_) across combinations of dataset and metric (outer merge; enrichment at the top 10% and 5%, AUPRC and partial AUROC at 5%; Methods). Each dataset is shown as the 95% ellipse of its top-5% ranking over 200 gene-level Poisson bootstrap replicates projected onto the axes, labelled at their mean; grey arrows, Spearman correlation of each method’s reversed rank with the two axes. **f,** Ranks gained by the methods that incorporate genome-wide population constraint over the other methods on each dataset, adjusted for publication year (regression coefficient across the 16 methods other than phyloP and MisFit-D, with 95% confidence interval; Methods); filled points, P < 0.05 (two-sided Freedman–Lane permutation test). FM GWAS, fine-mapped GWAS. In **e** and **f**, datasets are colored by type.

We compared the 18 methods across eight datasets: three *de novo* disease cohorts (DDD, ASD and CHD), three rare-variant case–control cohorts (ASC, Epi25 and SCHEMA), ClinVar and fine-mapped GWAS (Methods; Fig. 2a–d; Extended Data Fig. 4; Supplementary Note 3 and Supplementary Table 4). These datasets differ in dynamic range, statistical power, and training circularity. DDD, Epi25, SCHEMA, and ClinVar yield significant differences in 73–93% of pairwise method comparisons, compared with 36–50% for the smaller *de novo* cohorts, ASC and fine-mapped GWAS (Supplementary Fig. 5). Training circularity is most severe for ClinVar, whose labels were used to train several methods (Supplementary Note 4).

Biologically, these datasets differ in the strength of selection acting on their variants^37^. *De novo* and rare-variant case–control cohorts are enriched for variants under purifying selection, whereas fine-mapped GWAS requires variants common enough to achieve statistical power, excluding the rarest, most strongly selected alleles. ClinVar spans an intermediate mixture of selection regimes. Principal coordinate analysis of method rankings across datasets and metrics recovers this spectrum (Methods): the first axis (59% of the variation) separates rare-variant cohorts from fine-mapped GWAS, with ClinVar in between (Fig. 2e). MPC, popEVE, and MisFit-S point toward the strong-selection end, whereas REVEL, CADD, and CPT point toward ClinVar and fine-mapped GWAS.

Consistent with population depletion reflecting purifying selection, methods incorporating genome-wide population constraint rank 5.7–7.6 places higher in the *de novo* and rare-variant case–control cohorts (P ≤ 0.006; Fig. 2f). Their advantage is weaker on ClinVar (4.3 places; P = 0.10) and absent in fine-mapped GWAS (P = 0.76).

### Between-gene and within-gene predictive strengths shape method rankings across benchmarks

We hypothesized that differences in method rankings partly arise because predictors specialize in between-gene or within-gene prediction, and datasets preferentially favor one of these two abilities. To evaluate these abilities separately, we derived two scores for each method: the mean score of each gene (between-gene score) and the percentile of each variant within its gene (within-gene score).

We first asked whether different datasets favor different predictive abilities. Across methods, overall performance on DDD was more strongly correlated with between-gene than with within-gene performance (Pearson r = 0.92 versus 0.64, P = 0.004; Fig. 3a,b), whereas the reverse held on ClinVar (r = 0.58 versus 0.86, P < 0.001; Extended Data Fig. 5a–c). This is largely because ClinVar benign variants are selected for evidence of benignity and score lower within their genes than unselected DDD controls (Supplementary Notes 4.5 and 4.6). Deep mutational scans (DMS) from ProteinGym^16^, an independent within-gene benchmark, showed the same alignment: performance on DMS correlated with overall performance on ClinVar but not on DDD (r = 0.40 and 0.00), rising to 0.72 and 0.27 when predictors were evaluated within genes (Extended Data Fig. 6). Thus, ClinVar and DMS favor within-gene prediction, whereas *de novo* disease cohorts such as DDD favor between-gene prediction.

**Fig. 3.**
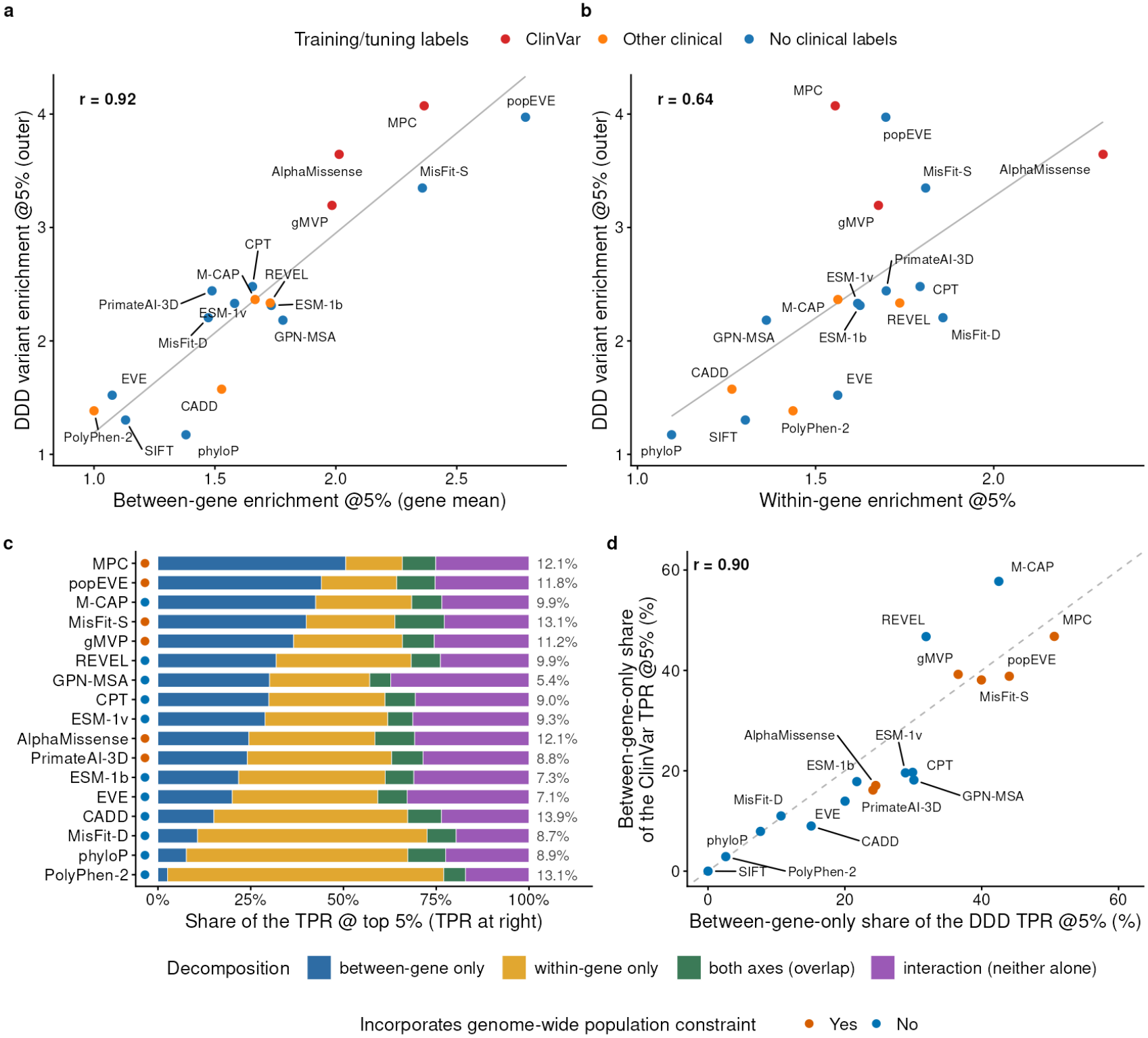
Between-gene and within-gene contributions to variant effect predictors (DDD). **a,b**, Cross-model relationship between each method’s overall DDD variant-level enrichment at the top 5% (outer merge) and its between-gene (a) and within-gene (b) component enrichment; Pearson r across methods annotated top-left, points colored by use of clinical labels: trained or tuned on ClinVar, trained on other curated disease mutations or using a score trained on them, or none (Supplementary Table 2). **c**, For each method (all evaluated methods except SIFT), the variants in the genome-wide top 5%, partitioned into between-gene only (gene mean in the top 5%), within-gene only (in the top 5% of its gene), both, or neither alone (interaction), as shares of the true-positive rate over positives; the rate itself is printed at the end of each bar. Methods are ordered by decreasing between-gene-only share; dots mark those that incorporate genome-wide population constraint. **d**, Between-gene-only share of the true-positive rate on DDD (x) versus ClinVar (y), for all evaluated methods; dashed line y = x, Pearson r across methods annotated top-left; Spearman ρ = 0.96 and intraclass correlation coefficient (ICC) = 0.88 (false-positive rate, Extended Data Fig. 5: ρ = 0.92, ICC = 0.72). The ClinVar counterparts of a–c and the decomposition of the DDD false-positive rate are in Extended Data Fig. 5.

To quantify each predictor’s reliance on between-gene and within-gene information, we partitioned its genome-wide top 5% according to whether variants were selected by the between-gene score, the within-gene score, both, or their interaction (Methods; Fig. 3c; Extended Data Fig. 5d–f). The between-gene-only fraction of DDD true positives ranged from 51% for MPC, which incorporates gene constraint, to 3% for PolyPhen-2. These fractions were highly consistent between DDD and ClinVar (Spearman ρ = 0.96 for true positives and 0.92 for false positives; Fig. 3d), indicating that this balance is a property of the predictor.

Finally, we tested whether predictor–benchmark alignment explains differences in method rankings. We quantified each method’s relative strength in between-gene prediction as the ratio of between-gene to within-gene enrichment on ClinVar. This ratio predicted differences in method rankings between DDD and DMS: methods stronger between genes ranked higher on DDD, whereas those stronger within genes ranked higher on DMS (Spearman ρ = 0.81, P = 4 × 10^−5^; Supplementary Note 5 and Supplementary Fig. 11a). Thus, differences in method rankings across benchmarks partly arise from the alignment between predictor strengths and the abilities favored by each benchmark.

### Within-gene evaluation reduces the impact of clinical ascertainment

Separating between-gene and within-gene prediction also allows us to remove the gene-level ascertainment of ClinVar, in two steps. First, following previous studies^9,15,38^, we randomly downsampled the more frequent class within each gene with both classes, yielding 35,705 pathogenic and 35,705 benign variants across 3,674 genes (“balanced ClinVar”; Methods). Half of the pathogenic variants now lie in 331 rather than 175 genes, still far fewer than in DDD (2,306; Extended Data Fig. 7a). Second, we took each method’s top 5% within genes rather than genome-wide, so that balanced ClinVar measures only within-gene ranking (Methods; Extended Data Fig. 7b). Performance on balanced ClinVar closely follows within-gene performance on original ClinVar (Spearman ρ = 0.95; Supplementary Note 4.4), so within-gene evaluation, rather than balancing itself, largely determines method rankings.

This correction removes both desirable biological differences between genes, captured by gene constraint, and undesirable clinical ascertainment toward well-studied genes, captured by publication count. Accordingly, methods tracking either feature lost the most enrichment (partial Pearson r = 0.57 and 0.51; permutation P = 0.015 and 0.037; Extended Data Fig. 7b–d; Supplementary Note 4.4). For example, MPC, which tracks constraint most strongly, and REVEL, which tracks publication count most strongly, fall from 11th to 13th and from 5th to 8th, whereas EVE, which tracks neither, rises from 15th to 11th.

### A label-free population benchmark based on unseen variation

Existing datasets have distinct limitations. *De novo* cohorts provide clinically grounded evaluations under strong selection, but their small sample sizes limit statistical power (Supplementary Fig. 5). ClinVar provides greater power but, even after the correction described above, retains variant-level ascertainment through clinical curation (Supplementary Note 4), heterogeneous penetrance and selective effects, and training circularity. Case–control datasets can favor methods incorporating genome-wide population constraint when their controls overlap with population resources used during predictor development: in SCHEMA and Epi25, restricting analyses to variants absent from gnomAD v2 and UK Biobank significantly reduced the advantage of these methods (Supplementary Note 3.3).

We therefore developed a label-free population benchmark based on rare missense variation in 230,747 gnomAD v4 exomes from individuals included in neither gnomAD v2 nor UK Biobank, a sample unavailable to any evaluated method during training or tuning (Methods; Supplementary Note 6). It measures the depletion of rare variation among each predictor’s top 5% of missense variants, from 0 (missense background) to 1 (complete depletion), within genes and genome-wide across the 47.3 million missense variants scored by all methods. This benchmark combines the strong selection of de novo cohorts with the statistical power of ClinVar: it clustered with rare-variant cohorts on the strong-selection side of the principal coordinate analysis, and 152 of 153 pairwise method comparisons were significant at P < 0.001 (Extended Data Fig. 8a,b).

Within-gene and genome-wide depletion ranked methods differently (P = 4 × 10^−37^; Fig. 4a), with methods incorporating genome-wide population constraint performing relatively better genome-wide (P = 4 × 10^−4^). Partitioning genome-wide depletion as in Fig. 3 (Fig. 4b) yielded between-gene and within-gene fractions consistent with those in DDD and ClinVar (Spearman ρ = 0.70–0.91; Fig. 3c and Extended Data Fig. 5e). Despite contributing less to depletion on average than within-gene ranking alone (21% versus 46%), between-gene ranking alone better predicted genome-wide performance (ρ = 0.91 versus 0.54; P < 0.001, bootstrap of genes), as on DDD and ASD (Fig. 3a,b and Extended Data Fig. 5a), where strong selection makes gene identity particularly informative.

**Fig. 4.**
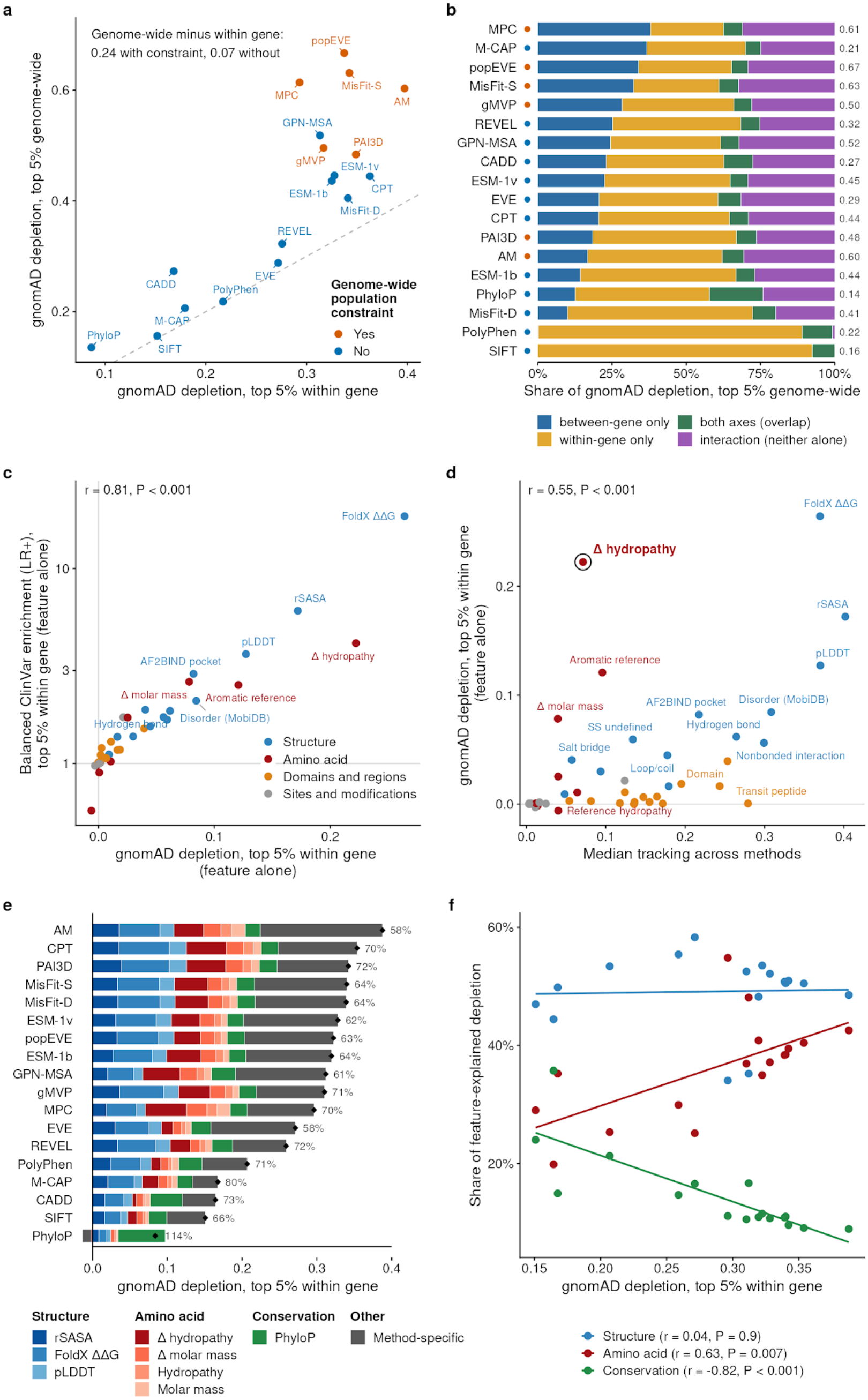
Rare missense depletion in gnomAD provides a label-free benchmark of method performance and its mechanistic basis. Depletion, D = 1 − (O/E)/ρ, compares the observed-to-expected ratio of rare variants in a set (O/E) with that of all missense variants (ρ; Methods). It is measured in the new cohort (230,747 gnomAD v4 exomes of individuals in neither gnomAD v2 nor UK Biobank), on the 47.3 million missense variants scored by all methods. **a**, Depletion among the top 5% of variants within each gene (x axis) and genome-wide (y axis) for 18 methods, colored by whether the method incorporates genome-wide population constraint. Dashed line, equality. **b**, Partition of genome-wide depletion into between-gene only, within-gene only, both and interaction components, shown as shares of each method’s depletion (printed at the end of each bar); methods are ordered by between-gene-only share and dots are colored as in a. **c**, Each of the 44 residue and site features used alone as a score, oriented as methods use it: within-gene gnomAD depletion (x axis) versus within-gene balanced ClinVar enrichment (y axis, log scale), colored by feature family. **d**, Median tracking of each feature across methods (absolute within-gene Spearman correlation between score and feature, averaged across genes) versus its within-gene gnomAD depletion used alone; Δhydropathy is circled. **e**, Shapley decomposition of within-gene depletion among eight features transformed to within-gene percentiles, grouped into structural, amino-acid and conservation features; gray denotes the method-specific remainder. Labels show the proportion attributed to the eight features. **f**, Share of the feature-explained within-gene depletion attributed to structural, amino-acid and conservation features (from e) versus within-gene depletion, for the 17 methods other than phyloP. Pearson r is shown in c, d and f. Panels c–f use the within-gene top 5%.

### Residue features explain method performance

Using the gnomAD benchmark, we examined how well predictors capture 44 structural, evolutionary, biochemical and functional residue features and how these features relate to within-gene performance. For each feature, we measured the average within-gene correlation between predictor scores and feature values (feature tracking) and evaluated its predictive performance when used alone (feature informativeness; Methods; Supplementary Tables 7 and 8). Features informative on gnomAD were also informative on balanced ClinVar (Pearson r = 0.81; Fig. 4c), and the most informative features tended to be those most closely tracked by predictors (r = 0.55; Fig. 4d). However, some informative features remain underused. Change in amino-acid hydrophobicity (Δhydropathy) was the second most informative feature on gnomAD despite low median tracking (0.071), outperforming the same five established predictors on gnomAD and SCHEMA when used alone (Extended Data Fig. 9a,b). In contrast, FoldX ΔΔG, the most informative feature on gnomAD, DDD and SCHEMA, was already closely tracked (0.370). Although within-gene performance varied across gene types, method rankings and feature informativeness were consistent (Supplementary Note 7).

Using an extended Shapley analysis of eight selected features, we attributed 33% of within-gene depletion to structural features, 24% to amino-acid features and 10% to conservation, with 33% remaining method-specific (Fig. 4e; Methods). Methods with a greater relative contribution from amino-acid features performed better within genes (Pearson r = 0.63, P = 0.007; Fig. 4f), particularly those with larger Δhydropathy contributions (r = 0.68, P = 0.003). The relative contribution of structural features was unrelated to performance (r = 0.04, P = 0.9), whereas that of conservation was negatively correlated with performance (r = −0.82, P < 0.001). Thus, while structural features are broadly exploited across predictors, amino-acid features, particularly Δhydropathy, distinguish the best-performing methods and offer opportunities for improvement.

### gnomAD depletion as a training target

Having established gnomAD depletion as a benchmark, we next asked whether this population-level signal could serve as a training target for an ensemble model without clinical labels. Population variation already provides direct or indirect training signal for several variant effect predictors, including AlphaMissense^9^, PrimateAI-3D^39^, MisFit^10^, MPC^40^ and popEVE^23^. We fitted gradient-boosted Poisson models to predict observed from expected missense counts in the old cohort (individuals in gnomAD v2 or UK Biobank), comparing three models: seven residue features alone; features plus gene-level loss-of-function constraint (gnomAD v2 LOEUF^2^); and features plus the 18 published methods (CHIVES).

On the independent cohort of 230,747 individuals, CHIVES outperformed all published methods both within genes (0.437 versus 0.397 for AlphaMissense; P = 5 × 10^−113^) and genome-wide (0.750 versus 0.667 for popEVE; P = 2 × 10^−80^; Fig. 5a), and remained the best method on variants absent from gnomAD v2 and UK Biobank (Supplementary Note 6.5). Residue features alone reached 0.348 within genes and 0.343 genome-wide, which would rank fourth and twelfth among the 18 published methods; adding gene-level constraint raised these to 0.376 and 0.581 (second and fifth).

**Fig. 5.**
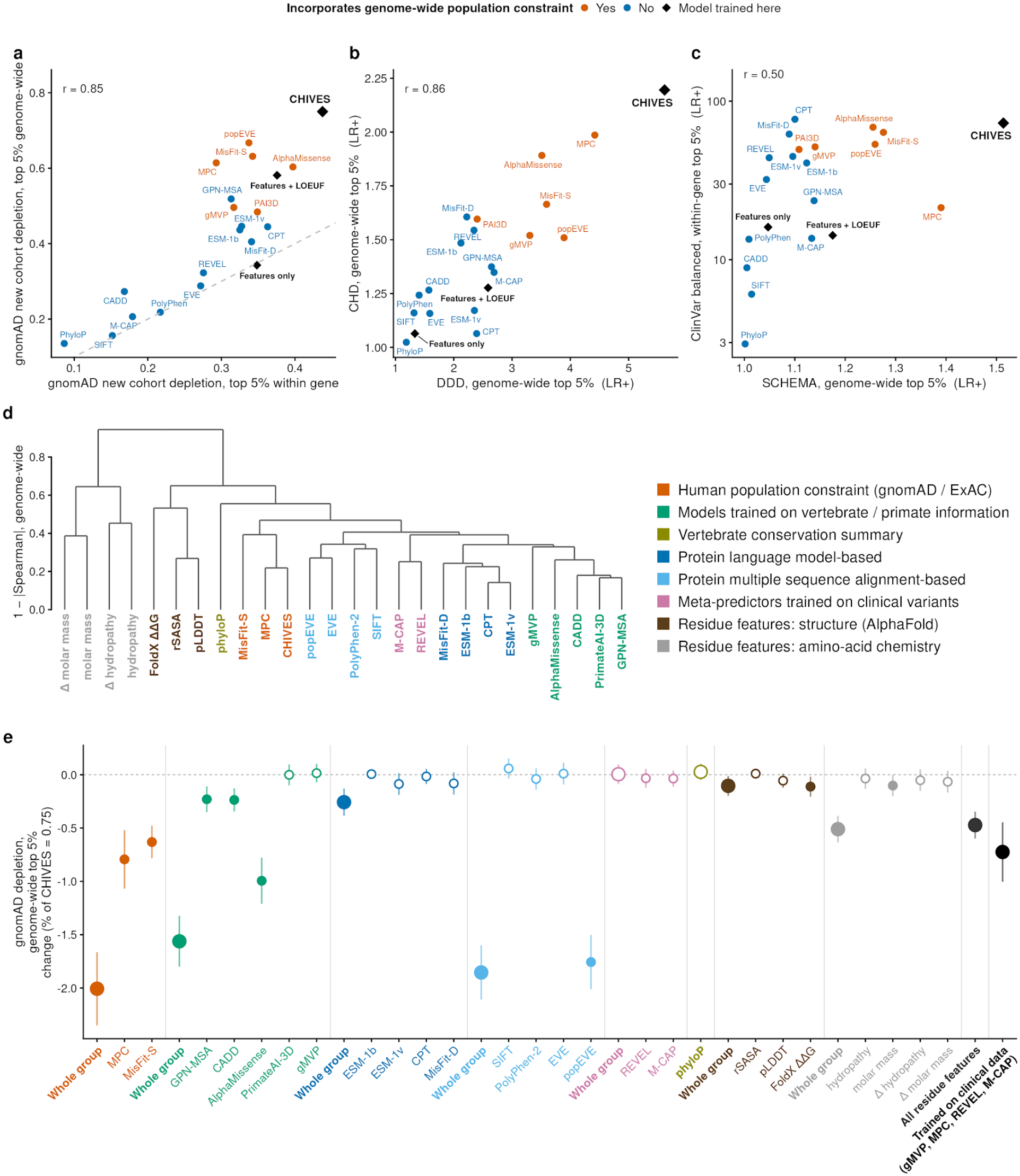
Models trained on gnomAD depletion generalize to independent clinical datasets. Three models were fitted on depletion in the old cohort (gnomAD v4 exomes of gnomAD v2 and UK Biobank participants) and evaluated in the new cohort (the other 230,747 exomes): Features only, seven residue features; Features + LOEUF, features plus gene-level loss-of-function constraint (LOEUF, gnomAD v2.1.1); CHIVES, features plus the 18 published scores. **a**, Depletion among the top 5% within genes and genome-wide. Diamonds denote models trained here; circles denote published methods, colored as in Fig. 4a. **b**, Enrichment at the genome-wide top 5% in DDD and CHD. **c**, Enrichment at the genome-wide top 5% in SCHEMA and within-gene top 5% in balanced ClinVar (Methods). The y axis is logarithmic. Pearson r is shown in a–c. **d**, Clustering of the 18 published methods, CHIVES and the seven residue features (average linkage on 1 − |Spearman ρ|, genome-wide); names are colored by source of information. **e**, Change in genome-wide gnomAD depletion (top 5%) when CHIVES is refitted without each group in d (“Whole group”, large points), then without each of its members alone (small points), without all residue features, and without the four methods trained on clinical data (gMVP, MPC, REVEL and M-CAP), relative to the complete model. Filled points, two-sided P < 0.05 (delta method clustered on genes); bars, 95% confidence intervals. All panels are restricted to variants scored by all 18 methods (inner merge; Methods).

Across the eight other datasets, CHIVES achieved state-of-the-art performance on seven, with fine-mapped GWAS as the only exception (Fig. 5b,c and Supplementary Table 9). CHIVES achieved the highest enrichment in all six *de novo* and rare-variant case–control cohorts, significantly outperforming the best published method in SCHEMA, Epi25 and DDD. Restricting evaluation to variants absent from its training cohort, CHIVES remained first on SCHEMA and tied for first on Epi25 (Supplementary Note 3.3). On balanced ClinVar, CHIVES performed comparably to the best published method, CPT (72.7 versus 76.9; P = 0.69). It also led or matched the best published method at the top 10% and 1% of scores (Supplementary Note 8 and Supplementary Figs 14 and 15). On fine-mapped GWAS, CHIVES ranked eighth of 19, although not significantly below the best method, REVEL (2.16 versus 2.63; P = 0.11; Supplementary Note 8.5), consistent with its training on depletion of strongly selected variants that are too rare for association studies (Fig. 2f). Calibration using the ClinGen procedure^4^ supported Strong pathogenic (PP3) and Moderate benign (BP4) evidence, with these evidence strengths retained on ClinVar variants classified after calibration (Supplementary Note 8 and Supplementary Table 11).

To identify complementary sources of information, we refitted CHIVES after removing individual predictors or groups of correlated inputs (Fig. 5d,e). Removing any single predictor changed genome-wide depletion by at most 1.0%, except popEVE (−1.8%), whereas removing the groups capturing human population constraint, vertebrate and primate information or protein alignments reduced it by 1.6–2.0%; protein language models (−0.3%) and clinical meta-predictors (0.0%) were nearly redundant. Consistent with our residue feature analysis, removing amino-acid chemistry reduced within-gene depletion by 5.4% but genome-wide depletion by only 0.5% (Extended Data Fig. 10). On balanced ClinVar, removing the four methods trained on clinical variants reduced enrichment by 19% (P = 0.05). Thus, individual predictors are largely redundant, whereas distinct sources of biological information provide complementary signal.

### GeneticsGym: automated evaluation of new predictors

To make these analyses reusable, we release GeneticsGym, an automated pipeline that applies the evaluation framework of this study to any new missense predictor. Given a table of scores, it harmonizes the new method with the 18 evaluated predictors, evaluates it on all nine datasets across the multiverse of analytical choices, decomposes its performance into between-gene and within-gene components and quantifies which residue features it tracks. It then adds the new score to CHIVES and retrains the ensemble, testing whether the method improves prediction beyond existing ones, as in Fig. 5e (Code availability).

## Discussion

In this study, we show that differences in VEP performance reflect both properties of the evaluation datasets and intrinsic properties of the predictors. GeneticsGym harmonizes 18 predictors across nine human genetic datasets and interprets their performance by separating between-gene and within-gene prediction and identifying the biological features underlying within-gene performance. We introduce a label-free benchmark based on rare missense depletion in 230,747 gnomAD v4 exomes absent from earlier population resources, providing the statistical power to dissect the biological information underlying prediction. Using population depletion as a training signal, we develop CHIVES, which achieves state-of-the-art performance on eight of these nine datasets.

Our results argue against treating variant effect prediction as a single prediction problem with a universally appropriate benchmark. The strength of purifying selection provides a biological axis along which differences in predictor performance across human genetic datasets can be understood. Methods incorporating genome-wide population constraint perform particularly well in rare-variant disease cohorts, where variants tend to be under strong selection, but their advantage diminishes in ClinVar and disappears in fine-mapped GWAS. Differences in method rankings across benchmarks thus reflect, in part, the relative importance of different biological signals, highlighting the need to evaluate predictors across multiple datasets relevant to their intended applications.

This has particular implications for predictors trained or calibrated on clinically curated variants. Evaluating these methods primarily on ClinVar risks reinforcing ascertainment and circularity, particularly as computational predictions increasingly contribute to clinical classifications^13,41^. REVEL illustrates this concern. It is recommended by ClinGen expert panels for computational evidence in clinical variant classification^4,42,43^ and performs relatively well on ClinVar (5th of 18). However, its scores track publication count per gene more closely than those of any other method, suggesting that part of its apparent performance reflects which genes are well studied rather than variant-level discrimination. Consistent with this, REVEL falls to 8th on balanced ClinVar and has a mean rank of 9.7 across the six *de novo* and case–control cohorts. Independent human genetic benchmarks are therefore needed to assess the generalizability of clinically established predictors.

Our analyses provide two complementary levels of predictor interpretability. First, the between-gene and within-gene decomposition extends previous efforts to distinguish within-protein prediction from proteome-wide calibration^23,26,44^ by showing that each predictor has a characteristic balance of these two abilities that remains consistent across datasets. A predictor optimized to distinguish damaging from tolerated substitutions within proteins may not be optimal for disease variant prioritization across genes. This distinction is particularly relevant when using functional assays to evaluate predictors intended for clinical applications, as such assays assess within-gene prediction but not the ability to prioritize disease-relevant genes.

Second, we identify the biological features underlying within-gene performance. Previous work has linked VEP performance to conservation, protein structure and residue properties^25,45,46^. We extend this by systematically comparing how predictors capture these features and how their contributions relate to performance. Notably, we show that some highly informative features, such as changes in hydrophobicity, remain poorly captured by current predictors. The performance of a model trained on only seven residue features further demonstrates how informative a small set of biological features can be relative to more complex predictors.

CHIVES demonstrates that population depletion can serve as a training signal for disease-relevant variant prediction without direct clinical supervision. Its ablations show that, while most individual predictors are redundant, distinct sources of biological information remain complementary. Population constraint, vertebrate and primate models, protein alignments and amino-acid chemistry each contribute information not fully captured by the others. These results suggest that future gains may come from integrating complementary biological signals rather than additional predictors encoding similar information. As population sequencing datasets grow, an increasing fraction of the information on selection will lie in the site frequency spectrum rather than in variant presence or absence^24,29^, offering a natural extension to the CHIVES training framework.

Several limitations remain. Some disease cohorts have limited statistical power to distinguish predictors, while others overlap with the data used to train some predictors. Balancing ClinVar reduces gene-level ascertainment but does not eliminate variant-level ascertainment or circularity. Our feature attribution analyses quantify the biological information captured by predictors but cannot establish whether predictors directly use these features or capture them through correlated information. Importantly, gnomAD depletion measures negative selection rather than pathogenicity; the relationship between the two depends on penetrance, disease mechanism, age of onset and reproductive consequences. Pathogenic variants causing late-onset diseases, for example, may be weakly depleted despite substantial clinical consequences. CHIVES inherits this limitation from its training signal and may indirectly inherit clinical ascertainment and circularity from its component predictors. Its population-based training also favors strongly selected variants, which likely explains its lower rank on fine-mapped GWAS.

Together, our results highlight the importance of understanding what variant effect predictors capture, rather than evaluating their performance alone. By integrating complementary human genetic benchmarks, predictor interpretation and population-based training, GeneticsGym provides a framework for developing, evaluating and interpreting missense variant effect predictors, paving the way for more accurate predictors whose strengths and limitations can be matched to specific applications.

## Data Availability

All data produced in the present study are available online at https://doi.org/10.5281/zenodo.23072078 (harmonized variant scores, benchmark datasets, gnomAD observed and expected missense counts and residue features) and https://github.com/jeremyguez/genetics-gym (GeneticsGym software and code to reproduce all analyses and figures). CADD, M-CAP, PrimateAI-3D, REVEL and FoldX scores are not redistributed because of their licenses and can be obtained from their original sources (Supplementary Table 2). All human genetic data analysed are publicly available from gnomAD, ClinVar, the SCHEMA, Epi25 and ASC browsers, and the supplementary tables of the cited publications.

https://github.com/jeremyguez/genetics-gym

https://gnomad.broadinstitute.org

https://ftp.ncbi.nlm.nih.gov/pub/clinvar/

https://schema.broadinstitute.org/downloads

https://epi25.broadinstitute.org/downloads

https://asc.broadinstitute.org/downloads

## Methods

### Literature survey

We compiled 96 variant effect predictors from the curated list of Livesey and Marsh^17^ and retrieved the full text of their primary publications (94 available). Each article was processed with LLM-assisted structured extraction: Claude Opus 4.8 returned, in a fixed JSON schema, the evaluation datasets and metrics, prediction target, training paradigm, information used for training and inference, and whether state-of-the-art performance was claimed. Every extracted item required a supporting verbatim quote, and “insufficient information” was an accepted answer. Dataset and metric names were mapped to canonical resources using the source identified by the model when recognized and deterministic, hand-written rules otherwise. Datasets that matched no named resource or a resource used by only one paper were labeled custom. Corpus construction, the prompt and normalization rules are described in Supplementary Note 1.

### Variant effect predictors and score harmonization

We evaluated 18 recent or widely cited variant effect predictors: AlphaMissense^9^, CADD^47^, CPT^48^, ESM-1b^49,50^, ESM-1v^51^, EVE^8^, gMVP^52^, GPN-MSA^53^, M-CAP^54^, MisFit-D, MisFit-S^10^, MPC^40^, PrimateAI-3D^39^, phyloP^55,56^, PolyPhen-2^6^, popEVE^23^, REVEL^7^ and SIFT^5,57^; seven additional predictors are compared in Supplementary Note 3.9.

We classified methods as incorporating genome-wide population constraint when their training signal or inputs compared population depletion or allele frequency across genes: AlphaMissense, PrimateAI-3D, popEVE, MisFit-S, MPC and gMVP. MisFit-D, which models allele counts only within genes, and methods using population variants only as benign examples against clinical positives (M-CAP, REVEL and PolyPhen-2) were not classified as such.

Scores were harmonized to GRCh38 and combined into a common table of possible missense variants, comprising 79,862,787 variant–gene pairs (78,447,895 unique variants across 20,364 genes). Scores were mapped using genomic coordinates, transcript or protein identifiers and oriented so that higher values indicated greater predicted deleteriousness. M-CAP does not score variants with allele frequency above 1%; these variants were assigned its most benign score. Transcript and isoform choice, UniProt–Ensembl mapping, liftover, missing values and tied scores are described in Supplementary Note 2. Supplementary Table 2 gives the source, mapping key, score orientation and coverage of each method.

### Benchmark datasets

We used nine human genetic datasets: the label-free gnomAD benchmark and eight other datasets, with ClinVar evaluated in original and balanced forms. The other datasets comprised *de novo* variants from developmental disorders^58^ (DDD), congenital heart disease^59^ (CHD) and autism^60^ (ASD); case–control exome data from SCHEMA^61^ (schizophrenia), Epi25^62^ (epilepsy) and the Autism Sequencing Consortium^63^ (ASC); ClinVar^11^ pathogenic/likely pathogenic versus benign/likely benign variants; and fine-mapped GWAS variants^64^. Each dataset defines positive and negative variants. Dataset construction, variant counts and possible overlap with population resources used to train predictors are detailed in Supplementary Table 3 and Supplementary Note 3.

ClinVar used the September 23, 2026 release, retaining variants with at least one review star and adding missense variants with allele frequency above 0.1% in gnomAD v4.1^29^ as benign (64,439 cases and 397,032 controls). Balanced ClinVar was constructed by retaining genes with both pathogenic and benign variants and randomly downsampling the more frequent class within each gene to equalize the two classes^9,15,38^ (3,674 genes; 35,705 variants per class). Its top 5% was defined within each gene, preventing gene-level differences in scores from contributing to performance. Rankings were robust to the downsampling seed (median Spearman ρ = 0.988 across 21 seeds; Supplementary Note 4.3).

### ClinVar gene-level ascertainment

For each gene, we counted PubMed articles linked to it in NCBI gene2pubmed^65^ (September 2026), excluding articles linked to more than ten human genes. To quantify the association of publication count with the number of case variants per gene at equal constraint, we fitted, for each dataset, a negative binomial regression of each gene’s number of case variants on log_10_(1+ publication count) and the percentile rank of LOEUF (18,236 genes with LOEUF), and report the rate ratio for a tenfold increase in publication count. Publication count and LOEUF were also evaluated as gene-level predictors, selecting genes in decreasing score order until 5% of possible missense variants were selected (Supplementary Note 4.4).

We further measured, across genes, the association of each method’s mean score with publication count while controlling for LOEUF, and with constraint (negative LOEUF, so that higher values mean stronger constraint) while controlling for publication count. Across methods, these associations were related to the change in enrichment between original ClinVar and within-gene balanced ClinVar using partial Pearson correlations, with the change in enrichment on a log scale. Confidence intervals, permutation tests and the bootstrap test of changes in method order are described in Supplementary Note 4.4.

### Performance metrics and merging schemes

For each dataset, we calculated AUROC, AUPRC, partial AUROC at a false-positive rate of 0.05, and enrichment at the top 10%, 5% and 1% of scores. Enrichment was the positive likelihood ratio, LR+ = (TP/n_pos_)/(FP/n_neg_). Unless stated otherwise, enrichment at the top 5% was the primary metric. Score percentiles were calculated genome-wide over all variants scored by each method, and variants tied at the cutoff were included. For fine-mapped GWAS, whose variants must be sufficiently frequent for association testing and are therefore depleted from the genome-wide extremes of VEP scores, percentiles were calculated within the evaluation dataset.

Because methods differ in coverage, we evaluated three merging schemes: outer, using all variants scored by each method; inner, restricting all methods to variants scored by every method; and head-to-head, comparing each pair on their shared variants, with scores converted to percentile ranks within them. The effect of coverage restriction on rankings is described in Supplementary Note 3.6.

Head-to-head differences were tested using one-sided Fisher’s exact tests for enrichment, paired DeLong tests for AUROC^66^, and paired bootstrap tests for AUPRC and partial AUROC. Methods were ranked by significant pairwise wins (P < 0.05; Copeland ranking), with ties broken by the mean P value of their wins. Confidence intervals, testing procedures and the comparison of how sharply each statistic separates methods on DDD (Extended Data Fig. 3e) are described in Supplementary Notes 3.7, 3.8 and 3.11.

For DDD, we additionally compared the rate of selected *de novo* variants per individual in cases and controls and evaluated performance without controls using observed versus expected *de novo* mutation counts. These analyses and their uncertainty estimates are described in Supplementary Note 3.8.

To assess ranking stability across datasets, we generated 1,000 paired Poisson bootstrap replicates, recalculated top-5% enrichment and averaged each method’s rank across the eight datasets, using original ClinVar; within-gene balanced ClinVar gave nearly the same ranking (Supplementary Note 4.4.2). We report the median mean rank and its 95% percentile interval (Supplementary Note 3.5).

To test whether methods incorporating genome-wide population constraint performed better independently of method recency, we regressed method rank on genome-wide population constraint and publication year. We excluded phyloP, a conservation statistic whose scores date from the 241-mammal Zoonomia alignment (2023) rather than from the method (2010), and MisFit-D, the only method that learns from population allele counts only within genes. P values were obtained by 100,000 Freedman–Lane permutations (Supplementary Note 3.5).

### Multiverse analysis

We evaluated all 144 combinations of eight datasets, six performance metrics and three merging schemes (8 × 6 × 3), all of which yielded rankings of all 18 methods. For each method, we recorded its best, median and worst rank across these combinations (Fig. 1c; Supplementary Note 3.4).

To quantify the contribution of each analytical choice, we compared rankings from combinations differing in only dataset, metric or merging scheme, using 1 − Kendall’s τb^67^ as ranking disagreement. We also recorded how often the top-ranked method changed (Extended Data Fig. 1c). Principal coordinate analysis^68^ of the pairwise distances was used to visualize similarities among analytical combinations (Fig. 2e; Supplementary Note 3.4).

### Between-gene and within-gene decomposition

To separate gene-level from variant-level information, we decomposed each method into a between-gene score, defined as its mean score across all possible missense variants in a gene, and a within-gene score, defined as each variant’s percentile rank among variants in the same gene. Each component was evaluated with the same enrichment and cutoff procedure as the original scores: genome-wide, except for fine-mapped GWAS, where the top 5% of each score was taken over the variants of the dataset. Pearson correlations across the 18 methods between overall enrichment and each component (Fig. 3a,b and Extended Data Fig. 5a–c) were given 95% confidence intervals from 10,000 paired gene-level Poisson bootstrap replicates with the cutoffs held fixed; the two-sided P value of their difference is 2(k + 1)/(B + 1), where k is the number of the B replicates in which the difference has the opposite sign to the observed one. Correlations across methods are Pearson correlations, on a log scale for ratios of enrichments, except for comparisons of rankings (Spearman or Kendall) and feature tracking (Spearman).

We also partitioned variants in each method’s genome-wide top 5% into four mutually exclusive categories: between-gene only, within-gene only, both, or interaction. Between-gene only variants belonged to genes in the top 5% by mean score but were not themselves in the within-gene top 5%; within-gene only variants satisfied the reverse; both satisfied both criteria; and interaction variants satisfied neither but were selected by the original score. For the between-gene criterion, the cutoff was taken over variants using their gene-mean scores, so that about 5% of variants, rather than of genes, were selected. These categories partition the true- and false-positive rates of the original prediction (Fig. 3c and Extended Data Fig. 5d–f). Agreement of between-gene-only shares between DDD and ClinVar was measured across methods by the two-way intraclass correlation for absolute agreement.

### Deep mutational scans

We used the ProteinGym^16^ substitution assays of human proteins that map to genomic missense variants (96 assays, 81 genes, 91,258 variants). Performance was the absolute Spearman correlation between score and measured fitness within each assay, averaged across assays. Across methods, it was compared with the Spearman correlation between score and case status on DDD and ClinVar, computed over all variants or within each gene and averaged across genes (Extended Data Fig. 6). To test predictor–benchmark alignment, each method’s ratio of between-gene to within-gene enrichment on ClinVar was related to its difference in rank between DDD and ProteinGym by Spearman correlation across the 18 methods; permutation P values and bootstrap confidence intervals are given in Supplementary Note 5.

### gnomAD depletion benchmark

The 730,947 gnomAD v4 exomes^29^ were divided into two disjoint cohorts: an old cohort of individuals previously included in gnomAD v2 or UK Biobank (500,200 individuals) and a new cohort containing all remaining individuals (230,747). New-cohort allele counts were estimated by subtracting appropriately scaled gnomAD v2 counts from the non-UK Biobank subset of gnomAD v4; old-cohort counts were obtained by subtraction from gnomAD v4. The exact formulas and validation of this reconstruction are described in Supplementary Note 6.4.

For each possible missense variant, we obtained observed (O) and expected (E) rare-variation counts in the new cohort. Variants were considered observed if they passed quality filtering, had a new-cohort allele count greater than zero and allele frequency ≤0.001. Expected counts were calculated using the gnomAD mutation-rate model^69^, stratified by trinucleotide context, substitution type and methylation, with a saturating exponential relationship between mutation rate and the proportion of sites observed and a coverage correction, both refitted using synonymous variants from the new cohort, and multiplied by the gnomAD regional mutation rate. Coverage filtering and model fitting are detailed in Supplementary Note 6.6.

For a set of variants T, depletion was defined as

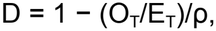

where O_T_ and E_T_ are its summed observed and expected counts and ρ is the background O/E ratio across all evaluated missense variants. Thus, D = 0 corresponds to the missense background and D = 1 to complete depletion. Analyses were restricted to the 47.3 million variant–gene pairs scored by all 18 methods and with positive expected counts.

We evaluated depletion among each method’s top 5% of variants both genome-wide and within genes. Ties at the cutoff received fractional weights so that exactly 5% of variants were selected. Genome-wide depletion was additionally partitioned into the four between-gene/within-gene categories defined above. Confidence intervals and pairwise comparisons used the delta method with standard errors clustered by gene; these and the tests comparing within-gene and genome-wide depletion are described in Supplementary Note 6.6.

For comparison with the eight datasets, we represented gnomAD as a binary benchmark in which variants unobserved in the new cohort were positives and observed variants were negatives. This analysis was performed on chromosome 20 for computational tractability; rankings closely matched genome-wide results (Spearman ρ = 0.995 for enrichment; Supplementary Note 6.6).

### Residue features

We annotated variants with 44 structural, amino-acid and site features (Supplementary Table 7), including relative solvent accessibility, FoldX ΔΔG, AlphaFold pLDDT, secondary structure, transmembrane context, hydropathy and molar mass, and separately with phyloP conservation^55,56,70–75^.

For each method, feature and gene, we calculated the Spearman correlation between method score and feature across variants. Feature tracking was defined as the absolute mean of these correlations across genes (Supplementary Table 8). To evaluate a feature itself as a predictor, each of the 44 features was oriented by the sign of its mean correlation with method scores and evaluated exactly as method scores (Fig. 4c,d and Extended Data Fig. 9).

To partition within-gene depletion among biological features, we applied a Shapley decomposition^76^ to seven residue features and phyloP (Fig. 4e). For each feature coalition, a gradient-boosted Poisson model of O/E estimated the depletion expected from those features, with the remainder attributed to the method. Models were trained and evaluated on separate sets of four million variants. The structural, amino-acid or conservation fraction of a method is the sum of the Shapley values of the features of that group divided by the sum over the eight features, and the share of Δhydropathy among structural and amino-acid features is its Shapley value divided by the sum over those seven features; each was related to within-gene depletion (Fig. 4f) by Pearson correlation across the 17 methods other than phyloP, which is itself the conservation feature.

### CHIVES

CHIVES is a gradient-boosted Poisson model^77^ (scikit-learn HistGradientBoostingRegressor) trained to predict the observed-to-expected ratio (O/E) of rare variants in the old gnomAD cohort. It combines seven residue-level features with scores from the 18 variant effect predictors, using expected counts as training weights. The CHIVES score is the predicted O/E, lower scores indicating greater depletion and therefore greater predicted deleteriousness; it was negated in all analyses so that, as for the other predictors, the top-ranked variants are the most deleterious. No clinical labels were used directly in training.

For comparison, we trained models using the seven residue features alone or together with gene-level loss-of-function constraint^2^ (gnomAD v2.1.1 LOEUF). All models were evaluated on the new gnomAD cohort, which contains no individuals from the training cohort, and on the *de novo*, case–control and balanced ClinVar datasets.

To identify complementary sources of information, we clustered the 18 predictors, CHIVES and seven residue features by absolute score correlation and refitted CHIVES after removing each input group, each individual predictor or residue feature, all residue features, or the four methods trained on clinical variants (gMVP, MPC, REVEL and M-CAP, trained on ClinVar or

HGMD labels; PolyPhen-2, trained on UniProt disease mutations, and AlphaMissense, only tuned on ClinVar, were kept). Each refit was compared with the complete model on the same variants. The choice of the input groups, their stability, bootstrap procedures, significance tests and model hyperparameters are described in Supplementary Note 8.

### Code and data availability

GeneticsGym, the command-line tool (ggym) that reproduces every analysis of this study and benchmarks new predictors, is available at https://github.com/jeremyguez/genetics-gym. The scripts that produce each figure, with their input tables, are in the Paper folder of the same repository, one folder per figure. The harmonized scores, benchmark datasets, gnomAD observed counts, mutation rates and residue features are distributed as a versioned data bundle on Zenodo (https://doi.org/10.5281/zenodo.25025010, CC BY 4.0). CADD, M-CAP, PrimateAI-3D, REVEL and FoldX ΔΔG values are left out of this bundle because their licenses do not allow redistribution; they can be obtained from their original sources (Supplementary Table 2); the terms of use of every predictor, dataset and feature of this study are listed in Supplementary Table 12. The scores of a CHIVES model trained without these five inputs, which performs similarly to the model analyzed here, are distributed with the bundle (Supplementary Note 8.9). The post-translational modification sites of PhosphoSitePlus are also left out of the bundle because their license does not allow redistribution (Supplementary Table 12). The expected counts are not included in the bundle; they will be released in a forthcoming version of gnomAD.

AI assistants were used to write code and to help draft the manuscript; all text was reviewed and edited by the authors, who take full responsibility for its content.

## Extended Data

**Extended Data Fig. 1.**
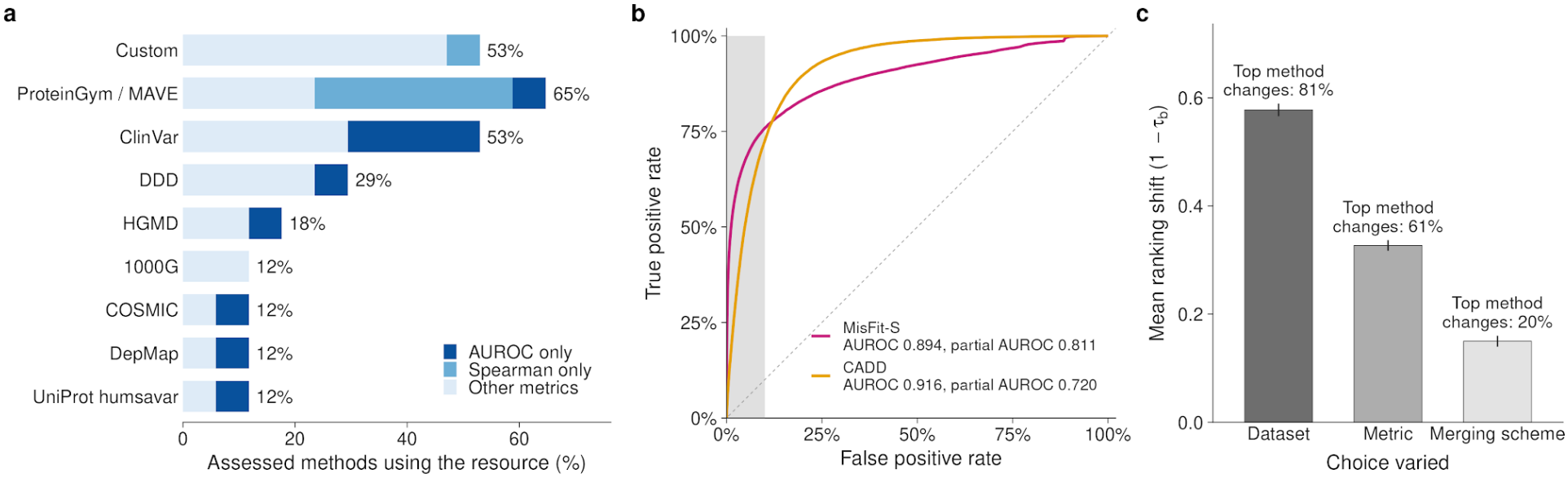
Survey detail, limits of AUROC and multiverse sensitivity. **a**, Benchmark dataset and metric usage restricted to the 18 predictors evaluated in this study, showing a similar pattern to that observed across all 94 predictors (Fig. 1a). **b**, ROC curves of MisFit-S and CADD on ClinVar (385,771 variants scored by both). In the gray region (false-positive rate ≤ 10%), the regime most relevant to variant prioritization, MisFit-S has the higher true-positive rate (partial AUROC 0.811 versus 0.720), yet CADD has the higher AUROC (0.916 versus 0.894). **c**, Sensitivity of the method ranking to each multiverse axis: mean ranking shift (1 − Kendall τ_b_) between combinations that differ on a single axis — dataset, performance metric or merging scheme — with the rate at which the top-ranked method changes. The choice of dataset dominates, the metric changes the top-ranked method in more than half of the comparisons, and the merging scheme matters least.

**Extended Data Fig. 2.**
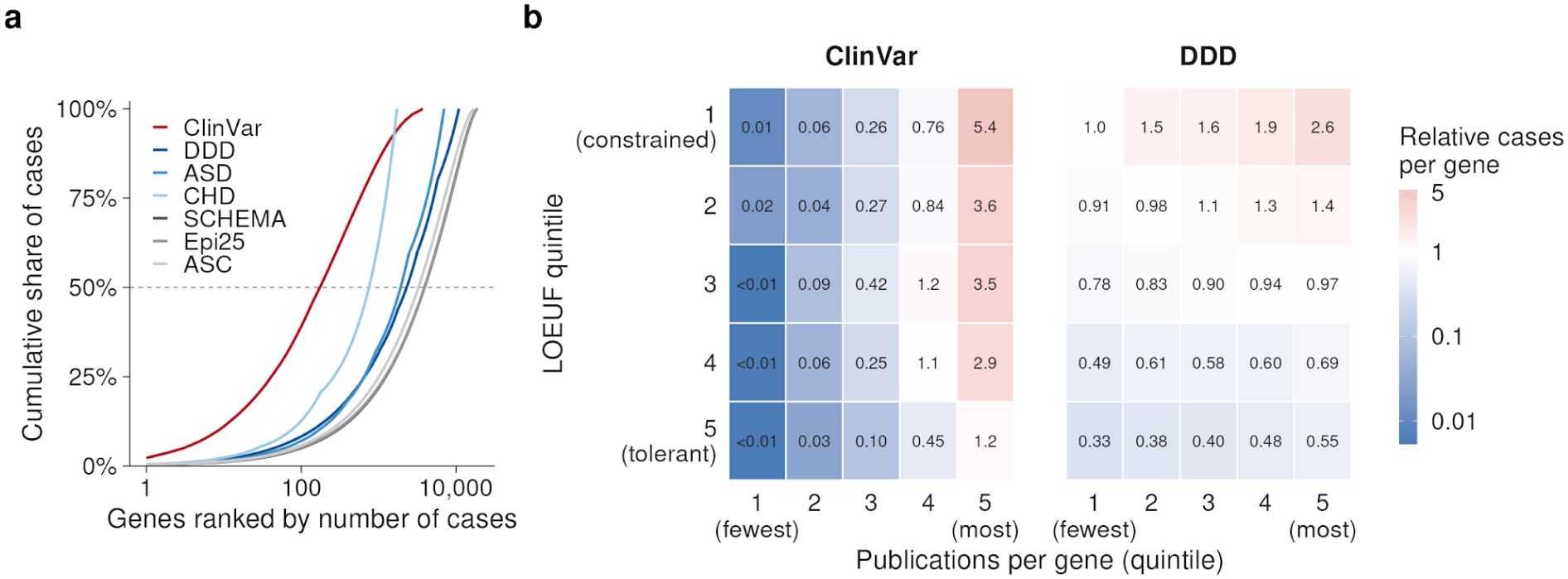
Gene-level ascertainment of ClinVar. **a,** Cumulative share of case variants across genes ranked by their number of cases, for ClinVar and the other datasets; half of the ClinVar pathogenic variants lie in 175 genes, compared with 2,306 for DDD. **b,** Mean number of case variants per gene, relative to the dataset mean, by quintile of gene constraint (LOEUF; 1 = most constrained) and of publication count (1 = fewest; PubMed articles linked to at most ten genes), for ClinVar and DDD. Partial Spearman correlation across genes between case-variant count and publication count, controlling for LOEUF: 0.32 for ClinVar and 0.08 for DDD (18,236 genes; both P < 10^−24^).

**Extended Data Fig. 3.**
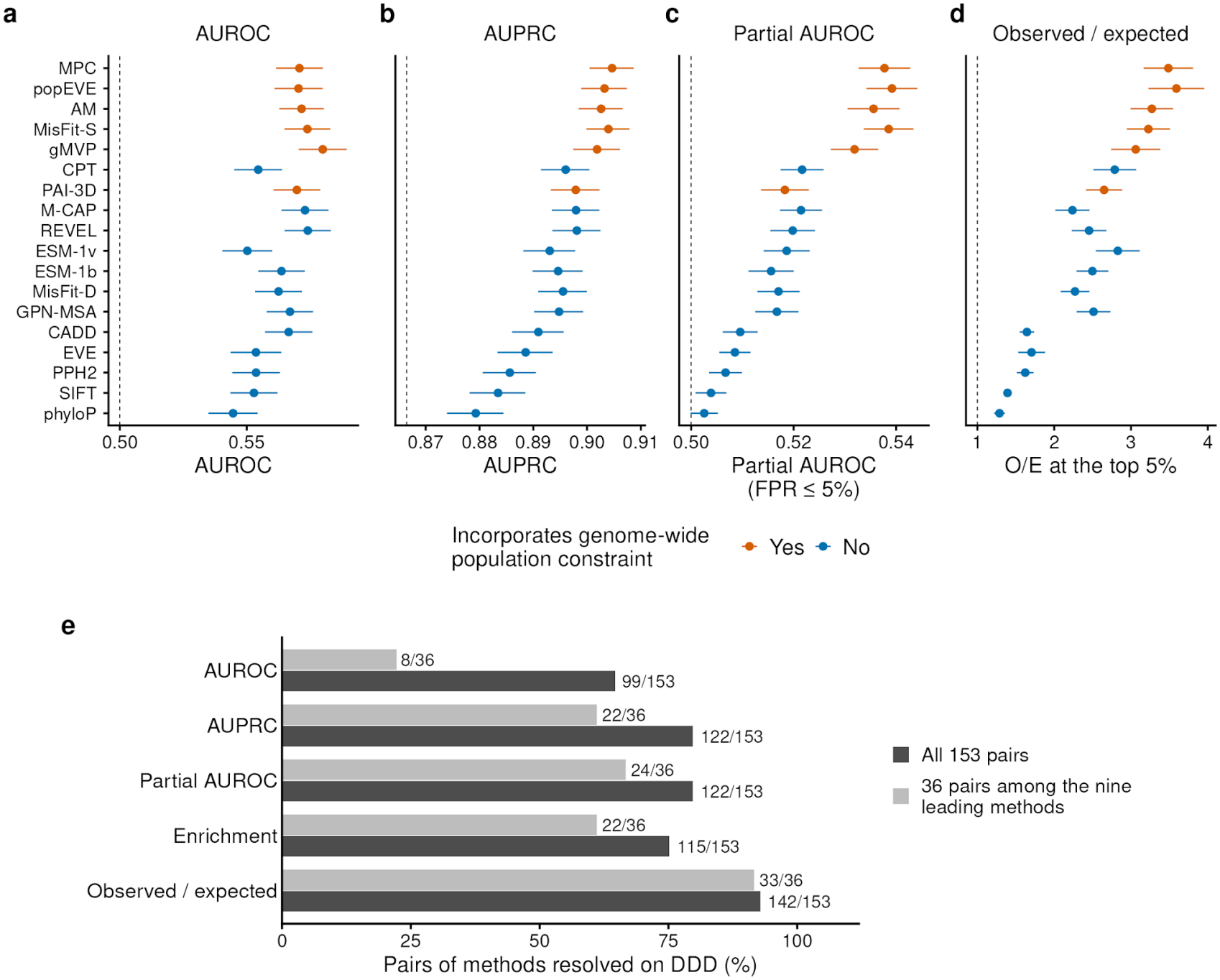
Choice of performance statistic on DDD. **a–d**, Performance of the 18 methods on DDD by AUROC (a; baseline 0.5), AUPRC (b; baseline, fraction of case variants), partial AUROC at a false-positive rate of 0.05 (c; McClish-standardized, baseline 0.5) and ratio of observed to expected de novo mutations among the top 5% of scores (d; expectation from gnomAD v4.1.1 mutation rates, multiplied by the gnomAD regional mutation rate and scaled to the cohort on synonymous de novo mutations; baseline 1, no excess), with 95% confidence intervals (DeLong for AUROC, analytic for AUPRC and partial AUROC, Poisson clustered on genes for observed/expected). Methods are in the order of their DDD enrichment (Fig. 2a) and colored by whether they incorporate genome-wide population constraint. **e**, Pairs of methods with a significant difference for each statistic on DDD, over all 153 pairs and over the 36 pairs among the nine methods leading on enrichment (paired bootstrap of genes, 1,000 replicates, one-sided P < 0.05; Methods).

**Extended Data Fig. 4.**
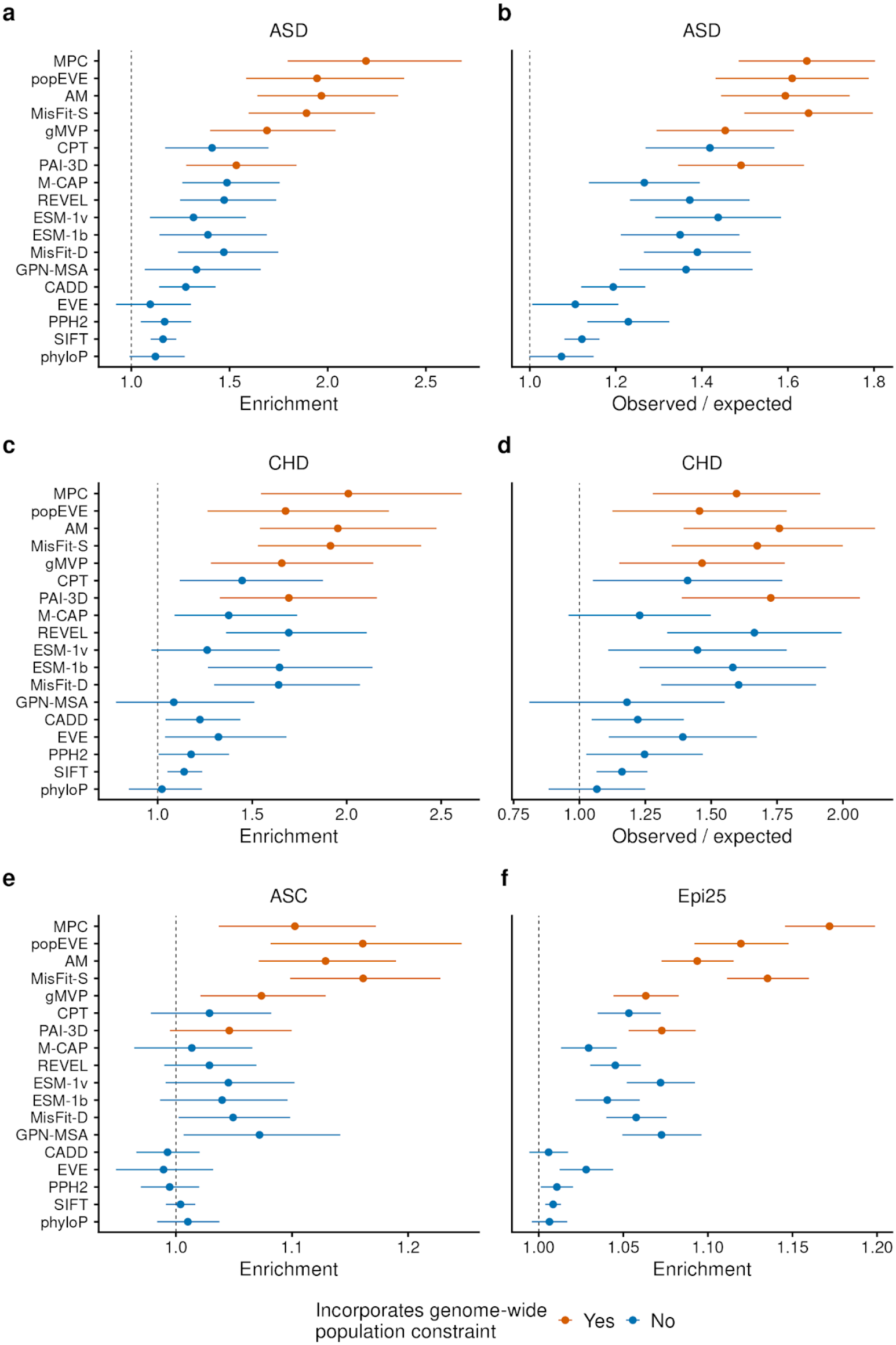
Performance of the 18 methods on the other datasets. Top 5% of scores, outer merge, 95% confidence intervals; methods in the order of their DDD enrichment (Fig. 2a) and colored by whether they incorporate genome-wide population constraint. **a,c**, Enrichment on the de novo cohorts ASD (a) and CHD (c), as in Fig. 2a. **b,d**, Ratio of observed to expected de novo mutations among the top 5% of scores on ASD (b) and CHD (d), as in Extended Data Fig. 3d (expectation from gnomAD v4.1.1 mutation rates, multiplied by the gnomAD regional mutation rate and scaled to the cohort on synonymous de novo mutations; baseline 1, no excess). **e,f**, Enrichment on the rare-variant case–control cohorts ASC (e) and Epi25 (f).

**Extended Data Fig. 5.**
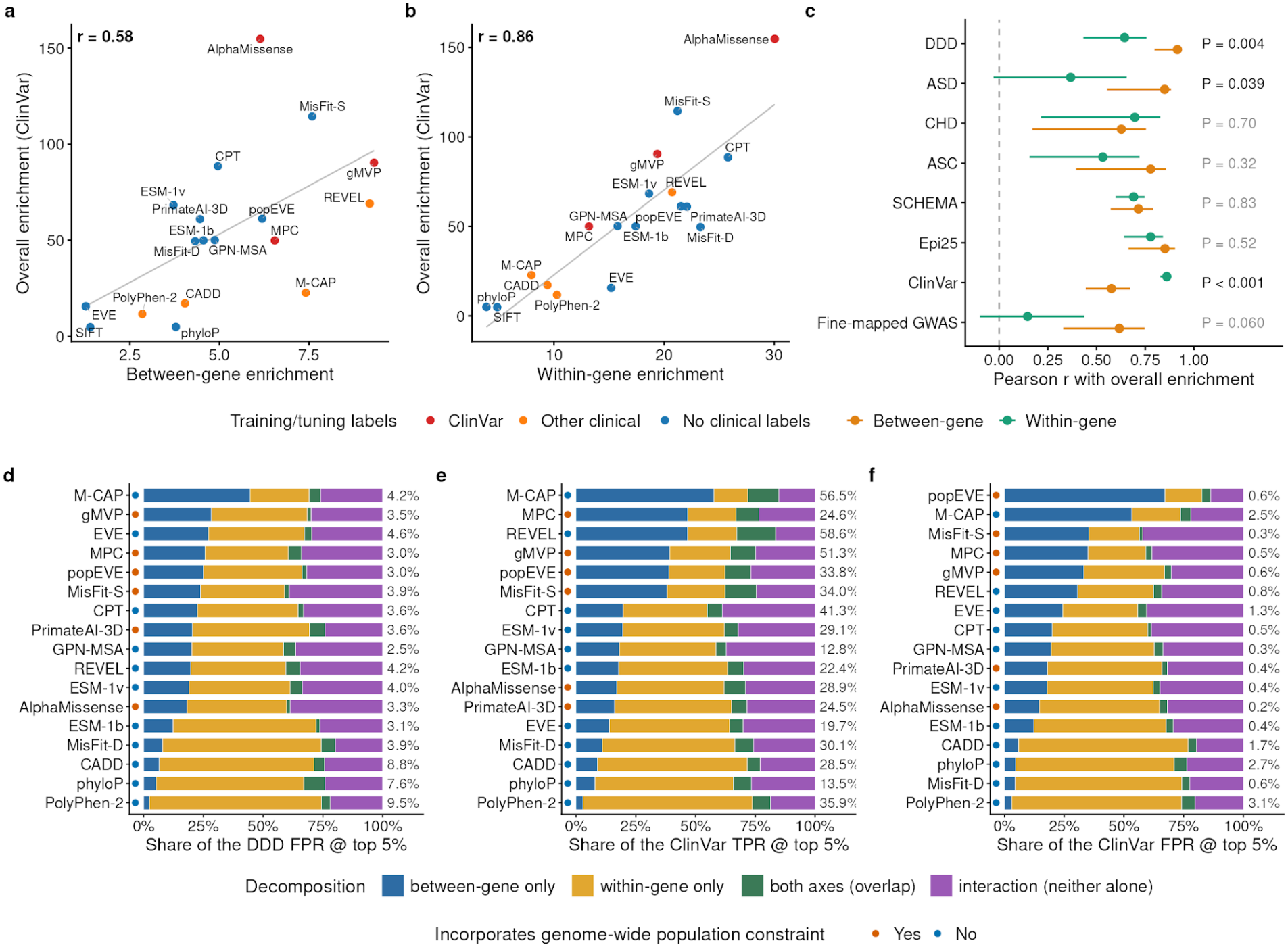
Between-gene and within-gene performance across human genetic benchmarks. **a,b**, ClinVar counterparts of Fig. 3a,b: overall enrichment at the top 5% of scores versus between-gene (a) and within-gene (b) enrichment, outer merge; Pearson r across methods annotated top-left; points colored by use of clinical labels as in Fig. 3a,b. **c**, Pearson correlation across the 18 predictors between overall enrichment and between-gene (orange) or within-gene (green) enrichment on each of the eight datasets, with 95% confidence intervals from 10,000 paired gene-level Poisson bootstrap replicates; P, two-sided bootstrap P value for the difference between the two correlations (Methods). For fine-mapped GWAS, the top 5% of each score is taken over the variants of the dataset (Methods). **d–f**, Variants in the genome-wide top 5%, partitioned into between-gene only, within-gene only, both or neither alone, as shares of the false-positive rate over DDD negatives (d), of the true-positive rate over ClinVar positives (e) and of the false-positive rate over ClinVar negatives (f), the rate being printed at the end of each bar; in each panel, methods are ordered by decreasing between-gene-only share, with dots as in Fig. 3c. Methods = all evaluated methods except SIFT.

**Extended Data Fig. 6.**
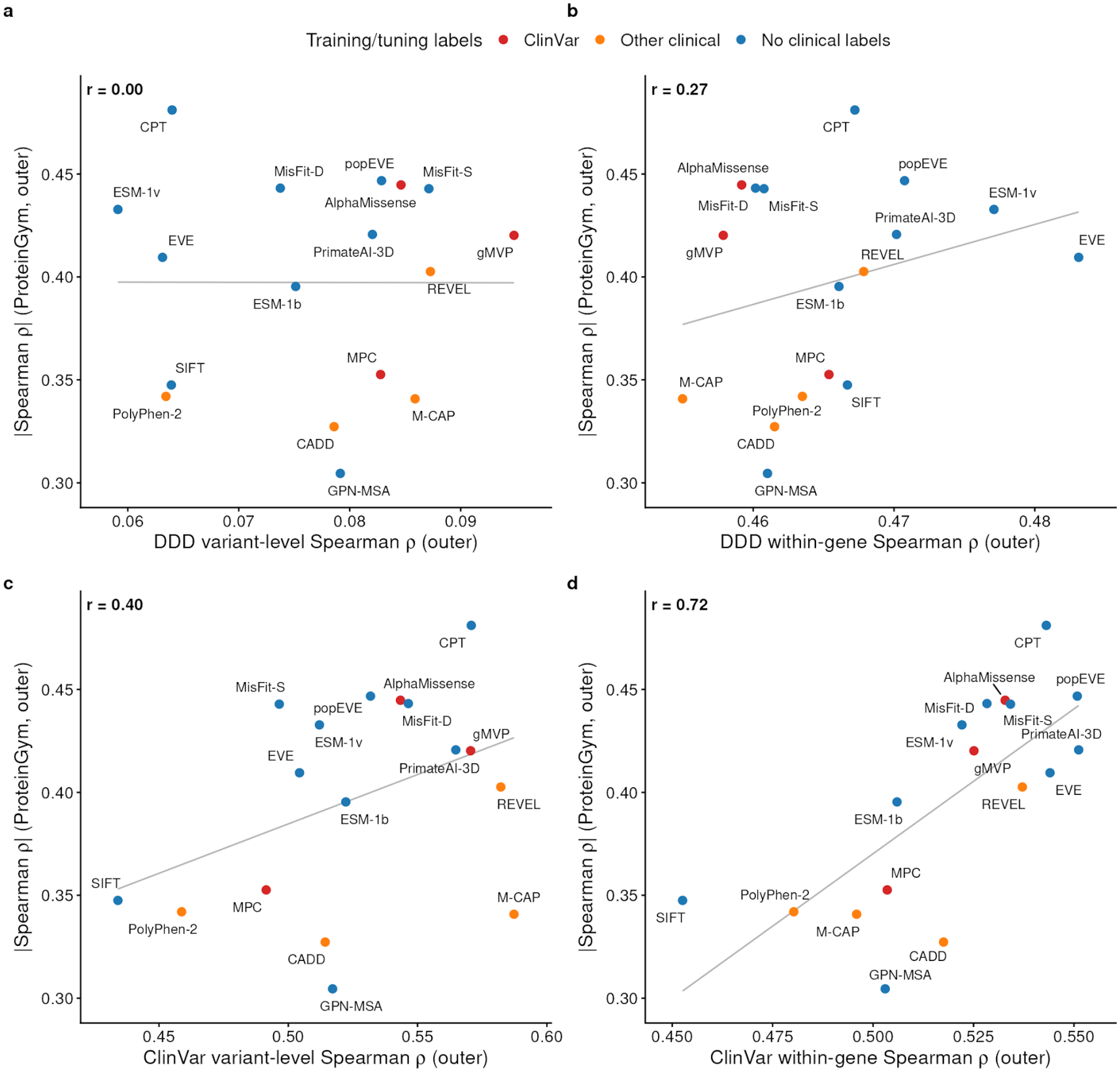
ProteinGym concordance with DDD and ClinVar. Cross-model relationship between each method’s ProteinGym deep-mutational-scanning performance (|Spearman ρ|, outer merge) and its Spearman ρ on DDD or ClinVar (outer merge): **a**, variant-level DDD ρ; **b**, within-gene DDD ρ; **c**, variant-level ClinVar ρ; **d**, within-gene ClinVar ρ. Pearson correlation (r) across models is annotated top-left of each panel; points are colored by use of clinical labels as in Fig. 3a,b. phyloP is excluded because, as a nucleotide-level conservation score, it assigns the same value to every substitution at a nucleotide, whereas about 30% of the variance of deep mutational scans lies between substitutions at the same nucleotide (under 0.5% of DDD and ClinVar variants share a nucleotide with a variant of the other class).

**Extended Data Fig. 7.**
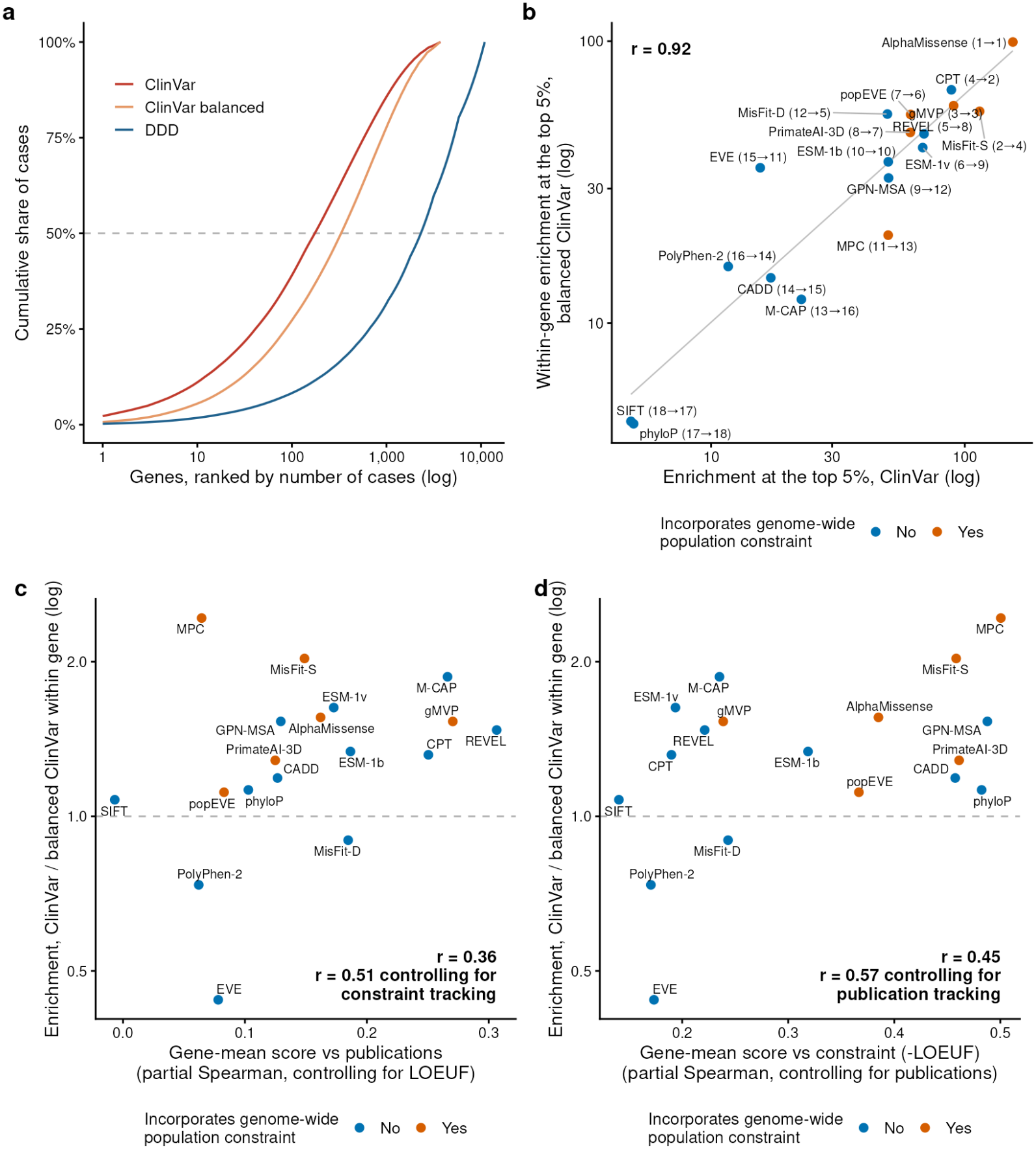
Reducing the impact of gene-level ascertainment on ClinVar evaluation. **a**, Cumulative share of pathogenic or case variants across genes ranked by their number of cases, for original ClinVar, balanced ClinVar and DDD; half of the pathogenic or case variants lie in 175, 331 and 2,306 genes, respectively. **b**, Enrichment at the top 5% of scores on original ClinVar (genome-wide, as in Fig. 2c) versus within-gene enrichment at the top 5% on balanced ClinVar, outer merge, for the 18 methods (log scales; grey line, least-squares fit on the log scale; Pearson r on the log scale annotated), colored by whether the method incorporates genome-wide population constraint; each method is labelled with its rank on ClinVar and on balanced ClinVar. **c,d**, For each method, partial Spearman correlation across genes between its gene-mean score and publication count, controlling for LOEUF (c), or constraint (−LOEUF), controlling for publication count (d) (x axis), versus its enrichment on original ClinVar divided by its within-gene enrichment on balanced ClinVar (y axis, log scale), colored by whether the method incorporates genome-wide population constraint. Pearson correlations across the 18 methods (y axis on a log scale) are given alone and controlling for the other association.

**Extended Data Fig. 8.**
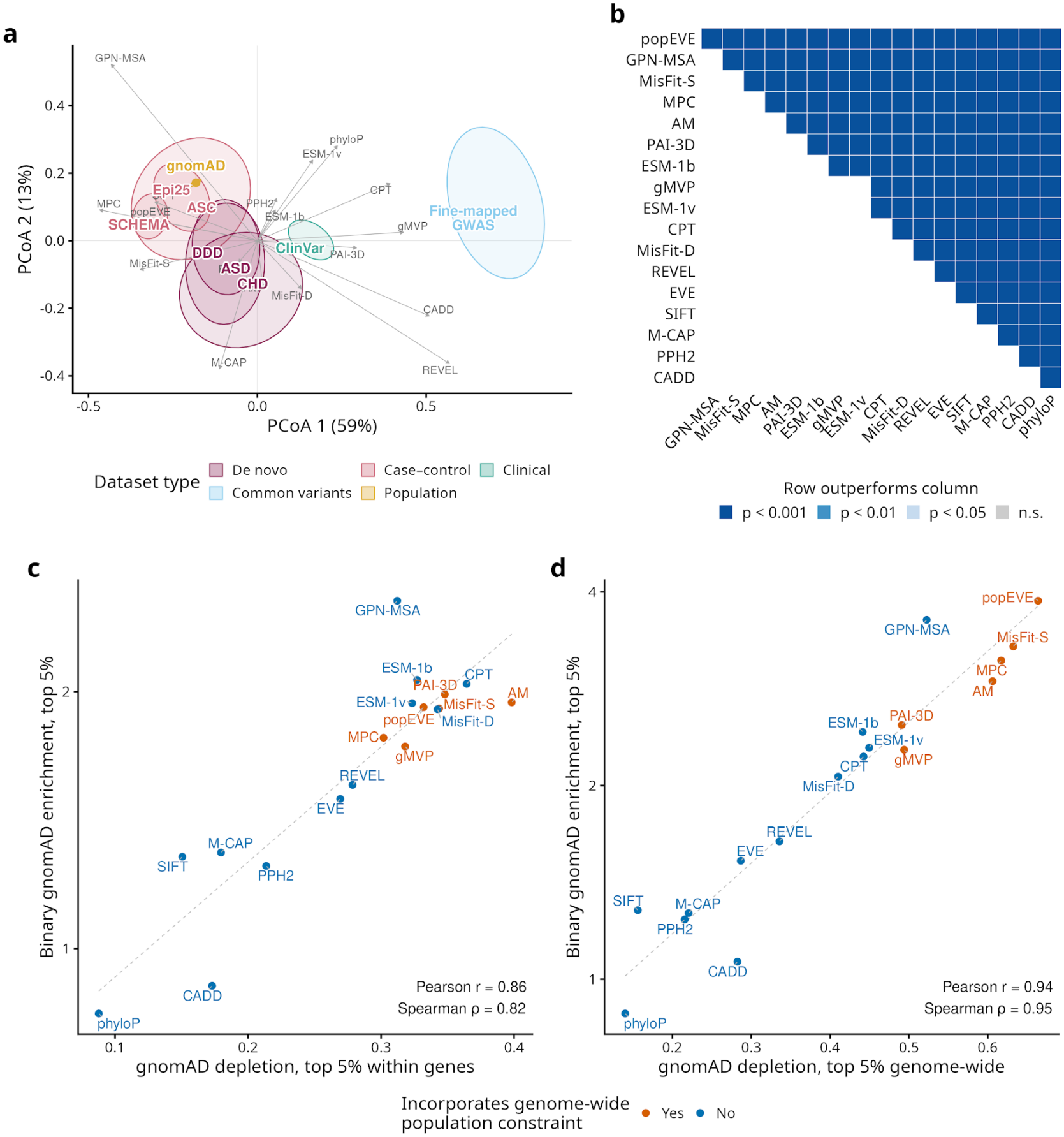
The gnomAD dataset alongside the eight datasets. **a**, Ordination (PCoA on 1 − τ_b_) of the multiverse combinations of all nine datasets, gnomAD included, colored by dataset, with method biplot arrows (as in Fig. 2e, which shows the eight other datasets only). gnomAD falls with the *de novo* cohorts on the strong-selection side of the first axis. **b**, Head-to-head win matrix on the binary gnomAD dataset over the whole genome (69.4 million possible missense variants; enrichment at the top 5%, paired one-sided test; methods ordered by Copeland rank, rank 1 top-left), as in Supplementary Fig. 5; 152 of the 153 method pairs differ at p < 0.05, the exception being gMVP and ESM-1v (white cell). **c, d**, Binary gnomAD enrichment (log scale) versus continuous gnomAD depletion for the 18 methods over the whole genome, both at the top 5% of scores taken within each gene (c) or genome-wide (d), colored by whether the method incorporates genome-wide population constraint; dashed line, linear fit on the log scale; Pearson r and Spearman ρ across methods. The binary gnomAD dataset is built on the new cohort (Methods).

**Extended Data Fig. 9.**
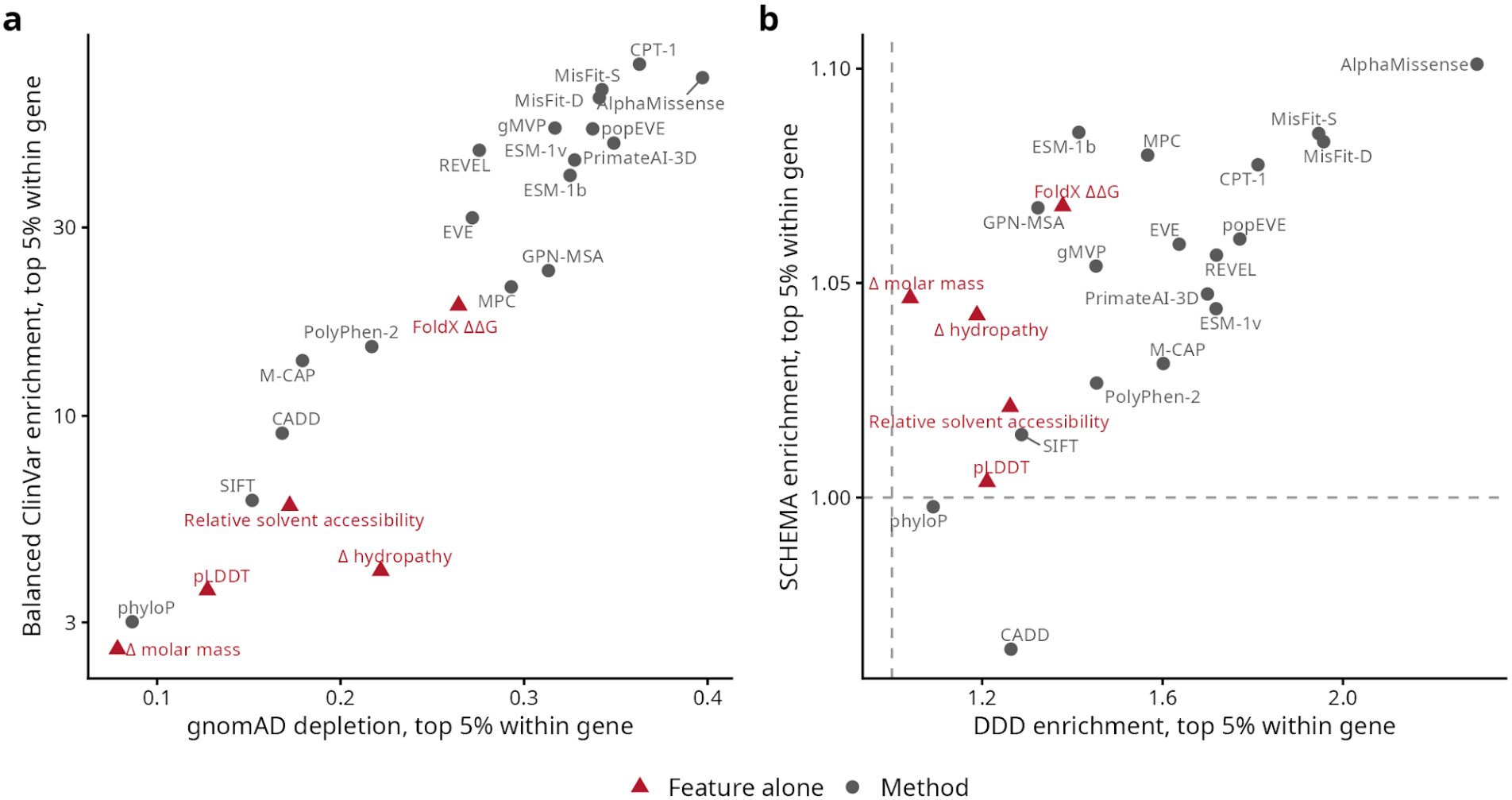
Features used alone as scores. **a**, Within-gene gnomAD depletion versus within-gene balanced ClinVar enrichment for the 18 methods (circles) and for five continuous features used alone as scores (triangles), each oriented so that higher values indicate more deleterious variants. **b**, Same for the enrichment of DDD and SCHEMA case variants among the top 5% of scores within each gene, on the variants scored by all 18 methods; dashed lines mark no enrichment.

**Extended Data Fig. 10.**
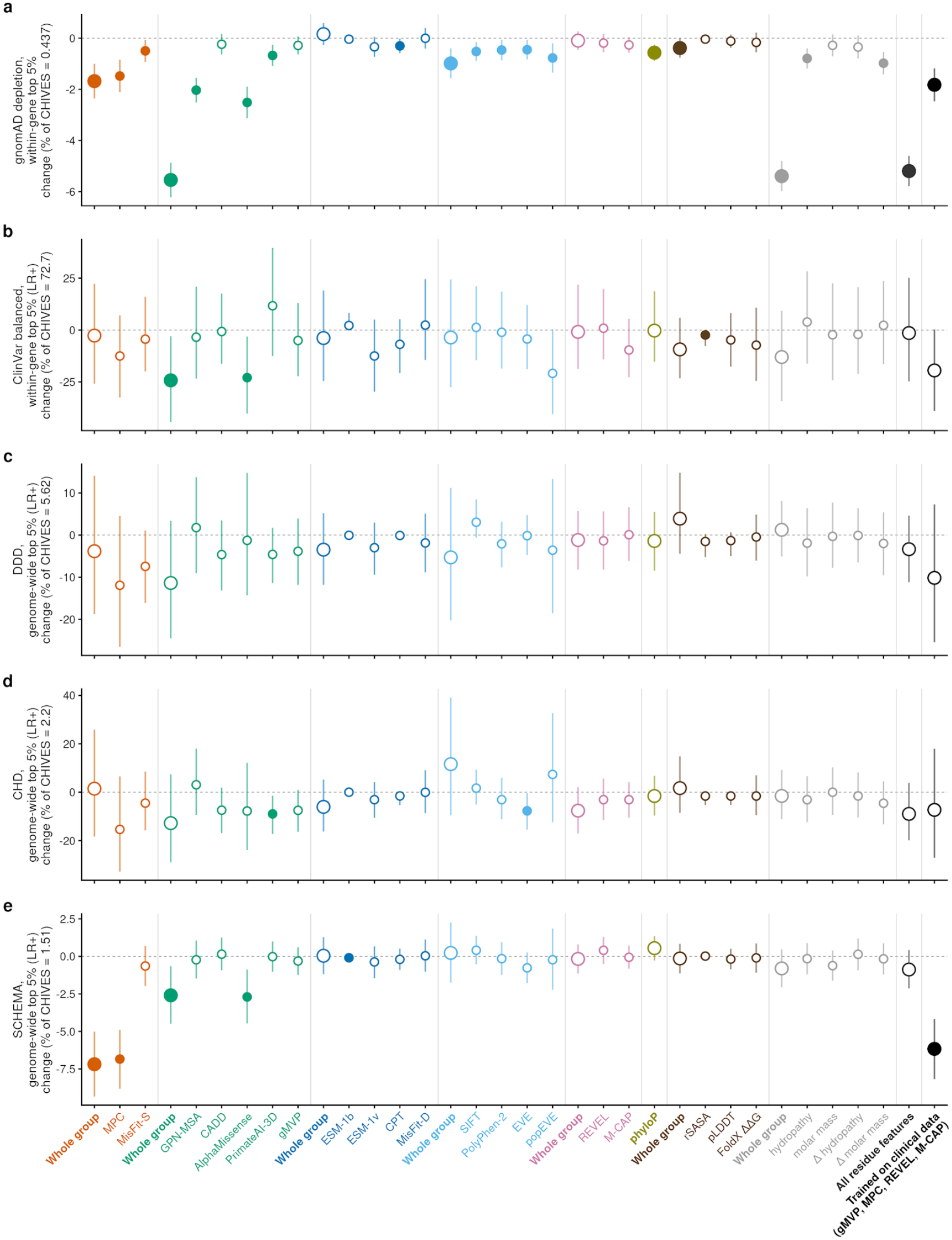
Redundancy of CHIVES inputs on the other benchmarks. As in Fig. 5e, change when CHIVES is refitted without each group of Fig. 5d (“Whole group”), without each of its members alone, without all residue features and without the four methods trained on clinical data (gMVP, MPC, REVEL, M-CAP), relative to the complete model, on gnomAD depletion within gene (a), balanced ClinVar within gene (b), DDD (c), CHD (d) and SCHEMA (e), top 5%. Filled points, two-sided P < 0.05 (a, delta method clustered on genes; b–e, paired bootstrap of genes, 10,000 replicates); bars, 95% confidence intervals. P values are not adjusted for multiple testing.

