## Supplemental Material for "Human genetic data evaluate, interpret and improve disease-relevant missense variant prediction"

### Supplementary Material — GeneticsGym



| | |
|---|---|
| **Supplementary Note 1 \| LLM-assisted survey of VEP benchmarking practice** | **4** |
| 1.1 Overview | 4 |
| 1.2 Literature selection and retrieval | 4 |
| 1.3 Structured literature extraction | 5 |
| 1.4 LLM extraction and data processing | 6 |
| 1.5 Dataset and metric normalization | 6 |
| 1.6 Summary of extracted data | 7 |
| 1.7 Limitations | 7 |
| **Supplementary Note 2 \| Bioinformatic harmonization of predictor scores** | **9** |
| 2.1 Overview | 9 |
| 2.2 How the scores were harmonized | 9 |
| 2.2.1 Transcript selection | 11 |
| 2.2.2 Protein-indexed predictors | 11 |
| 2.2.3 Genome builds | 12 |
| 2.3 Coverage and score conventions | 12 |
| 2.3.1 Coverage and the common analysis set | 12 |
| 2.3.2 Score conventions | 15 |
| 2.4 Choices that could change the results | 15 |
| 2.4.1 Transcript selection edge cases | 15 |
| 2.4.2 Alternative tables | 16 |
| 2.4.3 Source versions | 16 |
| **Supplementary Note 3 \| Benchmark datasets and results in detail** | **18** |
| 3.1 Overview | 18 |
| 3.2 Datasets | 18 |
| 3.3 Overlap of the case–control cohorts with population training data | 21 |
| 3.4 Multiverse analysis | 22 |
| 3.5 Every method on every dataset | 22 |
| 3.6 Inner versus outer merge | 24 |
| 3.7 Head-to-head comparisons and statistical power | 26 |
| 3.8 DDD rate ratio, separation of methods and performance without controls | 27 |
| 3.9 Seven additional predictors | 28 |
| 3.10 Other score thresholds | 31 |
| 3.11 Choice of performance metric | 34 |
| **Supplementary Note 4 \| ClinVar as a benchmark and as a calibration set** | **36** |
| 4.1 Overview | 36 |

| | |
|---|---|
| 4.2 Data and approach | 36 |
| 4.3 Composition of benchmark cases and controls | 37 |
| 4.4 Gene-level ascertainment of pathogenic variants | 38 |
| 4.5 Variant-level selection of benign variants | 39 |
| 4.6 Control selection shapes between- and within-gene performance | 40 |
| 4.7 Use of clinical labels by the predictors | 41 |
| 4.8 Curation drift and a potential third form of circularity | 42 |
| 4.9 Consequences for clinical calibration | 43 |
| 4.10 Implications for benchmarking | 44 |
| **Supplementary Note 5 \| Predictor abilities and dataset demands** | **47** |
| 5.1 Overview | 47 |
| 5.2 Approach | 47 |
| 5.3 Results | 47 |
| 5.4 Limitations | 48 |
| **Supplementary Note 6 \| gnomAD new: a sample-level split of gnomAD v4** | **50** |
| 6.1 Overview | 50 |
| 6.2 Definitions | 50 |
| 6.3 The site-level definition shifts the task | 51 |
| 6.4 Computation | 51 |
| 6.5 Comparison of the two definitions | 52 |
| 6.6 Expected counts, uncertainty and the binary benchmark | 53 |
| **Supplementary Note 7 \| Gene type shapes within-gene performance but not method ranking or feature utility** | **55** |
| 7.1 Overview | 55 |
| 7.2 Methods share the same axes of variation between genes | 55 |
| 7.3 Two main axes: structural contrast and surface chemistry | 56 |
| 7.4 The axes match gene families | 57 |
| 7.5 Gene type changes the difficulty, not the conclusions | 58 |
| 7.6 Methods | 61 |
| 7.7 Robustness | 62 |
| **Supplementary Note 8 \| CHIVES** | **64** |
| 8.1 Overview | 64 |
| 8.2 Training target | 64 |
| 8.3 Inputs | 65 |
| 8.4 Model | 65 |
| 8.5 Performance | 66 |
| 8.6 Other score thresholds and metrics | 68 |
| 8.7 Contribution of individual predictors | 72 |
| 8.8 Calibration of CHIVES for clinical variant classification | 73 |
| 8.9 Limitations and potential sources of bias | 76 |
| **References** | **77** |

### Supplementary Note 1 | LLM-assisted survey of VEP benchmarking practice


Jeremy Guez, Dinan H Elsyad, Trisha Karani, Hilary K Finucane, Konrad J Karczewski


#### 1.1 Overview

To place our benchmarks in the context of current practice, we surveyed how published VEPs have been evaluated: which datasets and metrics their papers report, and whether they claim state-of-the-art performance (Fig. 1a,b and Extended Data Fig. 1a). Reading ~100 method papers by hand and recording every evaluation dataset, metric and claim in a consistent format is slow and error-prone, so we used an LLM to extract this information from the full text of each article into a fixed JSON schema, and then normalized the extracted names with deterministic, hand-written rules. This note describes the corpus, the extraction prompt and model, the post-processing, and the limitations of the extraction.

#### 1.2 Literature selection and retrieval

We selected 96 variant effect predictors from Table S2 of the curated compilation of Livesey and Marsh[1]: 49 clinical-trained, 39 population-free and 8 population-tuned methods, published between 1974 and 2025 (median 2020). We identified each predictor's primary publication from the cited references and retrieved its PubMed identifier (PMID), or its preprint URL when no PMID existed.

We obtained the full text of these publications in three ways:

- **PMC Open Access articles:** JATS XML retrieved through the NCBI E-utilities API[2] and converted to plain text.
- **Other PMC-hosted articles:** full text extracted from the PMC HTML when the article was unavailable through the Open Access download service.
- **PDF publications:** journal articles, preprints and conference papers downloaded as PDFs and converted to text with pdftotext.

We verified the mappings between PMIDs and PubMed Central identifiers (PMCIDs) to ensure that the retrieved text corresponded to the correct publication; files that contained an article citing the target paper rather than the paper itself were replaced with the correct text.

The final survey included 94 of the 96 publications. BLOSUM62[3] and Grantham[4] were excluded because they are substitution matrices without a method paper describing an evaluation.

#### 1.3 Structured literature extraction

We used a single prompt (provided in Supplementary File 1) to extract the following information for each predictor:

- **Evaluation datasets:** name, source (e.g., ClinVar, gnomAD, HGMD, ProteinGym, MAVE/DMS, DDD), origin (community resource, author-constructed, or gene- or protein-specific), dataset characteristics and reported performance metrics.
- **Prediction target:** the property being predicted, such as clinical pathogenicity, functional fitness, conservation, protein stability or protein language modeling.
- **Training paradigm:** supervised, unsupervised, self-supervised, semi-supervised or hybrid learning, or not applicable.
- **Information used:** types of information used during training or inference (e.g., sequence, structure, conservation, population frequency or clinical labels) and their roles.
- **State-of-the-art claims:** whether the authors claimed to outperform existing methods.
- **Extraction confidence:** the model's confidence in its extraction (high, medium or low) and whether relevant information might be contained in supplementary materials.

To reduce unsupported extractions, the prompt instructed the LLM to rely only on the article text and to support each extracted item with a short, verbatim quotation. The model could also answer "insufficient information" when the text did not support a definitive answer.

The prompt also linked performance metrics to their corresponding datasets whenever possible. Results reported for distinct data subsets, such as rare variants, were recorded as separate dataset entries, and metrics that could not be linked to a specific dataset were recorded separately.

#### 1.4 LLM extraction and data processing

We developed the extraction prompt on a pilot set of 20 articles with Claude Haiku 4.5.

We then processed all 94 articles with Claude Opus 4.8 through Google Cloud Vertex AI (claude-opus-4-8@vertex). Each article was processed in a single model call that included its full text and allowed up to 8,000 output tokens. Because Opus 4.8 does not accept a temperature setting, the model's default sampling was used. The final extraction prompt is provided in Supplementary File 1.

All 94 articles returned valid JSON, which we organized into three tables: one with paper-level information, one with the dataset–metric combinations of each paper, and one with the information types used by each method and their roles (Supplementary Table 1). The list of the 94 publications, their extraction outputs and the scripts used to retrieve and process them are available in the genetics-gym-paper repository (Code and data availability, in the Methods of the main text).

The final run used approximately 2.29 million input tokens and 314,000 output tokens.

#### 1.5 Dataset and metric normalization

The LLM extracted dataset names as free text (e.g., "ClinVar 2019 test set" or "ClinVar pathogenic vs benign") and classified performance metrics into predefined categories, with an option to specify other metrics.

To count equivalent datasets and metrics consistently across papers, we standardized dataset names and metric categories. For datasets, we used the source identified by the LLM when it matched a recognized resource; otherwise, we applied hand-written matching rules, regular expressions on the dataset name (for example, any spelling of ClinVar), to identify the source. Metric categories were standardized with deterministic rules. No LLM was used at this step.

Datasets were labeled "custom" if they could not be matched to a recognized source or came from a recognized resource used by only one paper in the survey. This was the case for five resources: MGnify, OMIM, Pfam, PredictSNP and VariSNP. This label does not necessarily mean that the dataset was constructed by its authors, which the LLM recorded separately. Figure 1a summarizes benchmarking practices using these standardized source categories. Overall, 507 of the 775 extracted dataset–metric records (65%) were matched to a named resource, 416 through the source given by the LLM and 91 through the hand-written rules.

#### 1.6 Summary of extracted data

The final survey included 94 papers. The LLM reported high confidence in its extractions for 86 papers and medium confidence for the remaining 8. We identified a median of five evaluation datasets per paper (range 0–17).

The most common dataset sources were custom (70% of papers), ClinVar[5] (48%), MAVE/DMS[6] (31%), ProteinGym[7] (12%), HGMD[8] (10%), UniProt humsavar[9] (9%) and VariBench[10] (9%).

The most frequently reported performance metrics were AUROC (69% of papers), Spearman correlation (36%), accuracy (31%), sensitivity/specificity (24%), Matthews correlation coefficient (MCC; 21%) and AUPRC (16%).

Of the 91 papers for which a state-of-the-art claim could be determined, 72 (79.1%) claimed state-of-the-art performance. The primary prediction targets were clinical pathogenicity (49 methods), functional fitness (26), protein language modeling (9), conservation (8) and other objectives (2).

#### 1.7 Limitations

The extraction has three main limitations. First, the LLM did not have access to supplementary materials. It flagged 75 of the 94 papers (80%) as potentially containing relevant evaluation information in their supplements, so some datasets and performance metrics were probably missed.

Second, the final extraction was performed only once with a single model, so we could not assess variability across runs or models.

Third, the distinction between named and custom dataset sources depends on the hand-written normalization rules (Section 1.5), so the custom category does not coincide with author-constructed datasets, which the LLM recorded separately.

**Supplementary Table 1 | LLM-assisted survey of how 94 published VEPs were evaluated.** Provided as a separate spreadsheet with three tables: one row per paper (method, publication, class, prediction target, information used in training, evaluation datasets and metrics, and claim of state-of-the-art performance with its supporting quotation); one row per dataset–metric record (775 records), with the dataset and metric as extracted and after normalization (Section 1.5); and one row per type of information used by each method, with its role and a supporting quotation.

### Supplementary Note 2 | Bioinformatic harmonization of predictor scores


Trisha Karani, Greg Rohlicek, Jeremy Guez, Emily Nason, Sophie Parsa, Dinan H Elsyad, Bram L Gorissen, Hilary K Finucane, Konrad J Karczewski


#### 2.1 Overview

To compare the 18 VEPs of the main text, we placed their scores on a common GRCh38 table of 79,862,787 variant–gene rows, representing 78,447,895 distinct missense single-nucleotide variants in 20,364 Ensembl genes: the variants annotated as missense in at least one transcript of the gene by Ensembl Variant Effect Predictor[11] (Ensembl VEP) version 105, on the autosomes and chromosome X. Chromosome Y is not included, because the table derives from a table of all possible single-nucleotide variants with gnomAD mutation rates that does not cover it; chromosome Y also carries few protein-coding genes.

This note answers three questions: how the scores were harmonized (Section 2.2), how complete and consistent the resulting table is (Section 2.3), and which harmonization choices could change the results (Section 2.4). Section 2.5 describes the scores of seven additional predictors, which are compared in Supplementary Note 3.9. Supplementary Table 2 gives, for each predictor, the source used, the key used to map its scores, the orientation of the score and its coverage.

#### 2.2 How the scores were harmonized

Predictors attach their scores to different objects (Supplementary Table 2). Four give one score per genomic variant (CADD, GPN-MSA, phyloP and M-CAP); this score is copied to every gene row of the variant, and in the source tables phyloP and M-CAP have no conflicting values among about 78.4 million variants. Nine give one score per transcript (AlphaMissense, gMVP, MisFit-D, MisFit-S, MPC, PolyPhen-2, PrimateAI-3D, REVEL and SIFT), and five are indexed by protein (CPT, ESM-1b, popEVE, EVE and ESM-1v).

**Supplementary Table 2 | The 18 predictors.** Year: publication year of the score version evaluated (as in the Methods of the main text); the source file can be more recent. phyloP is left out of the analyses involving publication year, because the date of its scores reflects the alignment they were computed on rather than the method (Methods of the main text). Key: identifier used to map the scores onto the variant table (variant: genomic position and alleles; transcript: Ensembl transcript; protein: protein accession or sequence and amino-acid substitution). Reversed (✓): scores multiplied by −1 so that higher values mean more deleterious. Genome-wide constraint (✓): incorporates genome-wide population constraint (Methods of the main text; as in Fig. 2f). Clinical labels: curated disease mutations used to train the method, to tune it (model selection and calibration) or through an input score (Section 4.7); these define the colors of Fig. 3a,b and Extended Data Figs 5a,b and 6 of the main text. Missing: share of the 79,862,787 variant–gene rows without a score. Each source release was checked on randomly sampled scores (Section 2.4.3).

| Predictor | Year | Source used | Key | Reversed | Genome-wide constraint | Clinical labels | Missing |
| --- | --- | --- | --- | --- | --- | --- | --- |
| AlphaMissense | 2023 | Precomputed GRCh38 scores | Transcript | | ✓ | ClinVar (tuning) | 3.0% |
| CADD | 2024 | CADD v1.7 raw scores | Variant | | | PolyPhen-2 input | 0% |
| CPT | 2023 | CPT-1 scores (Zenodo 8140323) | Protein (UniProt) | | | | 14.1% |
| ESM-1b | 2023 | Precomputed scores matched by sequence | Protein (sequence) | ✓ | | | 8.7% |
| ESM-1v | 2021 | popEVE release, March 12, 2025 | Protein (RefSeq) | ✓ | | | 20.8% |
| EVE | 2021 | popEVE release, March 12, 2025 | Protein (RefSeq) | | | | 19.7% |
| gMVP | 2022 | gMVP release, February 28, 2021 | Transcript | | ✓ | ClinVar, HGMD, UniProt | 16.7% |
| GPN-MSA | 2025 | Precomputed scores | Variant | ✓ | | | <0.001% |
| M-CAP | 2016 | dbNSFP v4.0a | Variant | | | HGMD | 6.9% |
| MisFit-D | 2025 | MisFit v1.5 (Zenodo 15230898) | Transcript | | | | 10.6% |
| MisFit-S | 2025 | MisFit v1.5 (Zenodo 15230898) | Transcript | | ✓ | | 10.6% |
| MPC | 2024 | gnomAD v2.1.1 MPC, lifted over to GRCh38 | Transcript | | ✓ | ClinVar | 10.7% |
| phyloP | 2023 | Zoonomia[12] 241-mammal phyloP track (UCSC) | Variant | | | | 0.3% |

| | | | | | | | |
|---|---|---|---|---|---|---|---|
| PolyPhen-2 | 2010 | gnomAD Ensembl VEP 105 annotations | Transcript | | | UniProt | 0.1% |
| popEVE | 2023 | popEVE release, March 12, 2025 | Protein (RefSeq) | ✓ | ✓ | | 19.7% |
| PrimateAI-3D | 2023 | Precomputed scores (Illumina) | Transcript | | ✓ | | 11.3% |
| REVEL | 2016 | REVEL v1.3 scores with transcript identifiers | Transcript | | | HGMD | 6.5% |
| SIFT | 2009 | gnomAD Ensembl VEP 105 annotations (SIFT 5.2.2) | Transcript | ✓ | | | 1.8% |

##### 2.2.1 Transcript selection

A genomic variant can affect several transcripts, possibly of different genes, so transcript-level predictors need a rule that selects one score per variant. We used the following hierarchy: the highest score among the variant's MANE (Matched Annotation from NCBI and EMBL-EBI) Select[13] transcripts; otherwise the highest score among its Ensembl canonical transcripts; otherwise the highest score among all its remaining transcripts. The hierarchy matters: in a sample of AlphaMissense variants, the highest MANE Select score differed from the unrestricted maximum in 63% of cases. It is applied across all the transcripts of a variant, whatever their gene, and the selected score is assigned to every gene row of the variant (the consequences of this choice are discussed in Section 2.4). Protein-indexed scores are first mapped to transcripts (Section 2.2.2) and then follow the same hierarchy.

##### 2.2.2 Protein-indexed predictors

CPT[14] scores the canonical UniProt[9] sequence. We matched its scores on the base UniProt accession, the amino-acid position and the reference and alternate residues, using the November 2025 Ensembl-to-UniProt table, so that a canonical-sequence score is assigned to every isoform position with the same reference residue; positions where the isoform differs from the canonical sequence are not matched. The ESM-1b[15] table we received had already been matched to transcripts by protein sequence.

popEVE[16], EVE and ESM-1v come from the popEVE UK Biobank release of March 12, 2025. They were matched on versioned RefSeq[17] protein identifiers (for example NP_000005.3) and amino-acid substitutions against the RefSeq transcripts of Ensembl VEP 105, with MANE Select and canonical flags taken from RefSeq. Genes were assigned through the one-to-one MANE Select correspondence between RefSeq and Ensembl transcripts (61,949,850 rows; 18,544 transcript pairs) or, otherwise, through the gene symbol at the same variant (1,522,646 rows, including 747 from symbols shared by two Ensembl genes). Requiring versioned identifiers loses the 50 popEVE proteins (of 18,313) whose RefSeq version Ensembl VEP 105 does not report, and with them their EVE and ESM-1v scores.

##### 2.2.3 Genome builds

All scores are on GRCh38. The MPC scores are those computed from gnomAD v2.1.1 (125,748 exomes) and lifted over to GRCh38; the gnomAD v4.1.1 release was not used because it includes individuals of the benchmark cohort. De novo benchmark datasets provided on GRCh37 were lifted to GRCh38[18] separately, excluding negative-strand sites, and restricted to the variants of the table; this affects benchmark labels, not scores.

#### 2.3 Coverage and score conventions

##### 2.3.1 Coverage and the common analysis set

Missing-score rates in the full table range from 0% (CADD) to 20.8% (ESM-1v) (Supplementary Table 2). The manuscript therefore uses two kinds of comparison: per-method analyses, in which each predictor is evaluated on all the variants it scores (outer merge), and common-set analyses, restricted to the variants scored by all 18 methods (inner merge).

The gnomAD analyses of the main text use the common set. The full table contains 49,541,612 rows scored by all 18 predictors, and 47,356,150 of them (47,291,565 distinct variants) have a positive expected count under the mutation model: these are the 47.3 million variants of the main text. Expected counts are missing for 13.1% of the full table: 12.2% of the rows are variants absent from the count table, and 0.84% are rows whose count was stored for another transcript of the gene only. A variant with an expected count but no observed count is treated as unobserved.

Coverage also differs between the cases and the controls of a dataset (Supplementary Fig. 1a,b). In ClinVar (64,439 cases and 397,032 controls), most methods score a larger share of the pathogenic than of the benign variants, whereas in DDD (25,900 case and 4,009 control variants) coverage is similar in the two groups. Such imbalances can bias performance estimates when a method scores a non-random subset of variants, which is why the main comparisons are repeated with the inner merge (Supplementary Note 3.6). Coverage must also be weighed against performance (Supplementary Fig. 1c): popEVE ranks second on DDD enrichment at the top 5% and first at the top 1% but scores only 88% of DDD variants, whereas AlphaMissense ranks third and fourth while covering about 99% of them. Coverage does not explain either the differences in true- and false-positive rates between methods at the top 5% on DDD: these arise from how many cohort variants fall in each method’s genome-wide top 5% (Supplementary Fig. 2).

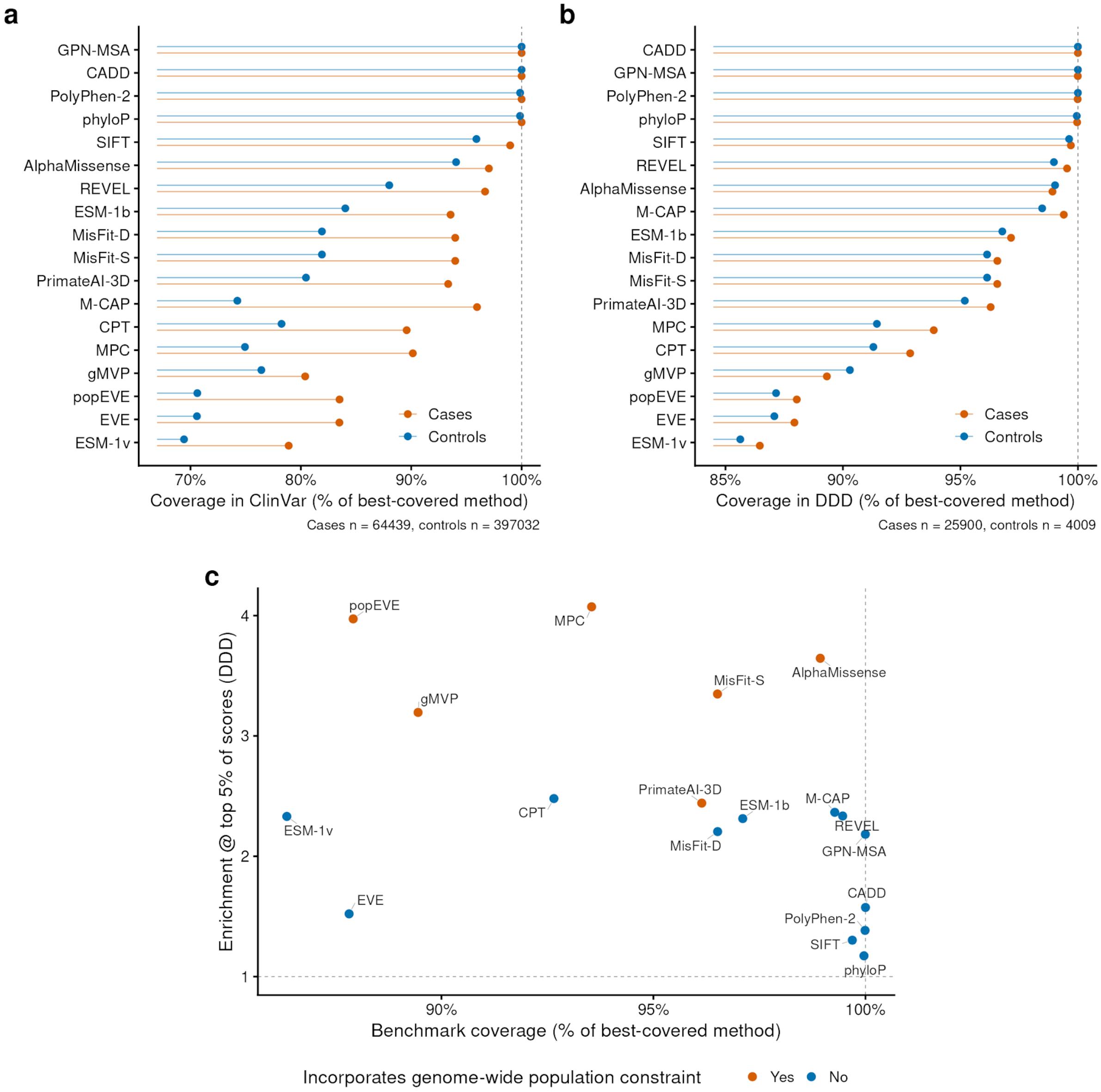

**Supplementary Figure 1** | Variant-level coverage of the methods. a,b, Coverage of each method among the cases and controls of ClinVar (a; 64,439 cases and 397,032 controls) and DDD (b; 25,900 case and 4,009 control variants), as a percentage of the best-covered method. c, DDD enrichment at the top 5% of scores versus coverage of the DDD variants (% of the best-covered method), colored by whether the method incorporates genome-wide population constraint.

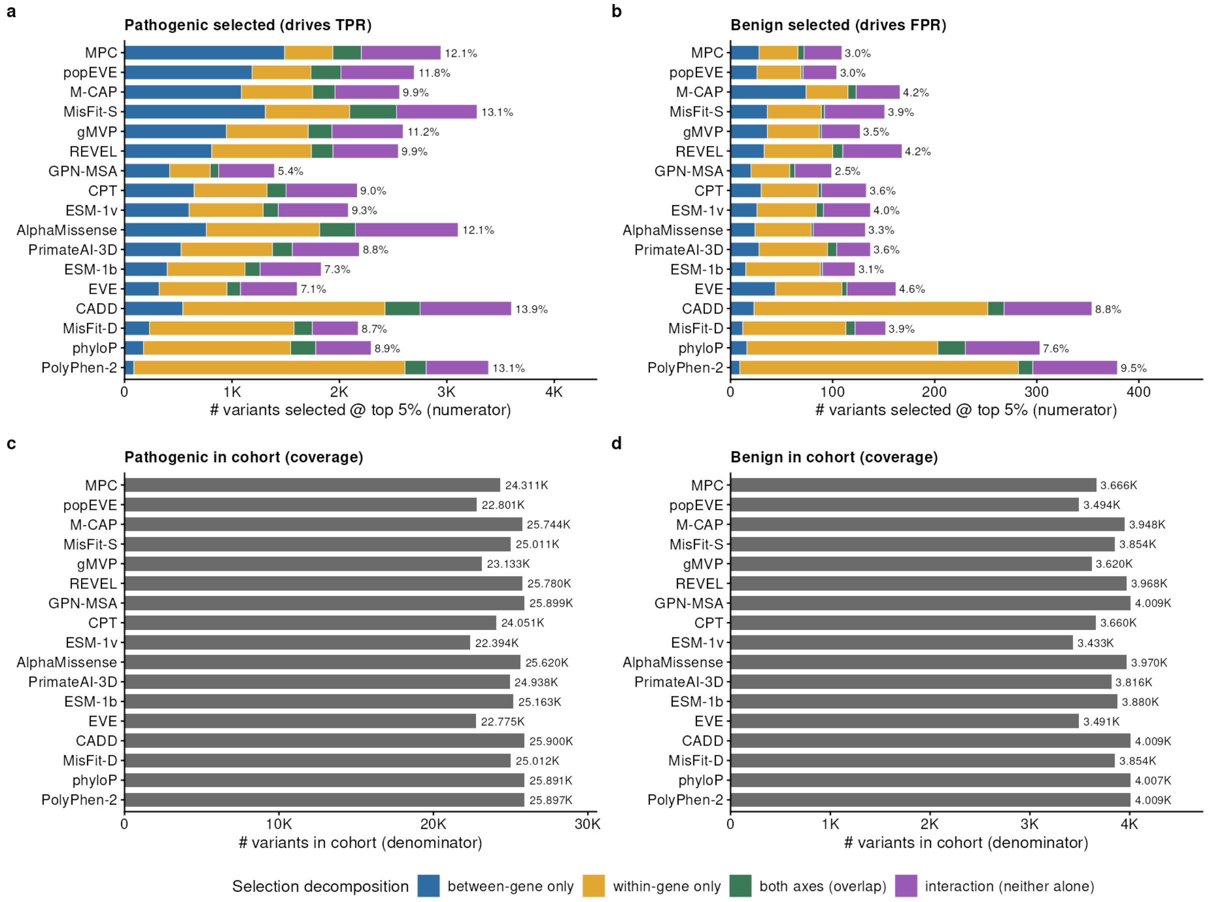



**Supplementary Figure 2** | What drives DDD true- and false-positive rates: selection versus coverage. Decomposition of the genome-wide top-5% selection on DDD into numerator and denominator (companion to Fig. 3c and Extended Data Fig. 5d; all evaluated methods except SIFT). a,b, Numerator — the number of DD-associated (a) and benign/control (b) variants each method selects at the top 5%, stacked by the same four-way between/within decomposition; the annotated percentage is the true-positive (a) and false-positive (b) rate. c,d, Denominator — the number of DD-associated (c) and benign/control (d) variants in each method’s scored cohort (coverage). Left = true/pathogenic, right = false/benign; methods in all panels are in the order of Fig. 3c (decreasing between-gene-only share of the true-positive rate).

##### 2.3.2 Score conventions

All scores were oriented so that higher values mean more deleterious: ESM-1b, SIFT, GPN-MSA, popEVE and ESM-1v were multiplied by −1 before transcript selection, and the resulting score ranges were checked. M-CAP does not score variants with an allele frequency above 1%; the 35,889 rows of such variants (allele frequency above 1% in gnomAD v2.1.1 exomes) were given an M-CAP score of 0, its most benign value, so that they are neither missing nor treated as deleterious.

Five predictors (MPC, MisFit-D, MisFit-S, PrimateAI-3D and PolyPhen-2) are rounded to five significant digits. Tied scores can affect which variants fall exactly at a percentile threshold.

Benchmark labels were collapsed per genomic variant and assigned to all its gene rows, like the scores; the few label conflicts this creates are described in Supplementary Note 3.

#### 2.4 Choices that could change the results

Sections 2.2 and 2.3 describe the table used for every result of the paper. We also examined alternative rules, which were not used for the primary analyses.

##### 2.4.1 Transcript selection edge cases

The transcript hierarchy of Section 2.2.1 has two edge cases, in which a score can come from a transcript other than the one the hierarchy targets. First, because the hierarchy is applied across genes, a gene can receive a score selected from another gene's transcript, and overlapping genes can share a score. Variants assigned to several genes make up 2,772,208 rows (3.47%; 1,357,316 distinct variants), an upper bound on the rows that a selection within each gene could change. Shared-exon clusters such as UGT1A (9 genes), PCDHA (15) and PCDHG (22) are kept as such.

Second, some predictors also score transcripts on which the variant is not missense in Ensembl VEP 105, for example transcripts retired from later Ensembl releases. These transcripts are neither MANE Select nor canonical, so they are used only for variants without a score on a MANE Select or canonical transcript. This mostly affects PrimateAI-3D, for which 571,698 variants are scored only through such transcripts; for MisFit, PolyPhen-2 and MPC, fewer than 5,000 variants are affected.

##### 2.4.2 Alternative tables

To measure how much the two edge cases of Section 2.4.1 change the scores, we built two alternative tables with stricter transcript-selection criteria. The first changes how scores are assigned: it selects scores within each gene and drops unmatched transcripts, which removes both edge cases and changes between 0.9% (SIFT) and 2.4% (PrimateAI-3D) of the scores of the transcript- and protein-indexed predictors examined. For most of them, the changed scores mostly become missing (all of them for PrimateAI-3D); for AlphaMissense, PolyPhen-2 and SIFT, they mostly take another value (for AlphaMissense, 1.24% of the scores take another value and 0.27% become missing). The second changes which variants are included: it keeps only the variants that are missense in a MANE Select transcript, the most conservative definition of a protein-coding change, and removes 9,326,436 rows (11.7%); PrimateAI-3D, popEVE, EVE and ESM-1v lose about a fifth of their remaining scores, and gMVP 13%. Scores assigned at the level of the genomic variant are unchanged in both tables.

We did not recompute the benchmarks on these tables, so the robustness of the results to the transcript rules has not been established directly. The first table changes at most 2.4% of each method's scores. The second removes more rows (11.7%), all of them variants that are not missense in a MANE Select transcript. The rankings are stable under the inner merge, which keeps only the variants scored by every method (Supplementary Fig. 3 and Supplementary Note 3.6), suggesting that they would also be stable under the stricter transcript rules. This evidence is indirect, however, because the variants removed by the inner merge are not those removed by these rules. Gene-level analyses of overlapping genes are the most sensitive to it, because these genes are the only ones in which a score can come from another gene's transcript (3.47% of the rows; Section 2.4.1).

##### 2.4.3 Source versions

We identified the release of each source file by comparing randomly sampled scores with candidate public releases. The header of the CADD file gives release v1.7. The phyloP scores at 25 positions equal those of the Zoonomia[12] 241-mammal track of the UCSC Genome Browser, and not those of the 100-vertebrate, 447-mammal or 470-mammal tracks. The M-CAP scores of 200 variants equal those of dbNSFP[19] v4.0a. The SIFT scores of 200 variants equal those of the Ensembl VEP 105 annotations distributed by gnomAD, the source of the PolyPhen-2 scores, and not the SIFT or SIFT4G scores of dbNSFP v4.0a. The gMVP scores of 182 of 183 variants equal those of the release of February 28, 2021; the remaining variant, in SSX2B, received the score of the same substitution in its paralog SSX2, which encodes an identical protein.

#### 2.5 Seven additional predictors

Besides the 18 predictors of the main text, we added the scores of seven other predictors, which are compared in Supplementary Note 3.9: VEST4, BayesDel without and with allele frequency (BayesDel-noAF and BayesDel-addAF), ClinPred, MetaRNN, and VARITY_R with its leave-one-out version VARITY_R_LOO. VEST4 was taken from dbNSFP[19] 4.0a (GRCh38), which gives one score per Ensembl transcript, and reduced to one score per variant with the transcript hierarchy of Section 2.2.1; BayesDel, ClinPred and MetaRNN were taken from dbNSFP 5.2a (GRCh38; Zenodo 17151994), one score per variant; and VARITY from the authors' release, lifted from GRCh37 to GRCh38 and reduced to its maximum over proteins. They cover 86% (VARITY) to 95% (MetaRNN) of the 78.4 million variants of the table.

### Supplementary Note 3 | Benchmark datasets and results in detail


Jeremy Guez, Trisha Karani, Greg Rohlicek, Emily Nason, Sophie Parsa, Dinan H Elsyad, Ruchit Panchal, Julia Goodrich, Masahiro Kanai, F Kyle Satterstrom, Lethukuthula L Nkambule, Bram L Gorissen, Cotton Seed, Hilary K Finucane, Konrad J Karczewski


#### 3.1 Overview

The main text compares the 18 methods using their original scores across the eight established datasets (Fig. 2 and Extended Data Fig. 4), and separately evaluates their within-gene performance on balanced ClinVar (Extended Data Fig. 7). This note describes all the benchmark datasets (Section 3.2 and Supplementary Table 3) and the overlap of the case–control cohorts with the population data used to train some methods (Section 3.3), details the multiverse analysis of Fig. 1c (Section 3.4), reports the results of every method on every dataset (Section 3.5 and Supplementary Table 4), checks the effect of the merging scheme (Section 3.6 and Supplementary Figs 3 and 4), shows the head-to-head comparisons between every pair of methods and the resolving power of each dataset (Section 3.7 and Supplementary Fig. 5), gives the DDD rate ratio, the separation of methods by each metric and the performance on DDD without controls (Section 3.8), compares seven additional predictors (Section 3.9 and Supplementary Fig. 6), repeats Fig. 2 at the top 10% and 1% of scores (Section 3.10 and Supplementary Figs 7 and 8) and compares four performance metrics (Section 3.11 and Supplementary Table 6).

#### 3.2 Datasets

Supplementary Table 3 summarizes the datasets; sources, versions and processing are given below, and the construction of balanced ClinVar in Supplementary Note 4.

**Supplementary Table 3 | Benchmark datasets.** Variants: positive / negative variants in the benchmark table, before the restriction to the variants scored by a method. Top 5%: set of variants over which the top 5% of a method's scores is taken.

| Dataset | Type | Positives | Negatives | Variants | Top 5% |
| --- | --- | --- | --- | --- | --- |
| DDD | De novo | Missense de novo variants, developmental disorders (31,058 individuals) | Missense de novo variants, controls (7,281 individuals) | 25,900 / 4,009 | Genome-wide |
| ASD | De novo | Missense de novo variants, autism | Missense de novo variants, controls | 11,221 / 3,990 | Genome-wide |
| CHD | De novo | Missense de novo variants, congenital heart disease | Missense de novo variants, controls | 1,948 / 4,025 | Genome-wide |
| SCHEMA | Case–control | Rare missense variants, schizophrenia cases | Rare missense variants, controls | 512,879 / 2,382,942 | Genome-wide |
| Epi25 | Case–control | Rare missense variants, epilepsy cases | Rare missense variants, controls | 853,750 / 1,376,425 | Genome-wide |
| ASC | Case–control | Rare missense variants, autism cases | Rare missense variants, controls | 132,830 / 142,535 | Genome-wide |
| ClinVar | Clinical | Pathogenic / likely pathogenic (release 2026-09-23) | Benign / likely benign, plus variants with allele frequency > 0.1% in gnomAD v4.1 | 64,439 / 397,032 | Genome-wide |
| Balanced ClinVar | Clinical | As ClinVar, in genes with both classes | As ClinVar; majority class of each gene downsampled to the minority | 35,705 / 35,705 | Within gene |
| Fine-mapped GWAS | Association | Fine-mapped causal missense variants | Non-causal missense variants | 1,723 / 50,371 | Dataset |
| gnomAD (chr20) | Population | Possible missense variants of chromosome 20 with no rare allele in the new cohort | Variants observed in the new cohort | 1,475,060 / 170,892 | Genome-wide |
| gnomAD depletion | Population | Observed vs expected rare missense variants in the new cohort (230,747 exomes) | – | 47.3 million variants | Within gene or genome-wide |
| ProteinGym | Functional | Deep mutational scans of human proteins ($\lvert\text{Spearman } \rho\rvert$ within assay) | – | 112,445 variants, 96 assays | – |

**Common processing.** All datasets were mapped to GRCh38 (DDD, CHD, SCHEMA, ASC and fine-mapped GWAS by liftover from GRCh37, discarding variants that map to the negative strand) and restricted to single-nucleotide variants that are missense in at least one Ensembl transcript (VEP 105). The counts of Supplementary Table 3 are given after this restriction.

***De novo* cohorts (DDD, CHD and ASD).** Positives are the *de novo* missense variants of affected individuals: 31,058 individuals with developmental disorders[20], probands with congenital heart disease[21] and autism probands[22]. The three cohorts share the same negatives, which combine the *de novo* missense variants of the controls of the congenital heart disease study[21] and of the unaffected siblings of the autism study[22] (7,281 individuals in total). A variant reported in both a case and a control (16 in DDD and 54 in ASD) was kept once.

**Rare-variant case–control cohorts (SCHEMA, Epi25 and ASC).** Variants come from the published variant-level results of each study[23–25]. A variant is positive if it is observed in cases only and negative if it is observed in controls only; variants observed in both groups are excluded. For ASC, *de novo* variants were removed and allele counts were summed across the sample groups of the study.

**ClinVar and balanced ClinVar.** See Methods and Supplementary Note 4.

**Fine-mapped GWAS.** Positives are missense variants with a posterior inclusion probability above 0.1 for at least one trait in the fine-mapping of BioBank Japan, FinnGen and UK Biobank[26]. Negatives are missense variants from the same resource, matched for minor allele frequency.

**gnomAD.** See Methods and Supplementary Note 6.

The top 5% is taken over all the variants a method scores (genome-wide percentiles), except for fine-mapped GWAS. Its variants are common enough to be detected by association and therefore rarely reach the genome-wide top of the scores, so a genome-wide cutoff leaves too few selected variants for a powered comparison; for this dataset the top 5% is taken over the variants of the dataset. In the separate evaluation on balanced ClinVar (Supplementary Note 4), the top 5% is taken within each gene (each method’s 95th percentile among the possible missense variants of the gene), so that only the ranking of variants within genes is measured. Variants tied at a cutoff are all selected; at the dataset-level cutoffs, this selects more than 5% of the variants only for SIFT, whose scores are discrete (15% on fine-mapped GWAS).

Labels were collapsed per genomic variant and assigned to all its gene rows, as for the scores (Supplementary Note 2). This occasionally creates conflicts. For 110 ClinVar variants classified as pathogenic for one gene and benign for another, the pathogenic label was kept. In addition, 16 DDD and 54 ASD variants appear among both the case and the control variants; each keeps the single label stored in the variant table distributed with GeneticsGym, so the results are reproducible, although this label was not chosen by a fixed rule. These conflicts concern fewer than 0.04% of ClinVar variants, 0.05% of DDD variants and 0.4% of ASD variants, too few to change the results.

#### 3.3 Overlap of the case–control cohorts with population training data

Several methods are trained or tuned on human population variation, such as AlphaMissense and PrimateAI-3D, and CHIVES is trained on the depletion of rare variants in the old cohort, the gnomAD v4 exomes of individuals also included in gnomAD v2 or UK Biobank (Supplementary Note 6). Such methods can learn which variants were observed in these resources. In the *de novo* cohorts, a case or control variant is present in these resources only if other individuals carry the same allele, which reflects its tolerance. In the rare-variant case–control cohorts, by contrast, the variants of one group can be present more often than those of the other if its individuals were themselves sequenced in these resources.

This is the case in SCHEMA and Epi25. Both case and control variants are rare (virtually none exceeds an allele frequency of 0.1% in gnomAD v2 exomes), yet control variants are much more often present in gnomAD v2 exomes: 78.1% against 52.6% of the case variants in SCHEMA and 55.9% against 42.4% in Epi25, compared with 36.5% against 34.0% in DDD and 55.7% against 54.9% in ASC. The same holds for the old cohort (81.7% against 64.2% in SCHEMA and 71.8% against 59.0% in Epi25, compared with 45.9% against 43.7% in DDD and 66.0% against 65.5% in ASC, among the variants with sufficient coverage). The most likely explanation is that some SCHEMA and Epi25 controls were also sequenced in gnomAD v2. As a result, absence from gnomAD alone separates cases from controls: selecting variants absent from gnomAD v2 exomes gives an enrichment of 2.17 in SCHEMA and 1.31 in Epi25, higher than any of the 18 methods (at most 1.39 and 1.17, both MPC), but only 1.04 in DDD.

We therefore repeated the comparison of Supplementary Note 8.5 (top 5% of scores genome-wide, on the variants scored by the 18 methods and CHIVES) on the variants of each cohort not observed in the old cohort, which removes the variants observed during the training of CHIVES and most of those present in gnomAD v2. In SCHEMA, enrichment fell for CHIVES (from 1.51 to 1.22) and for 16 of the 18 published methods (MPC from 1.39 to 1.12; it rose slightly for CADD and phyloP), and the order of the published methods changed (Spearman $\rho$ =

0.63 between the two versions), with MisFit-S (1.13), MPC (1.12) and AlphaMissense (1.10) ahead. In Epi25, enrichment fell to at most 1.08 (CHIVES and MisFit-S; $\rho = 0.85$).

The restriction reduced the advantage of the methods that incorporate genome-wide population constraint (AlphaMissense, popEVE, MPC, MisFit-S, gMVP and PrimateAI-3D): their mean enrichment relative to the other methods fell from +16% to +6% in SCHEMA ($P = 8 \times 10^{-31}$) and from +8% to +3% in Epi25 ($P = 2 \times 10^{-11}$; paired bootstrap of genes). In the de novo cohorts and ASC, by contrast, the same restriction did not change this advantage ($P \geq 0.10$) and did not lower enrichment (DDD: CHIVES from 5.62 to 5.78 and MPC from 4.42 to 5.19; ASC: CHIVES from 1.22 to 1.22 and popEVE from 1.17 to 1.22).

Most of the enrichment of the methods in SCHEMA and Epi25 therefore reflects the overlap of their controls with population resources rather than the prediction of variant effects. We report the filtered versions of these two cohorts alongside the original ones when comparing CHIVES with the published predictors (Supplementary Note 8.5), and keep all the variants of the *de novo* cohorts and ASC, whose case and control variants are equally often present in these resources.

Fine-mapped GWAS raises a different question. Its positives and negatives are matched for allele frequency, so frequency alone does not separate them, but both are common enough to be among the variants that methods trained on population variation (such as AlphaMissense and PrimateAI-3D) learn as tolerated; performance on this dataset may therefore still be affected by this overlap, which we did not quantify.

#### 3.4 Multiverse analysis

The multiverse of Fig. 1c crosses eight datasets, six performance metrics and three merging schemes (144 combinations). Ranking disagreement between combinations that differ in only one dimension was measured as $1 -$ Kendall’s $\tau b$, with larger values indicating greater differences, and averaged across comparisons for each dimension (Extended Data Fig. 1c). In the principal coordinate analysis of the pairwise $1 - \tau b$ distances (Fig. 2e), individual methods are projected as biplot vectors. The ordination was restricted to the outer merge and to enrichment at the top 10% and 5%, AUPRC and partial AUROC at 5%; the uncertainty of each dataset’s position is shown by resampling genes with Poisson(1) weights (200 replicates), recomputing the top-5% ranking and projecting it onto the ordination with Gower’s out-of-sample formula.

#### 3.5 Every method on every dataset

Fig. 2a–d and Extended Data Fig. 4 show the enrichment at the top 5% of the 18 methods on every dataset (values in Supplementary Table 4), in the order of their DDD enrichment. Independent of publication year, methods that incorporate genome-wide population constraint lead on the de novo and case–control cohorts, less so on ClinVar (4.3 places, $P = 0.10$), and not on fine-mapped GWAS (Fig. 2f). Confidence intervals are wide on the smaller de novo cohorts (ASD and CHD), where most methods are indistinguishable. The corresponding within-gene evaluation on balanced ClinVar is described in Supplementary Note 4.

To assess the stability of method rankings across datasets (Supplementary Fig. 9d), we performed 1,000 paired variant-level Poisson bootstrap replicates[27]. Within each dataset, variants were assigned independent Poisson(1) weights shared across methods, preserving the paired comparisons. In each replicate, enrichment at the top 5% was recalculated with the cutoffs held fixed, methods were ranked within each of the eight datasets (using original ClinVar and average ranks for ties), and these ranks were averaged across datasets to obtain one mean rank per method. We report the median of this mean rank across replicates, with its 95% percentile interval. Variants with the same label and the same selection status for every method contribute identically to all enrichments, so they were grouped and each group received a single Poisson weight with mean equal to its size, which is exactly equivalent and much faster. Using within-gene balanced ClinVar instead of original ClinVar barely changes the aggregate ranking (Spearman $\rho = 0.98$ between the two mean ranks; the six leading methods are unchanged and no method moves by more than three positions; Supplementary Note 4.4.2).

To test whether methods that incorporate genome-wide population constraint outperform the others independently of publication year (Fig. 2f), we ranked the methods on each dataset and regressed their ranks on an indicator of genome-wide population constraint and on the rank of the publication year of the score version evaluated (Supplementary Table 2). As in all analyses involving publication year, phyloP was excluded (Methods). MisFit-D was also excluded, as the only method that learns from population allele counts only within genes; counting it in either group gives similar results. The effect is the coefficient of the indicator, in ranks, with its 95%

confidence interval, and its two-sided P value was obtained from 100,000 permutations of the residuals of the regression on publication year alone (Freedman–Lane).

**Supplementary Table 4 | Results of the 18 methods on every dataset.** Provided as a separate spreadsheet. Enrichment at the top 5% of scores with its 95% confidence interval, numbers of positives and negatives, coverage and the set over which the top 5% is taken, for the 18 methods on the established datasets, balanced ClinVar and the binary gnomAD benchmark restricted to chromosome 20, used in Extended Data Fig. 8a (Fig. 2a–d and Extended Data Figs 4 and 7b; outer merge); the ratio of observed to expected de novo mutations among the top 5% of scores on DDD, ASD and CHD (Extended Data Figs 3d and 4b,d); binary gnomAD enrichment and depletion over the whole genome (Extended Data Fig. 8c,d); and depletion of the top 5% in the gnomAD new cohort, within genes and genome-wide, with its 95% confidence interval (Fig. 4a; inner merge).

#### 3.6 Inner versus outer merge

The outer merge evaluates each method on all the variants it scores, so the methods of Fig. 2a–d are compared on partly different variants. With the inner merge, each dataset is restricted to the variants scored by all 18 methods, 45–70% of the variants depending on the dataset (Supplementary Fig. 4a–j). M-CAP, which does not score variants with an allele frequency above 1%, is included because these variants were given its most benign score (Supplementary Note 2). The values change by a median of 0.2–12.5% depending on the dataset, and at most by 39% (CADD on balanced ClinVar; Supplementary Fig. 4k). The rankings of the two merges are strongly correlated (Spearman $\rho \geq 0.94$ on 8 of the 10 benchmarks; 0.93 on ASD and 0.84 on CHD, two of the smaller datasets), and the leading method is the same on every dataset except three, where the common-set leader's confidence interval overlaps that of the per-method leader: REVEL instead of gMVP on fine-mapped GWAS, popEVE instead of MisFit-S on ASC and CPT instead of AlphaMissense on balanced ClinVar. The largest changes of rank concern methods with close values in the middle of the ranking, such as GPN-MSA and CPT, which move by up to seven ranks. Supplementary Fig. 3 shows the same stability for all 18 methods on DDD and ClinVar.

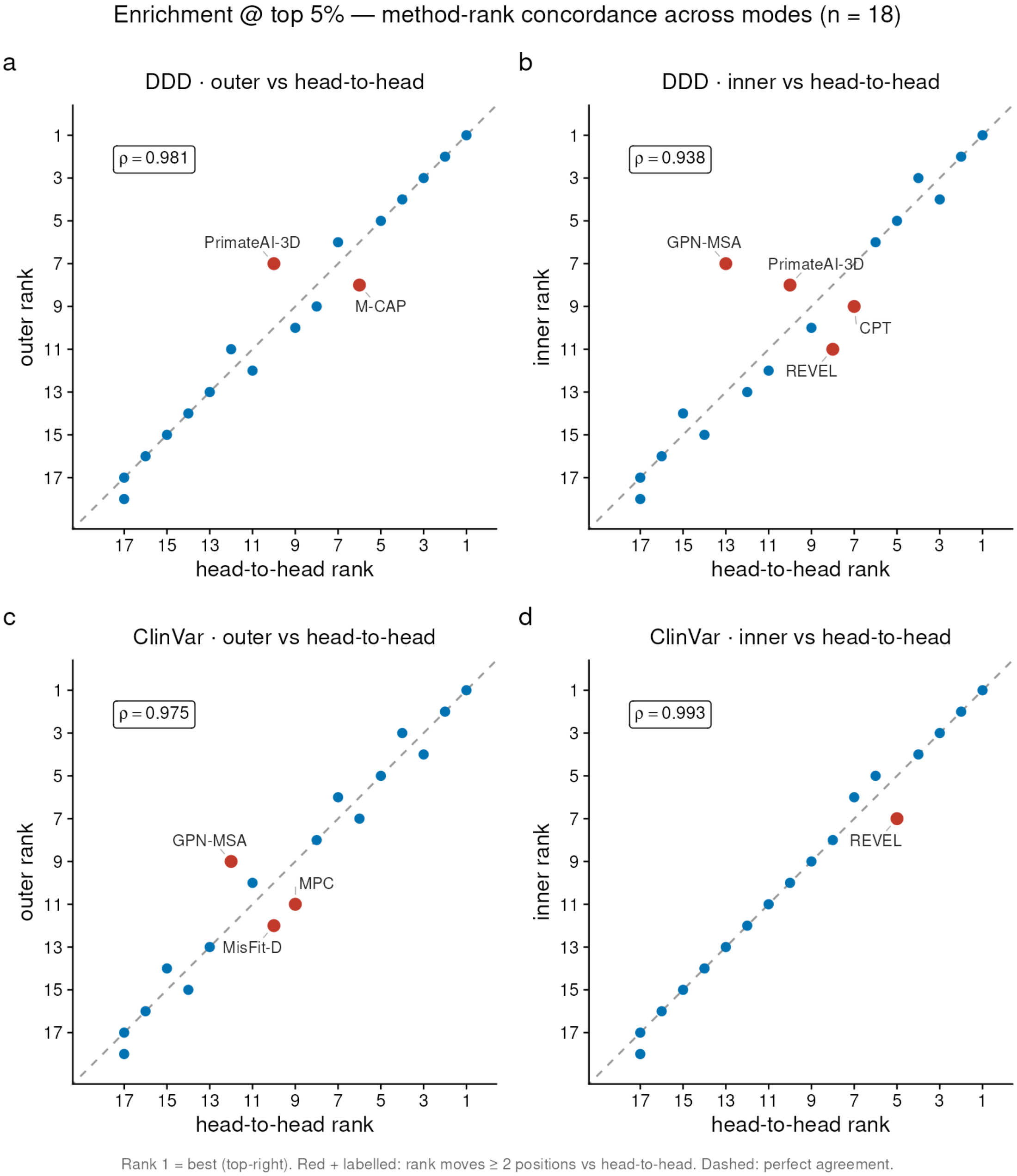


**Supplementary Figure 3 | The variant-merging scheme barely changes the ranking.** Cross-method rank agreement between the head-to-head (Copeland) ranking and the outer and inner merging schemes, ranked by enrichment at the top 5%, for DDD (a, outer; b, inner) and ClinVar (c, outer; d, inner). Head-to-head rank is on the x-axis; rank 1 (best) is placed top-right and the dashed line marks perfect agreement. Spearman rank correlation ($\rho$) is annotated in each panel; methods that move ≥ 2 positions relative to head-to-head are highlighted in red.

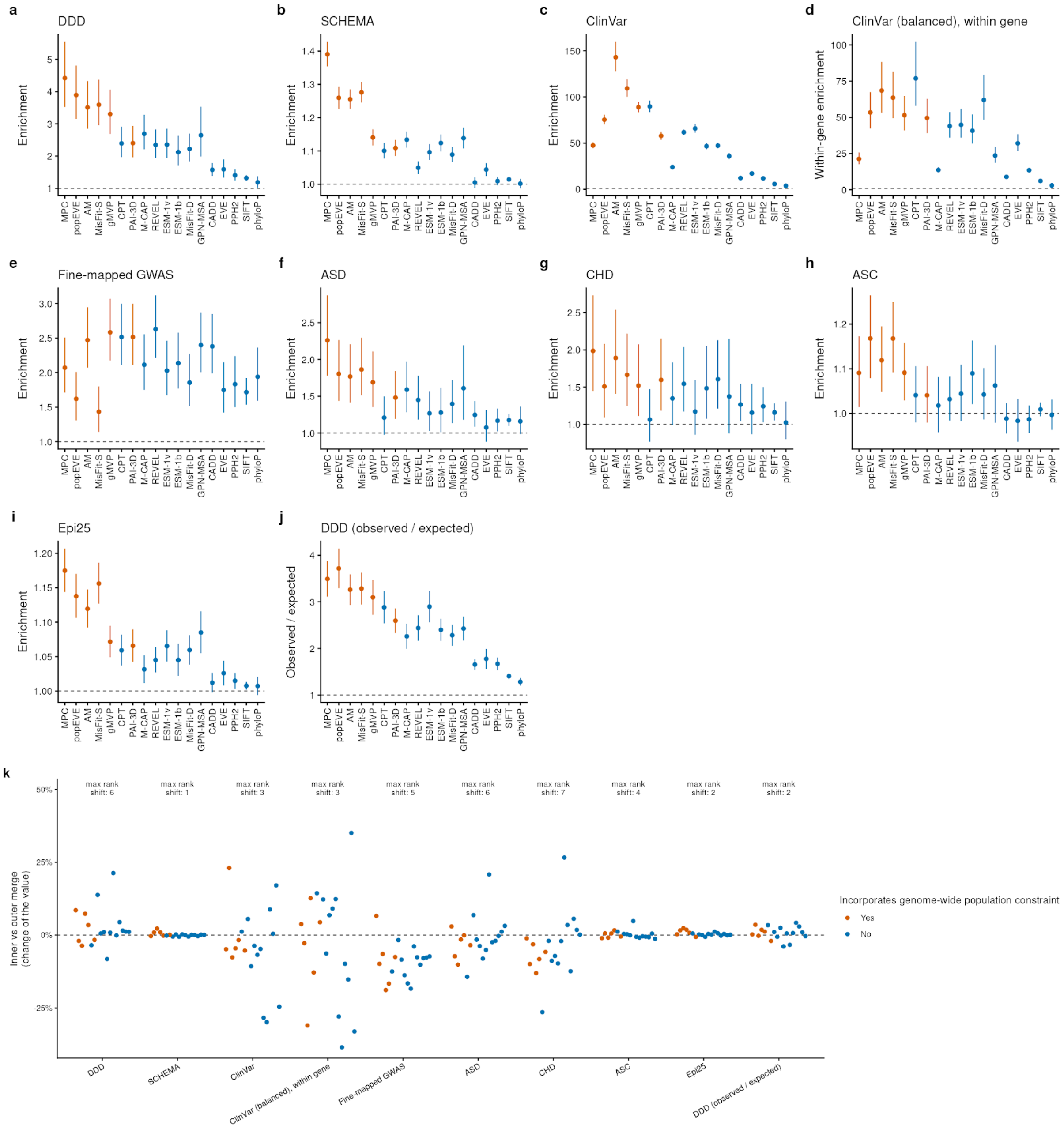


**Supplementary Figure 4 | The merging scheme barely changes the comparison of the methods.** a–j, Enrichment at the top 5% of scores on the eight established datasets, balanced ClinVar and the DDD observed-to-expected analysis, with the inner merge: each dataset is restricted to the variants scored by all 18 methods. The top 5% is taken genome-wide, within the dataset for fine-mapped GWAS, and within each gene for balanced ClinVar. k, Change of each method's value (colored by whether the method incorporates genome-wide population constraint) from the outer to the inner merge, per dataset; above each dataset, the largest change of rank among the 18 methods.

#### 3.7 Head-to-head comparisons and statistical power

In the head-to-head scheme, every pair of methods is compared on the variants both score, and methods are ranked by their number of significant wins (Copeland ranking; Methods). Supplementary Fig. 5 shows the resulting win matrices on the eight established datasets and on balanced ClinVar. Datasets differ markedly in resolving power: Epi25, SCHEMA, ClinVar and balanced ClinVar separate most pairs, DDD a large part of them, whereas the smaller de novo cohorts (ASD and CHD) leave most comparisons non-significant.

In the head-to-head scheme, the scores of each pair are converted to percentile ranks within their shared variants. Differences were assessed using a one-sided Fisher’s exact test for enrichment, a paired DeLong test for AUROC[28], and paired bootstrap tests with 200 resamples for AUPRC and partial AUROC. We calculated 95% confidence intervals for AUROC using DeLong’s method and for AUPRC and partial AUROC using 200 bootstrap resamples. For enrichment, confidence intervals were calculated on the log scale with the delta method, using the variance $1/\mathrm{TP} - 1/n_{\mathrm{pos}} + 1/\mathrm{FP} - 1/n_{\mathrm{neg}}$, and exponentiating the log enrichment ± 1.96 standard errors; when any cell of the contingency table was zero, 0.5 was added to all four cells[29,30], the Haldane–Anscombe correction.

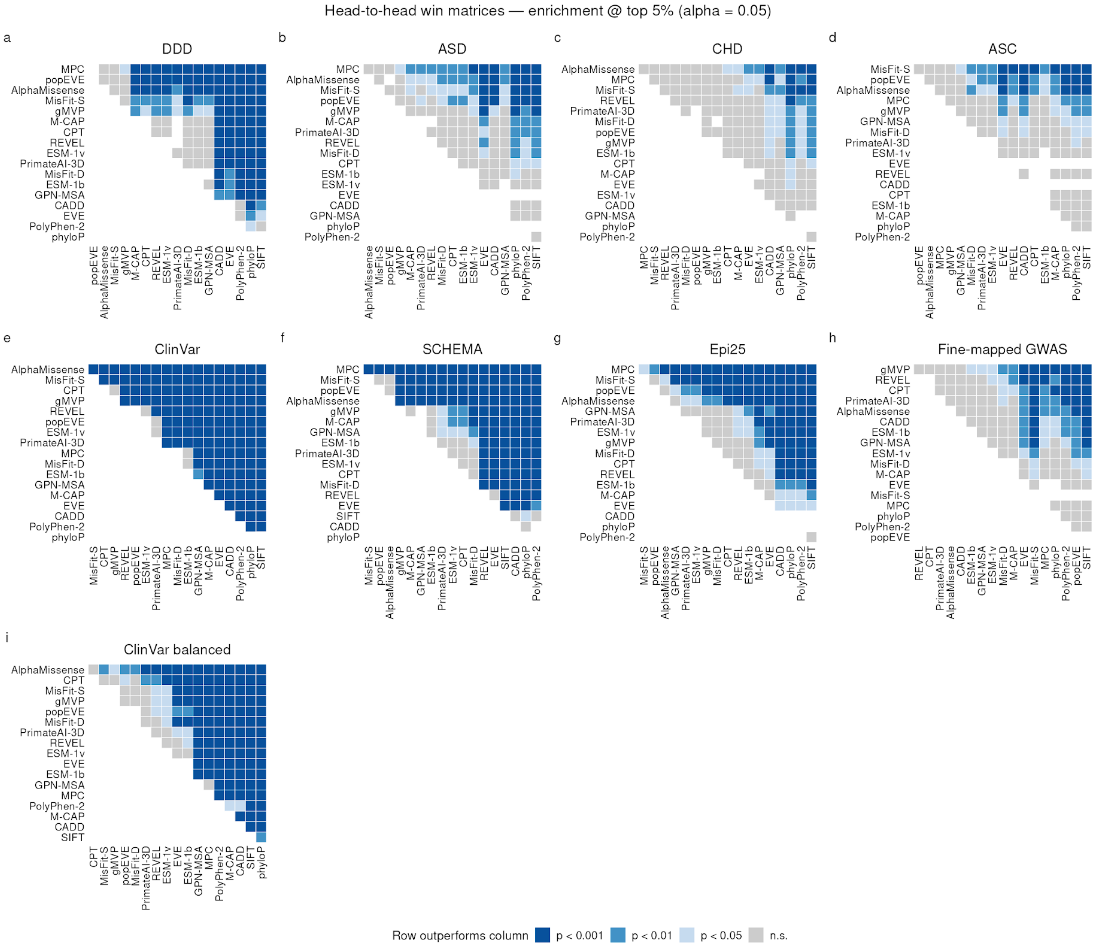


**Supplementary Figure 5 | Head-to-head win matrices across datasets.** Pairwise tournament on enrichment at the top 5%. a, DDD. b, ASD. c, CHD. d, ASC. e, ClinVar. f, SCHEMA. g, Epi25. h, Fine-mapped GWAS. i, Balanced ClinVar (top 5% within each gene). In each matrix the 18 methods are ordered by the Copeland leaderboard (rank 1 = best, top-left); the upper triangle shows, for every pair, whether the row method significantly outperforms the column method (paired one-sided test), shaded by significance tier.

#### 3.8 DDD rate ratio, separation of methods and performance without controls

For DDD, we additionally calculated the rate ratio of selected *de novo* variants per individual in cases versus controls, $RR = (TP/N_{cases})/(FP/N_{controls})$, with 31,058 case and 7,281 control individuals, and its 95% confidence interval on the log scale using the Wald standard error $\sqrt{(1/TP + 1/FP)}$. Separation of the methods by a metric was measured on DDD as the number of pairs among the nine leading methods by that metric that it resolves, that is, whose difference is significant (one-sided $P < 0.05$), with the same test for rate ratios and AUROC: a paired bootstrap of the variants scored by both methods, resampling genes 1,000 times.

In de novo cohorts, performance can also be measured without controls, by comparing the de novo variants observed in cases with those expected under neutrality from mutation rates. This is useful when few control variants are available: on DDD (7,281 control individuals), the observed-to-expected ratio (O/E) resolves 33 of the 36 pairs among the nine leading methods, compared with 22 for case–control enrichment (Extended Data Fig. 3d,e). We report it for DDD, ASD and CHD (Extended Data Figs 3d and 4b,d).

It was measured as the ratio of observed to expected *de novo* variants among the top 5% of scores (a ratio of 1 indicating no excess), the expected counts coming from the gnomAD mutation-rate model[31] multiplied by the gnomAD regional mutation rate and scaled to each cohort on its synonymous de novo variants (Extended Data Fig. 3d); as for gnomAD depletion (Supplementary Note 6.6), variants tied at the cutoff received fractional weights so that exactly 5% of variants were selected.

#### 3.9 Performance of seven additional predictors

The 18 predictors of the main text are recent or widely cited methods. We also evaluated seven other predictors (Supplementary Table 5), all trained on clinical labels: VEST4[32], BayesDel without and with allele frequency (BayesDel-noAF and BayesDel-addAF)[33], ClinPred[34], MetaRNN[35], and VARITY_R with its leave-one-out version VARITY_R_LOO[36]. Their sources and coverage are given in Supplementary Note 2.5. Three of them, BayesDel-addAF, ClinPred and MetaRNN, take the population allele frequency of the variant as an input.

**Supplementary Table 5 | The seven additional predictors.** Columns as in Supplementary Table 2. Year: publication year of the method (VEST4 is a later version of VEST, published in 2013). Key: VEST4 scores were reduced to one score per variant with the transcript hierarchy of Supplementary Note 2, and VARITY scores to their maximum over proteins. None of the seven scores is reversed or incorporates genome-wide population constraint. AF input (✓): takes the population allele frequency of the variant as an input. Clinical labels: curated variant labels used to train the method. Missing: share of the 78,447,895 missense variants of the table without a score.

| Predictor | Year | Source used | Key | AF input | Clinical labels | Missing |
|---|---|---|---|---|---|---|
| VEST4 | 2013 | dbNSFP v4.0a | Transcript | | HGMD | 5.5% |
| BayesDel-noAF | 2017 | dbNSFP v5.2a (Zenodo 17151994) | Variant | | ClinVar, UniProt | 5.7% |
| BayesDel-addAF | 2017 | dbNSFP v5.2a (Zenodo 17151994) | Variant | ✓ | ClinVar, UniProt | 5.7% |
| ClinPred | 2018 | dbNSFP v5.2a (Zenodo 17151994) | Variant | ✓ | ClinVar | 7.5% |
| MetaRNN | 2022 | dbNSFP v5.2a (Zenodo 17151994) | Variant | ✓ | ClinVar | 4.8% |
| VARITY_R | 2021 | VARITY release, lifted from GRCh37 | Variant | | ClinVar, HGMD, UniProt | 13.8% |
| VARITY_R_LOO | 2021 | VARITY release, lifted from GRCh37 | Variant | | ClinVar, HGMD, UniProt | 13.8% |

Supplementary Fig. 6 repeats Fig. 5a–c with these seven predictors, on the variants scored by all 25 predictors and the models (inner merge, which keeps 98.4–99.3% of the variants scored by the 18 predictors and CHIVES, depending on the dataset), so the values of the 18 predictors and of the models differ slightly from Fig. 5. None of the seven does better than the best published methods on gnomAD depletion or in the de novo and case–control cohorts. The best of them reach a within-gene depletion of 0.377 (ClinPred, against 0.397 for AlphaMissense and 0.438 for CHIVES; $P < 0.0001$ against AlphaMissense) and a DDD enrichment of 2.62 (VARITY_R, against 4.43 for MPC and 5.73 for CHIVES; $P = 0.0008$ against MPC). These seven predictors are older than most of the 18 and are trained on clinical labels, which are concentrated in a small number of well-studied genes, whereas gnomAD depletion and the cohorts measure variants across all genes.

On within-gene balanced ClinVar, in contrast, the three predictors that take allele frequency as input have the highest enrichments: BayesDel-addAF (147), MetaRNN (107) and ClinPred (91), compared with 78 for CPT and 72 for CHIVES. Only BayesDel-addAF is significantly higher than both CHIVES and CPT ($P < 0.0001$ and $P = 0.002$). MetaRNN is significantly higher than CHIVES ($P = 0.04$) but not CPT ($P = 0.11$), and ClinPred is not significantly higher than either ($P \geq 0.20$). These predictors were trained on clinical labels, and the negatives of our ClinVar benchmark include variants selected on their gnomAD allele frequency (Methods of the main text). An allele-frequency input can therefore identify many of these negatives directly, because a variant that is common in gnomAD is likely to be labeled benign whatever its effect on the protein. Their advantage on this benchmark therefore partly reflects how the benchmark is built, rather than a better prediction of variant effects.

We also retrained CHIVES with the additional predictors as inputs, using the same settings and training variants (Supplementary Note 8). Adding the four that do not take allele frequency as input (VEST4, BayesDel-noAF, VARITY_R and VARITY_R_LOO) did not improve CHIVES. The only significant change was a small decrease in SCHEMA enrichment (1.51 with the additional inputs against 1.52 without; $P = 0.03$). All other differences were not significant: within-gene gnomAD depletion 0.437 against 0.438 ($P = 0.15$), genome-wide depletion 0.751 against 0.751 ($P = 0.40$), and enrichment 5.64 against 5.73 in DDD ($P = 0.79$), 2.09 against 2.23 in CHD ($P = 0.30$) and 68 against 72 on balanced ClinVar ($P = 0.53$). This suggests that CHIVES does not depend strongly on the particular set of published predictors it combines.

The three predictors that take allele frequency as input (BayesDel-addAF, MetaRNN and ClinPred) are unsuitable as inputs: because CHIVES is trained on the depletion of each variant in gnomAD, an input containing the variant's gnomAD allele frequency gives the model part of its training target. Consistent with this, adding all seven predictors raised performance only where gnomAD information leaks into the evaluation: within-gene gnomAD depletion (0.473; $P < 0.0001$) and SCHEMA enrichment, whose controls overlap gnomAD (1.76; $P < 0.0001$). It lowered performance on genome-wide gnomAD depletion (0.744; $P < 0.0001$) and on the independent DDD cohort (4.74; $P = 0.009$), and did not significantly change CHD (1.95; $P = 0.22$) or balanced ClinVar (95; $P = 0.09$).

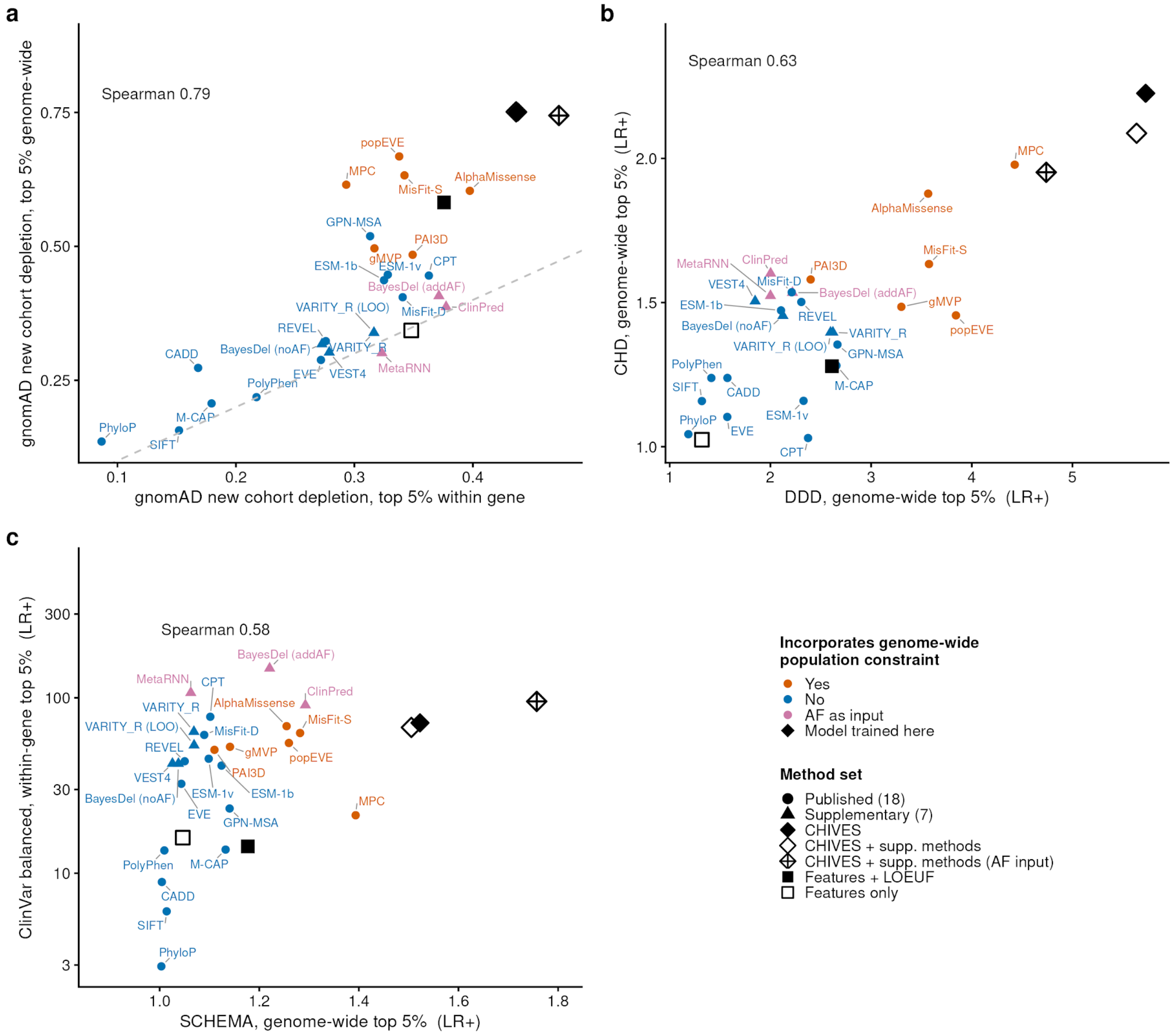


**Supplementary Figure 6 | Seven additional predictors.** As Fig. 5a–c, with the seven additional predictors (triangles) and two CHIVES models trained with them as additional inputs: "CHIVES + supp. methods", with the four that do not take allele frequency as input, and "CHIVES + supp. methods (AF input)", with all seven. a, Depletion among the top 5% within genes and genome-wide in the gnomAD new cohort. b, Enrichment at the genome-wide top 5% in DDD and CHD. c, Enrichment at the genome-wide top 5% in SCHEMA and at the within-gene top 5% in balanced ClinVar (log scale). Methods are colored by whether they incorporate genome-wide population constraint, with the predictors that take the allele frequency of the variant as input in pink; the five models trained here are in black, each with its own symbol (legend); in a, CHIVES and CHIVES + supp. methods coincide. All points are evaluated on the variants scored by all 25 predictors and the models (inner merge). Spearman ρ across all points is shown.

### 3.10 Other score thresholds

Fig. 2 compares methods at the top 5% of scores; Supplementary Figs 7 and 8 repeat the comparison at the top 10% and 1%, changing only the threshold. The method ranking is largely preserved: on every established dataset, the ranking at either threshold correlates with that at the top 5% (Spearman $\rho \geq 0.74$). The advantage of methods that incorporate genome-wide population constraint also holds (Supplementary Figs 7f and 8f). It is significant on all six de novo and case–control cohorts at the top 10% ($P \leq 0.03$) and on five of them at the top 1% ($P \leq 0.02$; CHD, $P = 0.11$), and absent on fine-mapped GWAS at both thresholds ($P \geq 0.84$). On ClinVar, these methods rank 4.2 places higher at the top 10% ($P = 0.09$) and 5.2 places higher at the top 1% ($P = 0.047$); results on balanced ClinVar are described in Supplementary Note 4.4.2.

We use the top 5% as the primary threshold because it balances two limitations: the top 1% contains few variants in the smaller cohorts, reducing statistical power, whereas the top 10% dilutes the high-score regime in which predictors are used to prioritize variants.

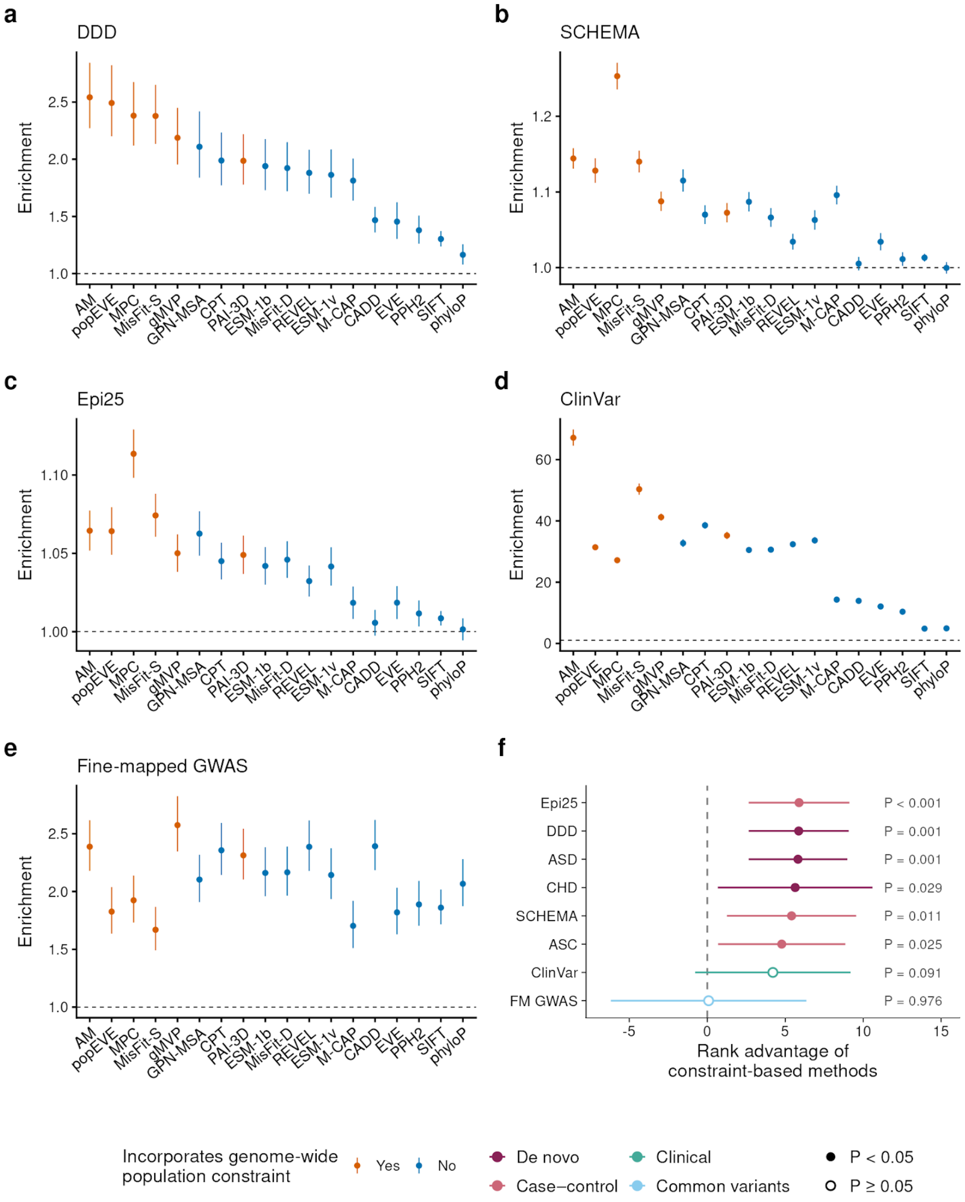


**Supplementary Figure 7 | Fig. 2 at the top 10% of scores.** As Fig. 2, with the top 10% of scores instead of the top 5% in every panel. a–e, Enrichment of the 18 methods, outer merge, with 95% confidence intervals, on DDD (a), SCHEMA (b), Epi25 (c), ClinVar (d), and fine-mapped GWAS (e), with the methods in the order of their DDD enrichment at this threshold. f, Ranks gained by the methods that incorporate genome-wide population constraint over the other methods on each dataset, adjusted for publication year, as in Fig. 2f.

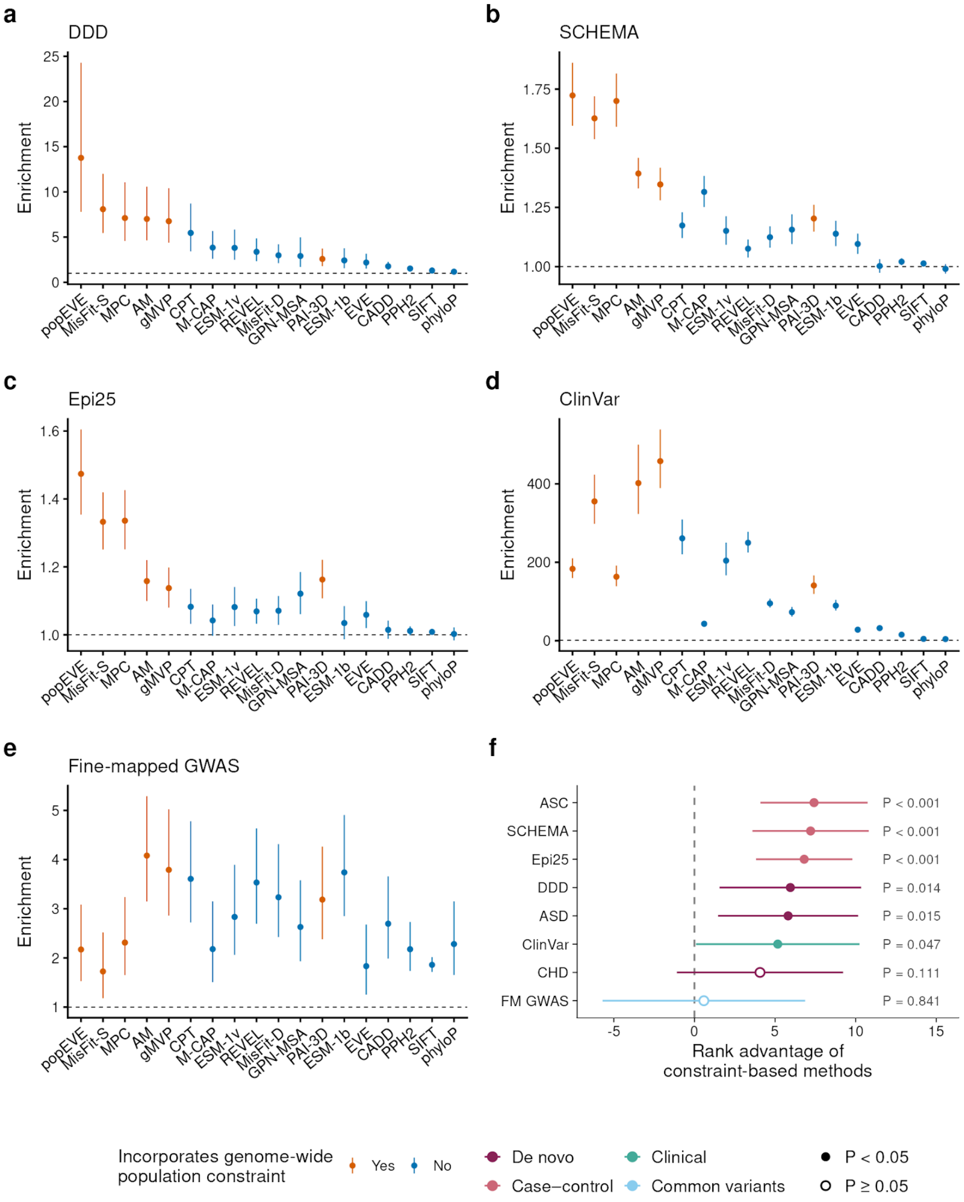


**Supplementary Figure 8 | Fig. 2 at the top 1% of scores.** As Fig. 2, with the top 1% of scores instead of the top 5% in every panel. a–e, Enrichment of the 18 methods, outer merge, with 95% confidence intervals, on DDD (a), SCHEMA (b), Epi25 (c), ClinVar (d), and fine-mapped GWAS (e), with the methods in the order of their DDD enrichment at this threshold. f, Ranks gained by the methods that incorporate genome-wide population constraint over the other methods on each dataset, adjusted for publication year, as in Fig. 2f.

#### 3.11 Choice of performance metric

The main analyses use enrichment at the top 5% of scores, because predictors are used to prioritize a small number of candidate variants. We compared it with the three other metrics of the multiverse: AUROC, which summarizes the whole ranking, and AUPRC and partial AUROC (false-positive rate $\leq 0.05$), which emphasize its top, on the eight established datasets and the binary gnomAD dataset (Supplementary Table 6). The rankings of the 18 methods by enrichment agreed closely with those by partial AUROC (median Spearman $\rho = 0.97$ across the nine datasets) and AUPRC (0.93), but less with those by AUROC (0.67; from 0.41 on ASC to 0.86 on gnomAD). The leading method also often changed under AUROC: gMVP instead of MPC on DDD and ASD, and REVEL instead of AlphaMissense on ClinVar.

To compare how well the four metrics separate methods, we compared every pair of the 18 methods on the variants scored by both, at the head-to-head cutoffs. Each comparison used a paired bootstrap of genes (1,000 replicates), shared across the four metrics. We call a pair resolved when the observed difference is stable: the one-sided P value, the fraction of replicates in which the difference has the opposite sign, is below 0.05.

Among the nine leading methods by each metric (36 pairs), enrichment resolved more pairs than AUROC in the cohorts of rare variants under strong selection: DDD (22 against 6), ASD (17 against 0) and ASC (12 against 3). In CHD, both resolved 2. Enrichment resolved about as many pairs as AUROC in SCHEMA (27 against 26), Epi25 (23 against 26) and ClinVar (29 against 33), and fewer in fine-mapped GWAS (8 against 28). Thus, enrichment is most informative where differences between methods are concentrated among the highest-scoring variants. AUPRC and partial AUROC resolved at least about as many pairs as enrichment in every dataset.

The reversal in the two association datasets follows from their design. Their variants must be common enough for association testing, so positives and negatives alike lie in the bulk of the score distribution, which AUROC measures, and the top 5% of these small datasets (8,190 and 26,581 variants scored by all methods) contains few variants. Enrichment at the top of the ranking is therefore most informative for rare variants under strong selection, the setting of variant prioritization, and least informative for association datasets.

**Supplementary Table 6 | Agreement and resolving power of four performance metrics.** $\rho$: Spearman correlation between the rankings of the 18 methods by enrichment at the top 5% and by AUROC, AUPRC or partial AUROC (false-positive rate $\leq 0.05$), outer merge. Resolved: number of pairs among the nine leading methods by each metric (36 pairs) whose difference is significant (one-sided $P < 0.05$; paired bootstrap of genes, 1,000 replicates shared by the four metrics, on the variants scored by both methods), with the number among all 153 pairs in parentheses. ClinVar: original version. gnomAD: binary version on chromosome 20 (Supplementary Note 6.6), for which resolved pairs were not computed.

| Dataset | $\rho$, AUROC | $\rho$, AUPRC | $\rho$, partial AUROC | Resolved, enrichment | Resolved, AUROC | Resolved, AUPRC | Resolved, partial AUROC |
| --- | --- | --- | --- | --- | --- | --- | --- |
| DDD | 0.72 | 0.95 | 0.97 | 22 (115) | 6 (99) | 22 (122) | 25 (122) |
| ASD | 0.59 | 0.96 | 0.96 | 17 (85) | 0 (36) | 14 (85) | 19 (90) |
| CHD | 0.51 | 0.83 | 0.93 | 2 (63) | 2 (29) | 3 (54) | 4 (60) |
| ASC | 0.41 | 0.93 | 0.95 | 12 (67) | 3 (19) | 13 (78) | 12 (79) |
| SCHEMA | 0.67 | 0.96 | 0.99 | 27 (132) | 26 (113) | 33 (140) | 30 (135) |
| Epi25 | 0.78 | 0.93 | 0.99 | 23 (123) | 26 (112) | 28 (128) | 23 (118) |
| ClinVar | 0.60 | 0.80 | 0.90 | 29 (141) | 33 (139) | 28 (138) | 27 (136) |
| Fine-mapped GWAS | 0.75 | 0.90 | 0.97 | 8 (85) | 28 (130) | 22 (119) | 13 (95) |
| gnomAD (chr20) | 0.86 | 0.94 | 1.00 | – | – | – | – |

### Supplementary Note 4 | ClinVar as a benchmark and as a calibration set


Jeremy Guez, Trisha Karani, Emily Nason, Dinan H Elsyad, Konrad J Karczewski, Hilary K Finucane


#### 4.1 Overview

ClinVar[5] is the most widely used clinical benchmark for missense variant effect predictors (Fig. 1a). Since 2022, it has also been used to calibrate predictor scores into evidence strengths under the variant classification guidelines of the American College of Medical Genetics and Genomics and the Association for Molecular Pathology (ACMG/AMP)[37], specifically for the PP3 and BP4 criteria[38,39]. Both applications assume that ClinVar's pathogenic/likely pathogenic (P/LP) and benign/likely benign (B/LB) variants are representative of the variants encountered in practice.

In this note, we examine how the selection of ClinVar variants affects both benchmarking and clinical calibration. We find that pathogenic variants are concentrated in a relatively small number of genes, whereas benign variants tend to have unusually low predictor scores compared with other variants in the same gene. This selection of benign controls, rather than of pathogenic cases, largely explains why ClinVar shows a stronger within-gene performance signal. We further examine how balancing pathogenic and benign variants within genes and evaluating within-gene ranking reduce the contribution of gene-level ascertainment to ClinVar performance. We also find that this effect has intensified in recent releases and may lead to overestimated evidence strengths when predictor scores are calibrated using ClinVar.

#### 4.2 Data and approach

We matched benchmark variants to five ClinVar VCF releases (December 2017, December 2019, January 2022, January 2024 and September 2026) using GRCh38 genomic coordinates and reference and alternate alleles. For each variant, we recorded its clinical classification, review status (number of stars) and population allele frequency[40–42] (the highest allele frequency reported by ClinVar from ExAC, the Exome Sequencing Project and the 1000 Genomes

Project). We also identified the earliest of these releases in which the variant was classified as P/LP or B/LB.

To assess how the choice of benign controls influences predictor performance, we compared ClinVar B/LB variants with three sets of uncurated controls:

- **Mutation-weighted controls:** 397,032 variants sampled across the genome according to their expected *de novo* mutation rates, which is how *de novo* mutations arise in unaffected individuals and hence how DDD controls are generated.
- **Population controls:** 397,032 variants sampled uniformly from variants observed in gnomAD v4[43], most of which are rare.
- **DDD controls:** the control variants of the DDD benchmark.

For each of the 18 predictors, we measured performance at three levels: genome-wide, based on whether a variant ranked among the top 5% of all variants by its raw score; between-gene, based on whether its gene-mean score ranked among the top 5% of possible missense variants assigned their gene-mean scores; and within-gene, based on whether the variant ranked among the top 5% of variants in its own gene (full-pool within-gene percentile).

This implementation reproduces the enrichment results of the main analyses to machine precision for all predictors and ranking levels, on ClinVar, DDD and the control-swapped datasets.

#### 4.3 Composition of benchmark cases and controls

We constructed the benchmark from the September 2026 ClinVar release. It contains 64,439 P/LP variants with at least one review star and 397,032 negatives from two sources:

- **ClinVar benign variants:** 176,445 B/LB variants with at least one review star (44% of the negatives).
- **gnomAD population variants:** 220,587 missense variants with an allele frequency above 0.1% in gnomAD v4.1 that are not classified as B/LB in ClinVar (the remaining 56%).

Unless otherwise stated, the analyses below use all ClinVar B/LB variants, regardless of review status (178,396 variants), and show the full benchmark negative set alongside for comparison.

Original ClinVar is used in the overall predictor comparisons and the between-gene and within-gene decomposition (Figs 1–3 and Extended Data Figs 1–6 and 8a). Balanced ClinVar is used in the evaluation of within-gene discrimination and in the residue-feature and CHIVES analyses (Extended Data Fig. 7, Figs 4 and 5 and Extended Data Figs 9 and 10). Both versions are reported in the supplementary benchmark comparisons. Balanced ClinVar is downsampled within each gene with a fixed seed. To assess its sensitivity to this random downsampling, we repeated the per-gene downsampling with seeds 0–20 and recomputed enrichment at the within-gene top 5% for all 18 methods. Method rankings were highly stable relative to the downsampling used throughout (median Spearman $\rho = 0.988$; minimum 0.965): AlphaMissense ranked first with every seed, and no method moved by more than four positions.

#### 4.4 Gene-level ascertainment of pathogenic variants

ClinVar pathogenic variants are concentrated in a relatively small number of genes: half occur in just 175 genes, compared with 2,306 genes for DDD case variants. Grimm et al.[44] reported the same concentration in earlier variant databases and attributed it in part to research practice, as genes with a known pathogenic variant are studied further; we quantify this relationship. Even among genes with similar levels of constraint, those with more publications tend to have more ClinVar pathogenic variants: after accounting for constraint, a tenfold increase in publication count is associated with 14 times as many pathogenic variants per gene in ClinVar, but only 1.2 times as many case variants in DDD (Extended Data Fig. 2a,b; Methods).

This uneven distribution creates a between-gene signal that predictors can exploit without distinguishing pathogenic from benign variants within the same gene. For example, a score that simply ranks genes by their publication count shows predictive performance on ClinVar, because more extensively studied genes tend to have more recorded pathogenic variants (Fig. 1d). Grimm et al.[44] showed the same effect with a predictor that gives each variant the labels of the other variants of its protein, which they called type 2 circularity; publication count reaches it without using any variant label.

##### 4.4.1 Reducing the impact of gene-level ascertainment

Following previous studies cited in the main text, we constructed balanced ClinVar by retaining genes containing both pathogenic and benign variants and randomly downsampling the more frequent class within each gene. The resulting dataset contains 35,705 variants of each class across 3,674 genes. Because each gene contributes equal numbers of pathogenic and benign variants, gene-level scores such as publication count and LOEUF have an enrichment of 1 by construction. Taking each method’s top 5% within each gene also removes the gene-level component of the scores, allowing us to evaluate within-gene discrimination. This extends the evaluation of Grimm et al.[44] on proteins that contain both pathogenic and neutral variants, where gene-level information cannot help.

Balancing reduces but does not eliminate the concentration of pathogenic variants in well-studied genes: half of the pathogenic variants occur in 331 genes in balanced ClinVar, compared with 175 in original ClinVar and 2,306 for DDD case variants (Extended Data Fig. 7a). The resulting evaluation therefore isolates within-gene discrimination but remains weighted toward clinically studied genes.

Balancing ClinVar and evaluating the top 5% within each gene reverses the order of 23 of the 153 method pairs (Extended Data Fig. 7b). To test whether this exceeds what sampling noise alone produces, we compared it with the number of pairs ordered differently by two independent bootstrap replicates of balanced ClinVar. In each replicate, every gene received a Poisson(1) weight shared by its variants and by all methods, and the selections were held fixed. Over 20,000 replicate pairs, sampling noise reversed 8.4 pairs on average (95th percentile 14, maximum 24), and only 2 replicate pairs reached 23 (one-sided $P = 1.5 \times 10^{-4}$). This null is conservative, because balanced ClinVar is the smaller and noisier of the two datasets: two replicates of ClinVar reverse only 6.0 pairs on average. A variant-level bootstrap gives the same conclusion (7.6 pairs on average, $P = 1 \times 10^{-4}$), and the observed number of reversals is itself stable across replicates (95% interval 16–28).

Across methods, within-gene enrichment on balanced ClinVar closely follows the within-gene component of enrichment on original ClinVar (Pearson $r = 0.96$; Spearman $\rho = 0.95$): once the top 5% is taken within genes, balancing changes the order of the methods little, and its main role is to remove the enrichment of scores that only know the gene. Methods relatively stronger between genes also gain ranks on DDD relative to balanced ClinVar (Spearman $\rho = 0.66$, $P = 0.003$; Supplementary Note 5).

Publication counts keep only the PubMed articles linked to at most ten human genes, to exclude large-scale screens, and NCBI Gene identifiers were mapped to Ensembl genes with the NCBI gene_info file. A gene-level score (publication count or LOEUF) was evaluated by taking genes in decreasing order of the score until 5% of all possible missense variants were selected, the last gene being split proportionally, and computing the enrichment on each dataset. Because these scores select whole genes, 95% confidence intervals were obtained from 10,000 bootstrap resamplings of genes, keeping the gene ranking fixed. The two gene-level scores were compared on each dataset by the ratio of their enrichments over the same resamplings, with a two-sided P value equal to twice the fraction of resamplings on the other side of 1. Across the 18 methods, the association of a method’s gene-mean score with publication count (partial Spearman correlation across genes, controlling for LOEUF) and with constraint (with −LOEUF, controlling for publication count) was related to its loss of enrichment on balanced ClinVar (log of the enrichment on ClinVar divided by the within-gene enrichment on balanced ClinVar) by a partial Pearson correlation controlling for the other association, with a two-sided P value from 100,000 permutations of the losses across methods.

##### 4.4.2 Robustness to score thresholds and benchmark choice

We repeated the evaluation on balanced ClinVar at the top 10% and 1% of scores within each gene (Supplementary Fig. 9a,b). The advantage of methods incorporating genome-wide population constraint was not significant at any threshold ($P = 0.06$ at the top 10% and 5%; $P = 0.29$ at the top 1%; Supplementary Fig. 9c). On original ClinVar, these methods ranked 4.2–5.2 places higher, significantly only at the top 1% ($P = 0.09$, 0.10 and 0.047 at the top 10%, 5% and 1%). This is consistent with balancing removing the between-gene signal that constraint captures. The top 1% is also unreliable on balanced ClinVar: the best methods select only 6 to 8 benign variants, so a single variant changes their enrichment by more than 10% and their confidence intervals span about a fourfold range. This supports the top 5% as the primary threshold.

Using balanced instead of original ClinVar barely changes the aggregate ranking of predictors across the established datasets (Spearman $\rho = 0.98$; Supplementary Fig. 9d). The six leading methods are the same, and the largest change is MisFit-D, which ranks 12th with original ClinVar and 9th with balanced ClinVar. DDD enrichment agrees less with balanced ClinVar than with original ClinVar across methods (Spearman $\rho = 0.67$ against 0.78; Supplementary Fig. 9e), consistent with both DDD and original ClinVar rewarding between-gene signal, which balancing removes.

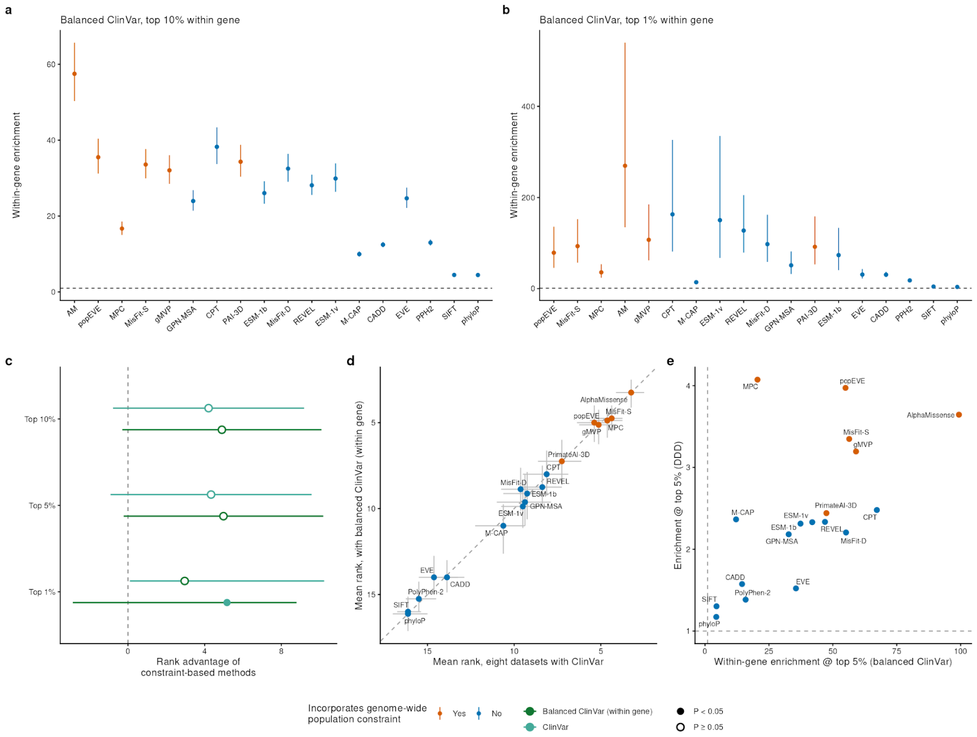


**Supplementary Figure 9 | Robustness of predictor comparisons to the ClinVar evaluation procedure.** a,b, Enrichment of the 18 methods at the top 10% (a) and 1% (b) of scores within each gene on balanced ClinVar, outer merge, with 95% confidence intervals, colored by whether the method incorporates genome-wide population constraint, with the methods in the order of their DDD enrichment at the same threshold. c, Ranks gained by the methods that incorporate genome-wide population constraint over the other methods on original ClinVar and on within-gene balanced ClinVar at the top 10%, 5% and 1% of scores, adjusted for publication year, as in Fig. 2f; filled points, $P < 0.05$. d, Mean rank of each method across the eight established datasets with original ClinVar (x) or within-gene balanced ClinVar (y), with 95% confidence intervals from 1,000 paired variant-level Poisson bootstrap replicates (Supplementary Note 3.5); dashed line $y = x$. e, Enrichment at the top 5% of scores within each gene on balanced ClinVar (x) versus genome-wide enrichment on DDD (y), outer merge; dashed lines mark no enrichment. Points are colored by whether the method incorporates genome-wide population constraint.

#### 4.5 Variant-level selection of benign variants

ClinVar B/LB variants mostly come from the same clinically tested genes as the pathogenic variants: 56% lie in a gene with at least one P/LP variant, compared with 31% of mutation-weighted random variants and 26% of variants observed in gnomAD. They also tend to receive unusually low predictor scores compared with other variants in the same gene. Across the 18 predictors, a median of only 0.53% of ClinVar B/LB variants ranked among the top 5% of variants within their gene, compared with 4.2% of mutation-weighted random variants, 3.7% of DDD controls and 3.3% of variants observed in gnomAD (Supplementary Fig. 10a).

This pattern was consistent regardless of review status or allele frequency. Among benign variants with at least two review stars, 0.52% ranked in the top 5% of their gene, compared with 0.52% of single-submitter variants. The proportions were also similar for common benign variants (allele frequency ≥1%; 0.45%) and rare ones (allele frequency below 0.1% or absent; 0.50%). Because rare variants cannot have been classified as benign on allele frequency alone, this pattern points to other variant-level evidence correlated with predictor scores, most directly computational evidence under the BP4 criterion.

This selection operates on variants within genes, not on the genes themselves. ClinVar B/LB variants were not substantially underrepresented in high-scoring genes: 4.8% occurred in the top 5% of genes, compared with 5.5% of random variants. In other words, ClinVar benign variants are distributed across genes like uncurated variants, but tend to have lower scores than other variants of the same gene. The benchmark negatives selected on gnomAD allele frequency showed an intermediate pattern, with 1.3% ranking in the top 5% of their gene.

#### 4.6 Control selection shapes between- and within-gene performance

To determine whether pathogenic cases or benign controls explain the differences between ClinVar and DDD benchmarking, we repeated the analyses with different control sets.

First, we kept ClinVar pathogenic variants fixed and replaced the curated B/LB controls with uncurated controls. This reduced median within-gene enrichment from 33.1 to 4.5–5.7, while between-gene enrichment changed only modestly, from 3.4 to 2.6–3.6 (Supplementary Fig.

10b). Across predictors, overall performance became more strongly correlated with between-gene performance (Pearson r = 0.86–0.89, compared with 0.51 with ClinVar B/LB controls and 0.58 with all the negatives of the benchmark in the main text), resembling the pattern observed in DDD.

We then performed the reverse experiment, keeping DDD cases fixed but replacing their controls with ClinVar B/LB variants. This increased median within-gene enrichment from 1.6 to 10.6. Overall performance became more strongly correlated with within-gene performance (r = 0.84 versus 0.64) and less correlated with between-gene performance (r = 0.41 versus 0.92). The full benchmark negative set, which includes population-frequency-based controls, gave intermediate enrichments of 18.0 within genes and 4.7 between genes.

Changing the controls barely affected the agreement between ClinVar and ProteinGym[7] deep mutational scanning results (Extended Data Fig. 6): cross-method correlations went from 0.40 to 0.39 at the variant level and from 0.73 to 0.84 within genes. The agreement with experimental measurements is therefore driven by ClinVar pathogenic cases, which also rank higher in their gene than DDD cases (20% of ClinVar pathogenic variants are in the top 5% of their gene, compared with 6.5% of DDD case variants).

Together, these findings show that the choice of benign controls largely determines how much within-gene performance is observed in ClinVar benchmarking. ClinVar pathogenic cases carry biologically informative within-gene variation, but the larger within-gene signal of ClinVar mainly reflects how its benign variants are selected rather than an intrinsic difference in predictor performance.

#### 4.7 Use of clinical labels by the predictors

Training on clinical labels is type 1 circularity, the first of the two forms described by Grimm et al.[44] (type 2 is discussed in Section 4.4, and a potential third form in Section 4.8): a predictor trained on the variants of a benchmark, or on variants from the curated sources it draws on, can appear more accurate on that benchmark than it is. The 18 predictors use clinical labels to very different degrees (table below, summarized in Supplementary Table 2). Two were trained directly on ClinVar labels and one used ClinVar only to tune and calibrate its model. Three were trained on other databases of curated disease mutations (HGMD and UniProt), which overlap

ClinVar because the same variants reported in the literature are deposited in all of them, and one uses such a predictor as an input. The remaining eleven do not use clinical labels; when ClinVar appears in their publications, it is only as an evaluation set.

| Predictor | Use of clinical labels | Details (publication) |
| --- | --- | --- |
| gMVP | Trained on ClinVar | Positives: ClinVar pathogenic and likely pathogenic variants (at least one star), HGMD (2013) disease mutations and UniProt disease variants. Negatives: ClinVar benign and likely benign variants, SwissVar polymorphisms and rare DiscovEHR variants (Zhang et al. 2022). |
| MPC | Trained on ClinVar | ClinVar pathogenic and likely pathogenic missense variants (release of March 5, 2023) in 2,987 haploinsufficient genes against common gnomAD variants; PolyPhen-2 is one of its inputs (Chao et al. 2024). |
| AlphaMissense | Tuned on ClinVar | Trained on weak labels from human and primate population variants. 2,526 ClinVar variants (equal numbers of pathogenic and benign per gene) were used to stop training and select hyperparameters, and ClinVar to calibrate the score, a monotonic transformation that does not change variant ranks (Cheng et al. 2023). |
| M-CAP | Trained on other curated mutations | HGMD (Pro 2015.2) pathogenic variants against rare ExAC variants; its inputs include nine published scores, among them PolyPhen-2, MetaLR and MetaSVM (Jagadeesh et al. 2016). |
| PolyPhen-2 | Trained on other curated mutations | HumVar model (used by Ensembl VEP): UniProt disease-causing mutations against human missense variants without disease annotation (Adzhubei et al. 2010). |
| REVEL | Trained on other curated mutations | HGMD (2015.2) disease mutations against rare putatively neutral ESP variants; its 13 component scores include predictors trained on curated mutations (e.g. MutPred, VEST, PolyPhen-2). ClinVar was used only as a test set (Ioannidis et al. 2016). |
| CADD | Through an input score | Trained on human-derived against simulated variants, without clinical labels; PolyPhen-2 and SIFT scores are among its inputs, and the new annotations of v1.7 were assessed on ClinVar (Schubach et al. 2024). |
| CPT | None | Trained on deep mutational scans with evolutionary and structural features; ClinVar used for evaluation only (Jagota et al. 2023). |
| ESM-1b | None | Protein language model without labels; ClinVar used for evaluation only (Brandes et al. 2023). |
| ESM-1v | None | Protein language model without labels; evaluated on deep mutational scans (Meier et al. 2021). |
| EVE | None | Unsupervised generative model of protein alignments; ClinVar used for evaluation only (Frazer et al. 2021). |
| GPN-MSA | None | DNA language model trained on multispecies alignments without labels; ClinVar used for evaluation only (Benegas et al. 2025). |
| MisFit-D, MisFit-S | None | Trained on population data (gnomAD and UK Biobank) without pathogenicity labels (Zhao et al. 2025). |
| phyloP | None | Conservation across 241 mammals, without labels (Pollard et al. 2010; Christmas et al. 2023). |
| popEVE | None | EVE and ESM-1v scores rescaled across proteins with population data (gnomAD and UK Biobank); ClinVar used for evaluation only (Orenbuch et al. 2025). |

| | | |
|---|---|---|
| PrimateAI-3D | None | Trained on common primate variants against unobserved variants; ClinVar used for evaluation only (Gao et al. 2023). |
| SIFT | None | Conservation in homologous sequences, without labels; thresholds set on LacI, lysozyme and HIV protease substitutions (Ng and Henikoff 2003). |

These categories define the colors of Fig. 3a,b and Extended Data Figs 5a,b and 6 of the main text. They concern ClinVar and the curated databases that overlap it, not the de novo and case–control cohorts, which are therefore the cleanest independent benchmarks, with the exception of MPC, whose training uses DDD-derived gene labels (main text).

#### 4.8 Curation drift and a potential third form of circularity

We next examined whether the selection of ClinVar benign variants has changed over time. Among benign variants first classified in 2024–2026, only 0.46% ranked in the top 5% of their gene, compared with 0.59–0.67% of those classified through 2021. In contrast, the proportion of pathogenic variants ranking in the top 5% remained stable (19.2–21.0%; Supplementary Fig. 10c).

This shift had a substantial effect on measured performance. Restricting the benchmark to variants first classified after January 2024 increased the median within-gene enrichment across the 18 predictors from 25 to 42. The increase came entirely from a lower false-positive rate (median 0.63% to 0.46%), while the true-positive rate remained nearly unchanged (19.6% versus 19.9%). The relative ranking of predictors remained largely stable (Spearman $\rho = 0.90$).

One possible explanation is a form of circularity in which computational predictor scores contribute to clinical variant classifications, and those same classifications are later used to evaluate the predictors. Grimm et al.[44], who described two other forms of circularity (overlap between training and test variants, and gene-level biases arising when genes contain exclusively pathogenic or benign variants), anticipated this one: variants newly entered in databases may be labeled with the help of existing predictors, which then appear to perform well on later releases. Our results are consistent with this mechanism but do not prove it. This third form could inflate the apparent performance of every predictor that correlates with the tools used during curation, even when the evaluated variants were never used during model training.

ClinVar does not record the evidence codes underlying individual classifications, so we cannot establish that computational evidence caused the shift. However, its timing coincides with the broader adoption of computational evidence following ClinGen's calibration of the PP3/BP4 criteria[38,45]. Like Grimm et al.[44], Pejaver et al.[38] and Stenton et al.[45] have highlighted this risk and recommended recording which computational tools and scores were used during variant classification.

#### 4.9 Consequences for clinical calibration

The ClinGen framework uses ClinVar variants to calibrate computational predictor scores into evidence strengths under the ACMG/AMP variant classification guidelines[38,46]. It estimates local likelihood ratios by comparing predictor scores between P/LP and B/LB variants (rare variants with at least one review star, in genes with at least one pathogenic variant), together with a prior probability of pathogenicity of 4.41% derived from rare gnomAD variants in disease genes.

This approach may overestimate evidence strength if ClinVar benign variants are less likely to receive high predictor scores than the benign variants encountered in practice. In that case, the false-positive rate of high-scoring intervals would be underestimated, leading to inflated likelihood ratios.

To investigate this possibility, we reproduced the ClinGen calibration setting (64,432 P/LP and 97,231 B/LB variants) and recalculated the likelihood ratios of the published AlphaMissense and ESM-1b score intervals[39], replacing ClinVar benign variants with rare variants observed in gnomAD from the same genes. Because these population variants include some pathogenic variants, we removed an expected pathogenic fraction of 4.41%, with additional analyses assuming 2% and 10% (Supplementary Fig. 10d).

The choice of benign controls substantially affected the likelihood ratios. With ClinVar benign variants, the published score intervals reached their intended evidence strengths: for example, AlphaMissense scores ≥0.990 had a likelihood ratio of 67, corresponding to Strong pathogenic evidence. With population-based controls, this ratio dropped to 16 (12 to over 60 depending on the assumed pathogenic fraction). Similar reductions occurred for the other intervals: the likelihood ratios of the three lower AlphaMissense pathogenic intervals fell to 5.3, 3.3 and 2.1, and those of ESM-1b to 8.8, 4.4 and 2.3. These reductions generally corresponded to evidence strengths one to three points below the published calibrations, and the lowest intervals no longer reached Supporting evidence. Benign evidence was also weaker: for AlphaMissense scores ≤0.070, the likelihood ratio favoring benignity decreased from 60 to 23.

These findings have several limitations. Variants observed in gnomAD may include pathogenic variants carried by healthy heterozygotes or hypomorphic alleles, possibly exceeding the assumed 4.41% pathogenic fraction. In addition, allele frequencies were not matched, and ClinVar pathogenic variants are themselves subject to ascertainment bias. Our results therefore do not establish that the published calibration thresholds are incorrect, and Stenton et al.[45] found that Strong evidence calls are relatively uncommon per proband.

Rather, ClinVar-derived likelihood ratios may be overestimated relative to a population-based reference. More robust calibration could use population-based reference sets with an explicit pathogenicity prior, variants validated by multiplexed functional assays[47,48], and independent evaluations on variants classified after calibration.

#### 4.10 Implications for benchmarking

ClinVar primarily measures how well predictors distinguish pathogenic variants from curated benign variants within known disease genes. The method rankings it produces are informative and relatively stable across releases, but the magnitude of enrichment and the balance between within-gene and between-gene performance are largely determined by how ClinVar variants are selected and classified.

Balanced ClinVar neutralizes the contribution of gene-level scores to enrichment by including equal numbers of pathogenic and benign variants from each gene. Taking the top 5% within each gene further isolates the ability of predictors to rank variants within genes. However, this evaluation remains weighted toward clinically studied genes and does not address the variant-level selection of benign variants, which tend to have unusually low predictor scores within their genes.

These findings emphasize the need to evaluate predictors on complementary benchmarks with uncurated controls, such as *de novo* disease cohorts and gnomAD depletion, which measure performance on the variants found in patients' genomes. ClinVar-based evaluations should also report the database release used and, where possible, compare variants classified at different times.

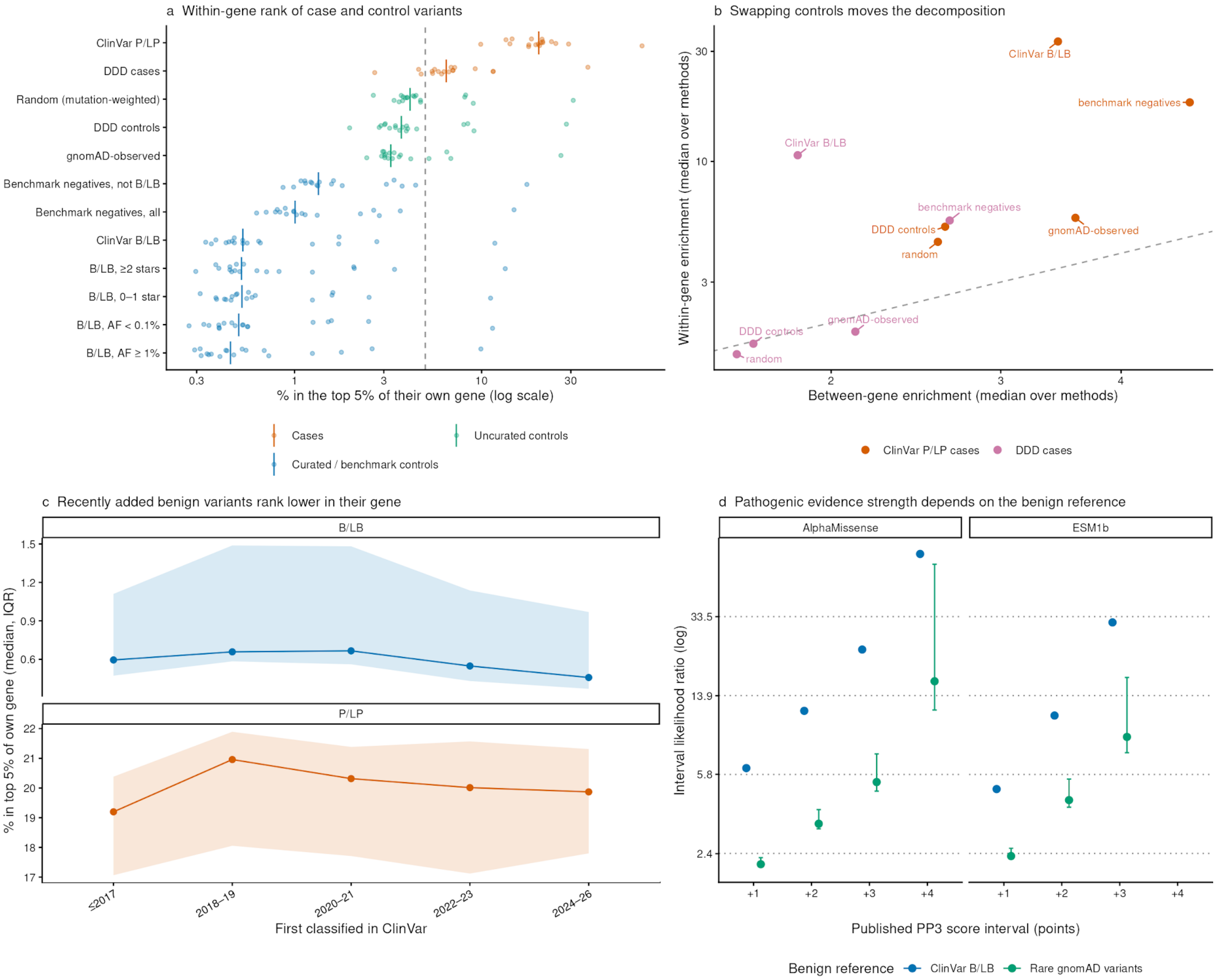


**Supplementary Figure 10 | ClinVar benign variants are selected at the variant level, which shapes both benchmarking and calibration.** a, Percentage of variants in the top 5% of their own gene (full-pool within-gene percentile), for case sets (orange), uncurated controls (green) and curated or benchmark controls (blue). Points are the 18 methods and bars their median; the dashed line marks 5%. b, Median between-gene (x) and within-gene (y) enrichment over methods when ClinVar P/LP cases (orange) or DDD cases (pink) are paired with each control set; log scales, dashed line $y = x$. c, Percentage of ClinVar B/LB (top) and P/LP (bottom) variants in the top 5% of their own gene, by the release in which they were first classified (median and interquartile range over methods). d, Likelihood ratio of each published pathogenic (PP3) score interval for AlphaMissense and ESM1b[39], estimated with ClinVar B/LB variants (blue) or with rare gnomAD-observed variants from the same genes after removal of the expected pathogenic fraction (green; $\pi$ = 4.41%, bars span $\pi$ = 2–10%, capped at 60). Dotted lines mark the target likelihood ratios for 1 to 4 points (2.4, 5.8, 13.9 and 33.5).

### Supplementary Note 5 | Predictor abilities and dataset demands


Jeremy Guez, Emily Nason, Dinan H Elsyad, Hilary K Finucane, Konrad J Karczewski


#### 5.1 Overview

The main text shows that DDD and ClinVar reward between- and within-gene ability differently (Fig. 3a,b and Extended Data Fig. 5), and that the balance of the two is largely a property of each predictor (Fig. 3c,d). Here we test whether this balance predicts on which dataset a predictor ranks best. This note defines the measure of this balance and the comparison of ranks (Section 5.2), reports their association (Section 5.3) and discusses its limitations (Section 5.4).

#### 5.2 Approach

For each of the 18 predictors, we computed the ratio of its between-gene enrichment (enrichment of its gene-mean score) to its within-gene enrichment (enrichment of its within-gene percentile), both at the genome-wide top 5% of ClinVar (Extended Data Fig. 5a,b). A ratio near 0 marks a predictor whose signal lies almost entirely within genes (EVE, 0.08); a ratio near 1, one that is as strong between genes as within them, either because it ranks genes well (M-CAP, 0.93) or because it ranks variants within genes poorly (phyloP, 0.98, last of the 18 within genes). The main text compares how strongly overall enrichment correlates with each of the two components (Methods). This comparison also reflects their weights: the difference between the two correlations has the same sign as the difference between the standardized coefficients of a joint regression of overall enrichment on both components.

We then ranked the predictors on DDD (enrichment at the top 5%; Fig. 2a), ProteinGym (|Spearman $\rho$| averaged over assays; Extended Data Fig. 6) and balanced ClinVar (within-gene enrichment; Extended Data Fig. 7b), and counted the ranks each predictor gains on DDD relative to ProteinGym and to balanced ClinVar. ClinVar is used for the ratio because it takes no part in these comparisons; a ratio computed on DDD orders the predictors similarly (Spearman $\rho = 0.65$). Associations are Spearman correlations across predictors, with P values from 10,000 permutations and 95% confidence intervals from 10,000 bootstrap resamples of the predictors, ranks being recomputed among the predictors of each resample or subset. The P value given in the main text for the comparison with ProteinGym, $P = 4 \times 10^{-5}$, is smaller because it comes from the t approximation of the Spearman test.

#### 5.3 Results

Predictors with a higher ratio gained ranks on DDD relative to ProteinGym ($\rho = 0.81$, 95% CI 0.38–0.94, $P < 0.001$; Supplementary Fig. 11a). MPC (ratio 0.50) and M-CAP (0.93) gained 11 and 7 ranks, whereas MisFit-D (0.19), EVE (0.08) and CPT (0.19) lost 8, 6 and 5. The same pattern held relative to balanced ClinVar ($\rho = 0.66$, 95% CI 0.09–0.89, $P = 0.003$; Supplementary Fig. 11b).

The association is not driven by any single group of predictors. It remains after excluding SIFT, whose discrete, heavily tied scores make its top 5% select far more than 5% of the variants ($\rho = 0.83$, $P < 0.001$); MPC, whose training uses DDD-derived gene labels ($\rho = 0.74$, $P = 0.001$); the three predictors trained or tuned on ClinVar ($\rho = 0.68$, $P = 0.006$); and the six that incorporate genome-wide population constraint ($\rho = 0.69$, $P = 0.016$). One exception is phyloP, which ranks the same on DDD and ProteinGym: its high ratio reflects weak within-gene ability rather than strong between-gene ability. The ratio predicts the difference between the two benchmarks rather than performance on either alone: it is unrelated to DDD performance ($\rho = 0.07$) and associated with lower ProteinGym performance ($\rho = -0.61$).

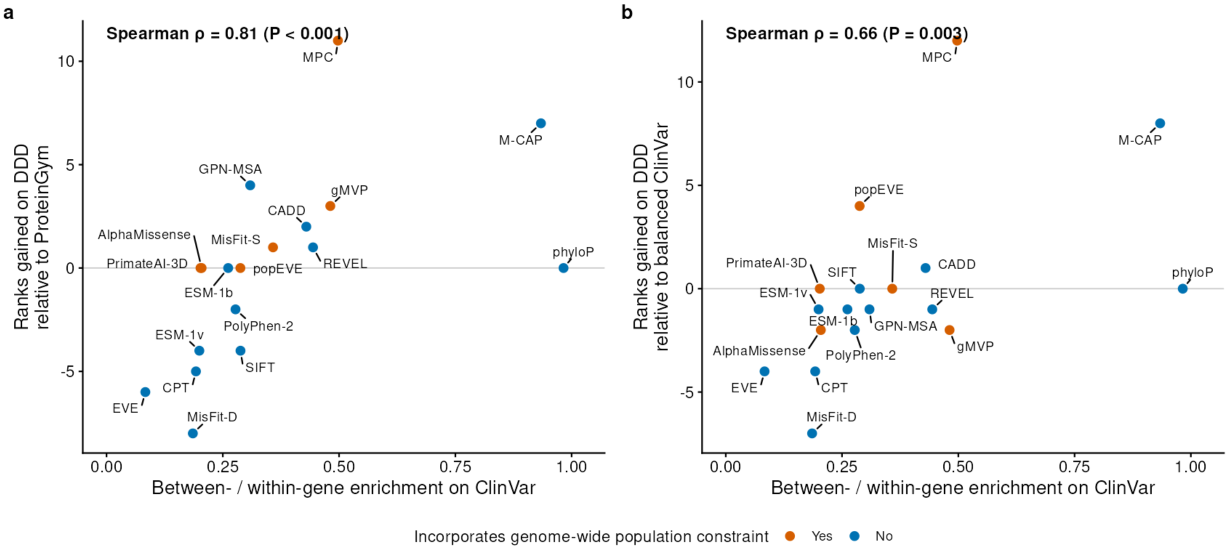


**Supplementary Figure 11 | A predictor’s balance of between- and within-gene ability predicts where it ranks best.** Ratio of each predictor’s between-gene enrichment (gene-mean score) to its within-gene enrichment (within-gene percentile) at the genome-wide top 5% of ClinVar, against the number of ranks it gains on DDD relative to ProteinGym (a) and to balanced ClinVar (b); positive values: higher on DDD. Orange, predictors incorporating genome-wide population constraint; blue, the others. Spearman correlations across the 18 predictors, with P values from 10,000 permutations.

#### 5.4 Limitations

The between-gene-only share of true positives (Fig. 3c) predicts rank gains less well than the ratio ($\rho = 0.58$ relative to ProteinGym, $P = 0.013$; $\rho = 0.29$ relative to balanced ClinVar, $P = 0.25$). This is expected, because the share describes where a predictor’s selected variants come from, not how strong each of its two abilities is. The test has two limitations. It rests on only 18 predictors. It also uses only datasets at the two ends of the between–within axis: full ClinVar is excluded because it rewards both abilities and is used to compute the ratio, and datasets with little signal at the top 5% are excluded as well.

### Supplementary Note 6 | gnomAD new: a sample-level split of gnomAD v4


Jeremy Guez, Ruchit Panchal, Julia Goodrich, Trisha Karani, Greg Rohlicek, Dinan H Elsyad, Hilary K Finucane, Konrad J Karczewski


#### 6.1 Overview

The gnomAD benchmark of the main text (Figs 4 and 5 and Extended Data Fig. 8) measures the depletion of rare missense variants in individuals whose data were unavailable when the evaluated predictors were developed. CHIVES is trained on the remaining individuals.

We considered two ways to define this held-out dataset from the 730,947 exomes of gnomAD v4[43]. The site-level definition excludes previously observed variants: a variant is counted only if it appears in gnomAD v4 but not in gnomAD v2[49] or UK Biobank[50]. The sample-level definition excludes previously sequenced individuals instead: gnomAD v4 is divided into two non-overlapping cohorts, and variants are counted separately in each.

We use the sample-level definition throughout the paper. This note describes both definitions, explains why the sample-level definition is preferable, details its computation and approximations, and compares their results.

#### 6.2 Definitions

We divided the 730,947 gnomAD v4 exomes into two non-overlapping cohorts:

- **Old cohort (500,200 individuals):** individuals also included in UK Biobank or gnomAD v2.
- **New cohort (230,747 individuals):** all remaining gnomAD v4 individuals.

A variant is considered observed in a cohort if at least one individual of that cohort carries a rare allele, so the same variant can be observed in both cohorts. The old cohort provides the training target for CHIVES and the other models in Fig. 5, while the new cohort serves as the benchmark. In the site-level definition, by contrast, only variants absent from both gnomAD v2 and UK Biobank can be observed in the benchmark, regardless of which gnomAD v4 individuals carry them.

#### 6.3 The site-level definition shifts the task

Under the site-level definition, a variant counts as observed in the benchmark only if it was absent from gnomAD v2 and UK Biobank. As a result, the observed variants of the benchmark are rarer and more strongly selected than those of the training data.

This creates a mismatch between training and evaluation. Rather than asking whether a variant is tolerated in humans, the benchmark asks whether it is tolerated but was missed by earlier resources. A model trained on the older data is therefore evaluated on a different task, and the performance of every method depends partly on how it ranks the variants that those earlier resources happened to capture.

The sample-level definition avoids this problem. Because the training and evaluation cohorts are separate sets of individuals, both measure the same quantity: the depletion of rare variation relative to mutational expectation.

#### 6.4 Computation

gnomAD v4 does not provide allele counts for the new cohort directly. However, it provides counts for all exomes ($AC_{v4}$, $AN_{v4}$) and for the non-UK Biobank subset ($AC_{nonUKB}$, $AN_{nonUKB}$; 314,392 individuals). gnomAD v2 also provides exome allele counts ($AC_{v2}$; 125,748 individuals), of whom 83,645 are retained in the gnomAD v4 non-UK Biobank subset. Because allele counts are additive across individuals, the counts of each cohort can be estimated by subtraction:

- $AC_{new} = \max(0, AC_{nonUKB} - \text{round}(AC_{v2} \times 83{,}645 / 125{,}748))$,
- $AC_{old} = AC_{v4} - AC_{new}$,
- $AN_{new} = AN_{nonUKB} \times 230{,}747 / 314{,}392$, $AN_{old} = AN_{v4} - AN_{new}$.

These calculations require two approximations. Because gnomAD v2 reports counts for all 125,748 exomes rather than only the 83,645 retained in gnomAD v4, we scale its counts by the fraction retained, which assumes that the retained individuals have the same allele frequencies as the full gnomAD v2 cohort. We also round the estimated allele counts to integers and set negative counts to zero: rounding introduces an error of at most half an allele per variant, and the floor at zero prevents negative estimates when the scaled gnomAD v2 count exceeds the non-UKB count. These approximations matter most for variants observed once or twice, where small differences determine whether a variant is classified as observed.

Recomputing the non-UKB counts with the same pipeline reproduces the official gnomAD v4 release for 100% of variants. Observed and expected counts are then calculated separately for each cohort, as described in the Methods.

These approximations matter only for variants that are also carried by gnomAD v2 individuals, and rounding matters mainly for singletons. When a variant has one non-UKB allele and at least one gnomAD v2 allele, the subtraction classifies it as unobserved in the new cohort, although its non-UKB allele belongs to a new-cohort individual with probability up to 0.33. This applies to 1.43 million of the 4.55 million non-UKB singletons; without rounding, 1.33 million of them would be classified as observed. Doubletons are less affected: 29,138 of the 1.26 million change status without rounding. The floor at zero applies to 45,864 variants and changes no status, because these variants are unobserved either way.

To test whether these approximations change the results, we recomputed the depletion of the top 5% of the 18 methods and CHIVES, with the expected counts unchanged, under three alternative definitions of observation in the new cohort: without rounding; subtracting the full gnomAD v2 count rather than the scaled one; and weighting each variant by its probability of being observed in the new cohort, assuming that each gnomAD v2 allele belongs to the retained individuals with probability 83,645/125,748 (66.5%). Depletion changed by at most 0.026 within genes and 0.024 genome-wide, and the ranking of methods was nearly unchanged (Spearman $\rho \geq 0.99$ for every alternative). CHIVES remained the best method, and AlphaMissense within genes and popEVE genome-wide remained the best published methods.

#### 6.5 Comparison of the two definitions

Across the 47.3 million variants scored by all methods, the sample-level definition produces stronger depletion among the top 5% of variants for 17 of the 18 methods, both within genes and genome-wide. The exception is CADD, whose depletion is slightly stronger under the site-level definition (0.172 versus 0.168 within genes and 0.287 versus 0.273 genome-wide). Mean depletion across methods increases from 0.247 to 0.281 within genes and from 0.363 to

0.408 genome-wide. Despite these differences, the two definitions rank methods almost identically (Spearman $\rho = 0.98$ within genes and 0.99 genome-wide), so the conclusions of Figs 4 and 5 hold under either definition. Expected counts were calculated with the same model under both definitions (Section 6.6), refitted on the synonymous variants of each benchmark and training set.

The sample-level definition has one limitation: the individuals of the two cohorts are sampled from the same populations, so the cohorts are not independent and share variants. The site-level definition removes these shared variants, and it does not change the conclusions. CHIVES remained the best method within genes (0.371 versus 0.346 for AlphaMissense; $P = 7 \times 10^{-31}$) and genome-wide (0.664 versus 0.601 for popEVE; $P = 1 \times 10^{-26}$). We also trained a second version of CHIVES on the site-level target, the variants of gnomAD v2 or UK Biobank, with the same inputs and settings. Its scores are highly correlated with those of CHIVES (Spearman $\rho = 0.93$ genome-wide; median $\rho = 0.92$ within genes), and its depletion under the site-level definition is similar (0.389 within genes and 0.668 genome-wide).

In the sample-level definition, 56.7% of the variants observed in the new cohort are also observed in the old cohort, whose data were available to several published predictors and are used to train CHIVES. This overlap could favor methods trained on allele-frequency information. However, for 16 of the 18 methods, the top-ranked variants are more depleted of variants shared between cohorts than of variants observed only in the new cohort (within-gene depletion, median 0.43 versus 0.18); the two exceptions, CADD and phyloP, do not use allele-frequency information. This pattern also holds for methods that do not use allele-frequency information, including ESM-1b (0.46 versus 0.15), CPT (0.49 versus 0.19) and EVE (0.34 versus 0.18), and for CHIVES (0.61 versus 0.21).

The overlap therefore makes the benchmark easier for all methods, including those that do not use allele-frequency information. This pattern does not rule out a smaller additional advantage for the methods trained on allele frequencies, but it shows that the overlap is not specific to them.

#### 6.6 Expected counts, uncertainty and the binary benchmark

The set of possible variants was restricted to sites with exome allele-number coverage above 19%, and PASS variants with a new-cohort allele frequency above 0.1% were excluded. Expected counts were calculated with the gnomAD constraint pipeline, using mutation rates from gnomAD v4.1.1[31], stratified by trinucleotide context, substitution type and methylation level. The expected count of each variant is the product of three terms, $E = p(\mu) \times \text{coverage correction} \times \text{regional rate}$, where $p(\mu)$ is the proportion of sites expected to be observed at mutation rate $\mu$. Each term was estimated as follows. Because the proportion of observed sites saturates at high mutation rates, $p(\mu)$ was modelled as a single exponential with a ceiling, $p(\mu) = 1 - c - c_0 \exp(-k\mu)$. It was fitted by binomial maximum likelihood over all mutational contexts together, separately for the autosomes and pseudoautosomal regions and for the non-pseudoautosomal region of chromosome X. Both $p(\mu)$ and the coverage correction were refitted on MANE Select synonymous variants[13] from the new cohort: $p(\mu)$ from sites with at least 90% allele-number coverage and the coverage correction from sites with 20–90% coverage. The regional mutation rate is taken from the gnomAD v4.1.3 constraint pipeline, which defines it for each mutational context in 1-kb windows; where it is undefined, including on chromosome X, it was set to 1.

We calculated 95% confidence intervals for depletion using the delta method, treating observed counts as Poisson and estimating standard errors clustered by gene. Pairwise differences in depletion between methods were assessed using two-sided z-tests on the difference in depletion estimates, with gene-clustered standard errors. Variants tied at the selection cutoff were assigned fractional weights so that exactly 5% of variants were selected, unlike the enrichment analyses, which include all variants tied at the cutoff.

To test whether within-gene and genome-wide depletion rank methods differently (Fig. 4a), we asked, for each of the 153 method pairs, whether the two measures order the pair in opposite directions. A reversal is significant only if both differences are significant, so its P value is the larger of the two two-sided z-test P values, computed with per-method standard errors. If the two measures ranked methods identically, any significant reversal would be a false positive; the smallest reversal P value multiplied by 153 (Bonferroni) is therefore a global P value ($P = 4 \times 10^{-37}$). It is driven by CPT and MPC, which the two measures order oppositely: 0.36 against 0.29 within genes, and 0.44 against 0.61 genome-wide. Methods incorporating genome-wide population constraint performed relatively better genome-wide: the difference between their genome-wide and within-gene depletion averaged 0.24 for these six methods, against 0.07 for the other 12 (exact two-sided Wilcoxon–Mann–Whitney test, $P = 4 \times 10^{-4}$).

The between-gene and within-gene fractions of genome-wide depletion (Fig. 4b) were compared with those of true positives in DDD and ClinVar (Fig. 3c and Extended Data Fig. 5e) across the 17 methods other than SIFT, whose heavily tied scores make its top 5% select far more than 5% of the variants (Section 5.3): Spearman $\rho = 0.91$ (DDD) and 0.85 (ClinVar) for the between-gene fraction, and 0.85 and 0.70 for the within-gene fraction. Across the 18 methods, genome-wide depletion correlates more strongly with the between-gene-only component than with the within-gene-only component (Spearman $\rho = 0.91$ against 0.54; difference 0.37, 95% CI 0.31–0.41). This difference was assessed with 10,000 Poisson bootstrap replicates of genes, with one weight per gene shared by all methods, the variants selected by each method held fixed and the background rate recomputed in each replicate (two-sided $P < 0.001$; no replicate gave a difference of the opposite sign). This test holds the 18 methods fixed; resampling the methods with replacement instead (20,000 replicates) gave a two-sided $P = 0.06$.

To compare gnomAD with the eight established datasets (Extended Data Fig. 8), we built a binary version in which variants unobserved in the new cohort are positives and observed variants are negatives. The multiverse ordination (Extended Data Fig. 8a) used chromosome 20 only (1.65 million variants). The head-to-head comparisons (Extended Data Fig. 8b) used the whole genome (69.4 million possible missense variants), comparing each pair of methods on the variants both score with Fisher’s exact tests. Rankings on chromosome 20 closely matched the genome-wide rankings (Spearman $\rho = 0.995$ for top-5% enrichment and 0.99 for Copeland ranks), as did those on the other autosomes ($\rho \geq 0.98$), but not those on chromosome X ($\rho = 0.41$).

Binary enrichment closely tracked depletion across methods (Pearson $r = 0.86$ within genes and 0.94 genome-wide; Extended Data Fig. 8c,d), and departures from this relationship followed the mutability of the selected variants. Methods whose top-ranked variants have low mutation rates, such as GPN-MSA (mean mutation rate 0.46 times the average), scored higher on the binary version than their depletion predicts, whereas CADD and phyloP, which favor highly mutable sites, scored lower. The deviation from the fitted line correlates with the log ratio of mutation rates ($r = -0.65$ within genes and $-0.77$ genome-wide). Because a variant can be unobserved simply because it is unlikely to arise, the binary version partly rewards predicting mutability rather than selection, which depletion removes through the expected counts.

### Supplementary Note 7 | Gene type shapes within-gene performance but not method ranking or feature informativeness


Emily Nason, Jeremy Guez, Greg Rohlicek, Dinan H Elsyad, Konrad J Karczewski, Hilary K Finucane


#### 7.1 Overview

Fig. 4 of the main text shows that methods that track residue features such as relative solvent accessibility (rSASA) prioritize variants better within genes, and that the informativeness of a feature is the same on gnomAD and on balanced ClinVar. These results average over all genes. Here we ask whether they hold across gene types, using the within-gene correlations between the 18 methods and the 44 residue features of Fig. 4 (Supplementary Tables 7 and 8).

We find that the residue features tracked by a method vary between genes in the same way for every method, along two main axes (Section 7.2). The first axis separates genes with a strong structural contrast, in which ordered regions alternate with disordered or exposed ones, from genes without such contrast (Section 7.3), and both axes match gene families (Section 7.4). Within-gene performance nearly doubles from genes without to genes with a strong structural contrast, but the ranking of methods and the informativeness of features are the same across gene types, whether defined by position along the axes or, for the ranking, by Gene Ontology term (Section 7.5). Gene type therefore changes how hard the within-gene task is, not the conclusions of the main text.

#### 7.2 Methods share the same axes of variation between genes

For each method and each of the 13,876 genes with at least 10 variants scored by all methods, we computed the Spearman correlation between the method's scores and each of the 44 features across the variants of the gene (Section 7.6). Averaging these correlations over genes reproduces the tracking values of Fig. 4 (Pearson $r = 1.00$ over the 792 method–feature pairs).

These correlations vary between genes in much the same way for every method. In the 7,793 genes in which every correlation is defined for every method, we split the variance of the gene × feature × method array into three parts: differences between genes, shared by all methods (71%); differences between methods that are the same in every gene (6%); and differences between methods that depend on the gene (23%). Consistent with this, a principal component analysis (PCA) of each method's gene × feature matrix gives nearly the same first two axes for every method. Their absolute cosine similarity to the axes of the consensus matrix, the correlations averaged over the 18 methods, is 0.89–1.00 for the first axis and 0.87–1.00 for the second (Supplementary Fig. 12a).

Part of this agreement reflects correlations among the residue features themselves rather than similarities in what the methods have learned: a random score, which tracks no feature, already gives similarities of 0.69 and 0.68 for the two axes, against 0.89–1.00 and 0.87–1.00 for the methods. phyloP and ESM-1v agree least with the consensus. Removing phyloP leaves the consensus axes unchanged (cosine similarity 1.00), so we keep all 18 methods.

#### 7.3 Two main axes: structural contrast and surface chemistry

The first axis of the consensus PCA (17% of the variance) contrasts ordered structure with disorder and exposure (Supplementary Fig. 12b). At one end are features of ordered regions: intra-chain hydrogen bonds and nonbonded interactions, AlphaFold confidence (pLDDT), helices and the molar mass of the reference residue. At the other end are features of disordered or exposed regions: loops and coils, UniProt regions, compositional bias, rSASA and MobiDB disorder. Structural features account for 57% of its squared loadings. Genes at the high end of this axis are those in which predicted deleteriousness follows the protein structure, typically because ordered domains alternate with disordered regions. The second axis (10.5%) contrasts protein stability with surface chemistry. At one end are FoldX $\Delta\Delta G$, hydrophobic reference residues and predicted binding pockets; at the other are rSASA, charged reference residues and change in hydropathy.

Both axes are robust to the treatment of missing correlations, to the choice of genes, features and methods, and to resampling of genes (absolute cosine similarity of at least 0.96; Section 7.7). Later axes, in contrast, depend on rare annotations: transmembrane and topological domains for the third, and signal peptides and disulfide bonds for the fourth. When the 15 rarest features are removed, their similarity falls to 0.90, 0.52 and 0.77 for the third to fifth axes, so we do not interpret them.

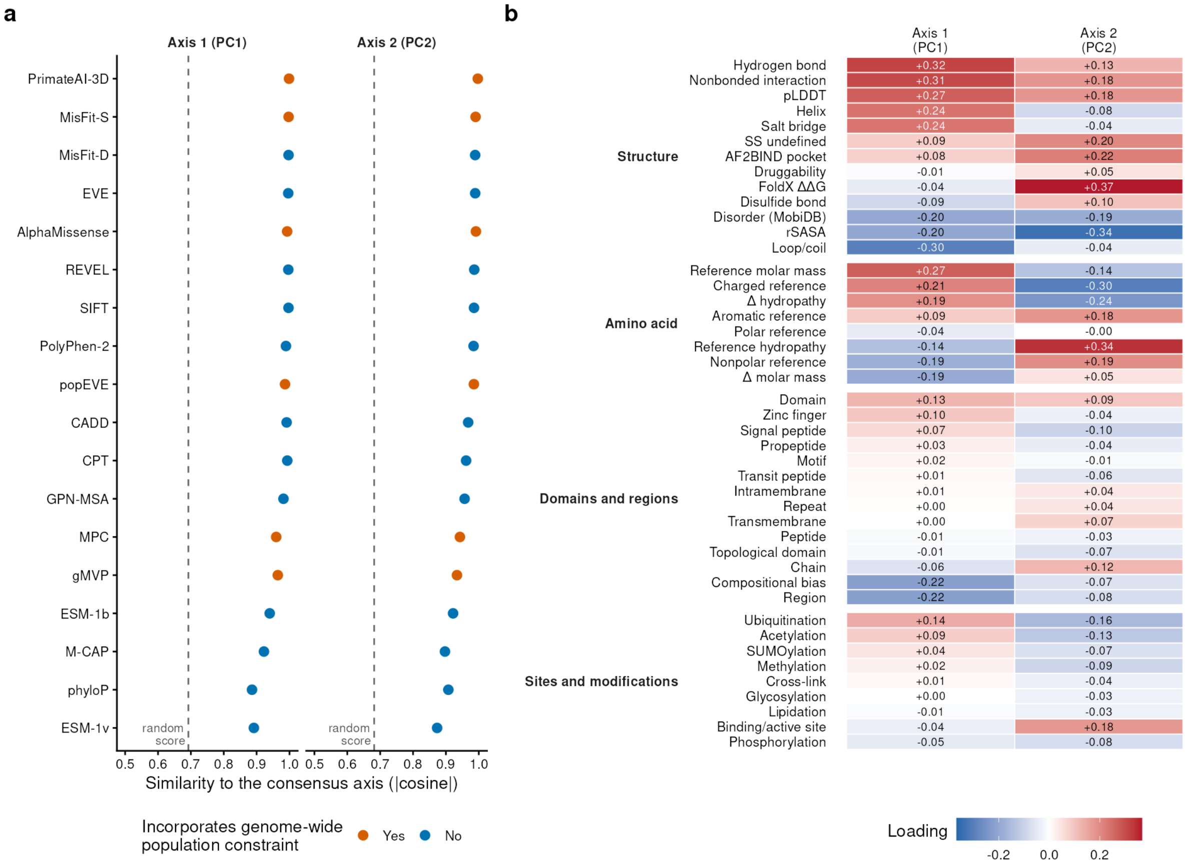


**Supplementary Figure 12 | Methods share the same main axes of variation between genes.** a, Absolute cosine similarity between the first (left) and second (right) principal axes of each method's gene × feature correlation matrix and those of the consensus matrix (correlations averaged over the 18 methods), after matching the axes with the Hungarian algorithm; dashed line, the same for a random score. Methods are colored by whether they incorporate genome-wide population constraint, as in Fig. 4a. b, Loadings of the 44 residue features on the first two consensus axes, grouped by family. 13,876 genes.

#### 7.4 The axes match gene families

We tested each Gene Ontology[51,52] (GO) Biological Process and Molecular Function term with at least 100 genes (151 terms) for a shift of its genes along each axis (rank-sum test, Bonferroni correction over 302 tests). Both axes correlate with gene-level properties: protein length, disorder, alignment depth, number of variants and constraint explain 36% and 24% of their variance. We therefore also tested the residual of each axis after regression on these properties.

After adjustment for these gene-level properties, 66 of the 151 GO terms (44%) remained significantly shifted along the first axis and 59 (39%) along the second, and 89 (59%) along at least one. Many shifts were large: 51 terms (34%) on the first axis and 44 (29%) on the second had an AUC below 0.4 or above 0.6, where 0.5 indicates no shift relative to the other genes.

The two axes separate gene families with different functions. Along the first axis, DNA-binding transcription factors and sequence-specific DNA-binding genes have the highest scores (adjusted AUC 0.73–0.79), and genes involved in cell adhesion, integrin binding, receptor–ligand activity and transmembrane signaling the lowest (0.14–0.29). Along the second axis, serine-type endopeptidases, proteolysis, growth factors and heparin-binding genes have the highest scores (0.69–0.83), and olfactory receptors, cell-adhesion genes and ribosomal proteins the lowest (0.14–0.27).

#### 7.5 Gene type changes the difficulty, not the conclusions

Within-gene performance changes strongly along the first axis. The within-gene gnomAD depletion of the top 5%, averaged over the 18 methods, rises from 0.21 in the lowest quintile of genes to 0.38 in the highest (1.79-fold; permutation $P = 0.002$), and every method follows the same trend (Supplementary Fig. 13a). Across GO terms, mean depletion ranges from 0.06 (olfactory receptor activity) to 0.48 (mRNA binding and RNA polymerase II transcription activators) and follows the position of the term on the first axis (Spearman $\rho = 0.74$; Supplementary Fig. 13c).

Despite these differences in absolute performance, the conclusions of the main text hold in every gene type. The ranking of methods is stable across the five quintiles of both axes (Spearman $\rho \geq 0.90$ between any two quintiles), and balanced ClinVar gives similar rankings in the lowest and highest quintiles of the first axis ($\rho = 0.92$). AlphaMissense ranks first in all ten quintiles (five per axis) and in 133 of the 151 GO terms, and among the top three in 98% of them; CPT ranks first in 13 terms.

Although the rankings are stable, methods differ in how much they gain along the first axis (method × quintile interaction, permutation $P = 0.002$): the weakest methods (phyloP, SIFT and M-CAP) gain least, and REVEL, gMVP and CPT most. The difference is mostly one of scale: every method gains by a similar factor (1.5–2.2-fold from the first to the last quintile), so methods with more within-gene signal, those that track structural features most closely, gain more in absolute terms.

The informativeness of the features of Fig. 4 is also the same in every gene type. In every quintile of the first axis, the correlation across methods between the tracking of a feature and depletion is 0.68–0.85 for rSASA, 0.69–0.85 for pLDDT, 0.80–0.91 for FoldX $\Delta\Delta G$ and 0.59–0.77 for change in hydropathy, against 0.79, 0.80, 0.86 and 0.74 over the 13,876 genes of this analysis.

The gradient reflects protein structure rather than amino-acid composition. The composition of reference residues changes little along the first axis (charged residues, 26–29%; aromatic residues, 7–9%) and explains 2% of the gene-to-gene variation in the depletion of the top 5%, against 6% for the first axis.

Structural features used alone as scores reproduce the gradient of the methods between the lowest and highest quintiles (rSASA from 0.10 to 0.29, pLDDT from 0.06 to 0.24 and FoldX $\Delta\Delta G$ from 0.20 to 0.37), whereas amino-acid features show small or inconsistent changes (change in hydropathy from 0.18 to 0.24, change in molar mass from 0.10 to 0.06; Supplementary Fig. 13b).

A measure that uses no method score, the standard deviation of pLDDT within the gene, also supports the role of structure: it correlates with the first axis ($\rho = 0.70$) and reproduces the gradient (mean depletion from 0.19 to 0.34 across its quintiles), with the same ranking of methods in its extreme quintiles ($\rho = 0.98$). The gradient is concentrated in genes with disordered regions: among the quarter of genes with the fewest residues of pLDDT below 50, depletion is about 0.20 whatever the position on the first axis, whereas among the most disordered quarter it rises from 0.23 to 0.43.

In summary, methods distinguish variants within genes best in genes in which a structured core contrasts with disordered or exposed regions, and worst in genes without such contrast, such as olfactory receptors and cell-adhesion proteins. Gene type changes the absolute level of performance, but not which methods perform best or which features help, which supports the genome-wide summaries of the main text.

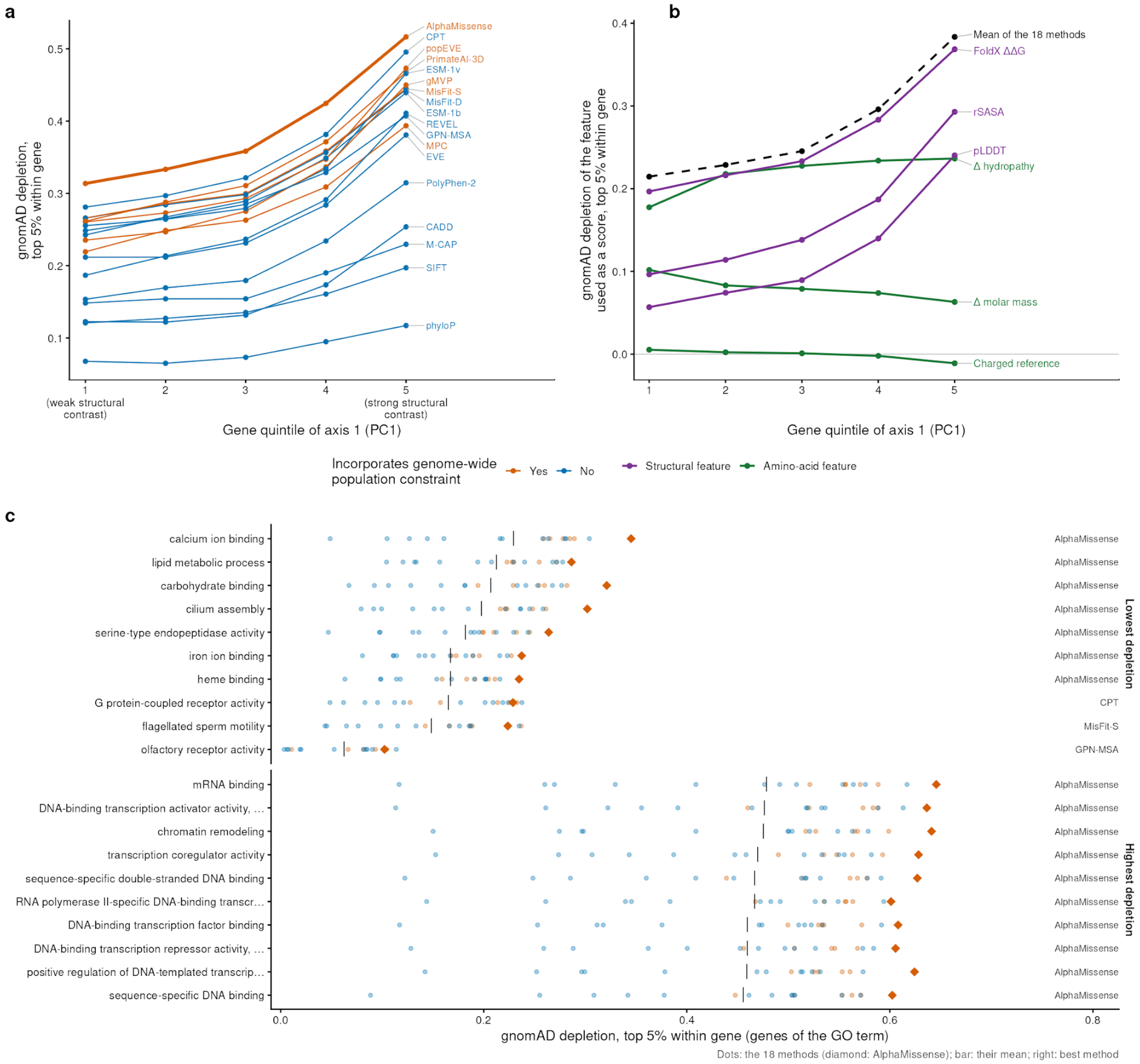



**Supplementary Figure 13 | Gene type changes within-gene performance but not the ranking of methods.** a, Within-gene gnomAD depletion of the top 5% of each method's scores in each quintile of genes along the first consensus axis (AlphaMissense in bold), colored as in Supplementary Fig. 12. b, The same for single residue features used as scores (structural, purple; amino-acid, green) and for the mean of the 18 methods (dashed). c, The ten GO terms (Biological Process and Molecular Function, at least 100 genes) with the lowest and the highest mean depletion: depletion of each method (dots; diamond, AlphaMissense), their mean (bar) and the best method (right).

#### 7.6 Methods

*Within-gene correlations.* We used the variants of the GeneticsGym data bundle (version 2026.12.1) scored by all 18 methods and with an expected count in the gnomAD new cohort, as in Fig. 4. For each gene with at least 10 such variants, we computed the Spearman correlation (average ranks for ties) between each method's scores and each of the 44 features of Fig. 4, over the variants with a value of the feature. A feature that is constant within a gene has no contrast to track and was given a correlation of 0. A correlation based on fewer than 10 variants (1.0% of the cells, mostly MobiDB scores missing for whole genes) was replaced by the mean of the feature over genes.

*PCA.* The consensus matrix (13,876 genes × 44 features, correlations averaged over the 18 methods) was standardized and decomposed by PCA (scikit-learn[53]). The same PCA was applied to the matrix of each method and to that of a uniformly random score, and their axes were matched to the first five consensus axes by the Hungarian algorithm[54] on absolute cosine similarity, among their first ten axes. The variance decomposition used the genes in which every correlation is defined for every method, after standardizing each feature.

*GO terms.* Annotations were obtained from UniProt[9] (Biological Process and Molecular Function, terms with at least 100 genes). For each term and axis, a closed-form rank-sum z-score[55] and the AUC compare the scores of its genes with those of all other genes; terms were called significant after Bonferroni correction over 302 tests ($|z| > 3.77$). The adjustment used the residuals of a linear regression of each axis on the proportion of disordered residues, the quartiles of protein length and of alignment depth (Neff), the fraction of residues with pLDDT below 50, the logarithm of the number of variants, the loss-of-function observed/expected upper bound fraction (LOEUF) and the logarithm of $s_{het}$ (the estimated selection coefficient against heterozygous loss-of-function variants), with missing values set to the median and indicated by missingness variables.

*Performance.* The within-gene gnomAD depletion of the top 5% (Methods of the main text) was computed in each quintile of genes by pooling observed and expected counts over its genes, and balanced ClinVar enrichment likewise. The gradient (difference of the mean depletion between the extreme quintiles) and the method × quintile interaction (mean squared residual of the two-way table) were compared with 500 random permutations of the quintile labels across genes. The informativeness of a feature in a quintile is the absolute Spearman correlation, across the 18 methods, between their tracking of the feature in the genes of the quintile and their depletion in the quintile. Features used alone as scores were oriented as in Fig. 4.

#### 7.7 Robustness

We tested whether the first two axes depend on the treatment of missing correlations, the choice of features or methods, or the sample of genes. In the method × gene × feature array, 42.5% of the cells correspond to a feature that is constant within the gene, mostly annotations absent from the gene (peptide, intramembrane, transit peptide, propeptide and lipidation in more than 95% of genes, zinc finger in 91%); because a constant feature has no variation within the gene for a method to track, a correlation of 0 is the correct value. Only 1.0% of the cells are undefined for other reasons.

The first two axes were stable in every sensitivity analysis (absolute cosine similarity to the original axes, first and second axis): 1.00 and 0.99 when undefined cells were set to 0 instead of the feature mean; 0.97 and 0.96 with only the 7,796 genes in which every correlation of the consensus matrix is defined; and 1.00 for both axes without the 15 features present in fewer than a quarter of the genes, with missingness indicators added as features, or without phyloP. Both similarities were 1.00 (after rounding) in 95 of 100 bootstrap samples of genes.

**Supplementary Table 7 |** The 44 residue and site features. Binary features are true when the residue of the variant carries the annotation; continuous features are taken at the residue or, for changes, between the reference and alternate amino acids.

| Family | Feature | Type | Source |
|---|---|---|---|
| Structure | pLDDT | Continuous | AlphaFold[56] |
| | Relative solvent accessibility (rSASA) | Continuous | Computed from AlphaFold structures[56] |
| | FoldX $\Delta\Delta G$ | Continuous | FoldX[57] (via InterPro[58]) |
| | Disorder (MobiDB) | Continuous | MobiDB[59] |
| | Druggability score | Continuous | Fpocket[60] (via G2P[61]) |
| | Helix, loop/coil, undefined secondary structure | Binary | DSSP[62] on AlphaFold (via G2P[61]) |
| | Intra-chain hydrogen bond, nonbonded interaction, salt bridge | Binary | AlphaFold interactions (via G2P[61]) |
| | Disulfide bond | Binary | UniProt (via G2P[61]) |
| | AF2BIND pocket (expanded by 15 Å) | Binary | AF2BIND[63] |
| Amino acid | Nonpolar, polar, charged, aromatic reference residue | Binary | Amino-acid classes |
| | Hydropathy and molar mass of the reference residue; change in hydropathy, change in molar mass | Continuous | Amino-acid properties (hydropathy scale of Kyte and Doolittle[64]) |
| Domains and regions | Domain, region, repeat, motif, zinc finger, compositional bias | Binary | UniProt (via G2P[61]) |
| | Transmembrane, intramembrane, topological domain | Binary | UniProt (via G2P[61]) |
| | Signal peptide, transit peptide, propeptide, peptide, chain | Binary | UniProt (via G2P[61]) |
| Sites and modifications | Binding or active site | Binary | UniProt (via G2P[61]) |
| | Acetylation, methylation, phosphorylation, SUMOylation, ubiquitination | Binary | PhosphoSitePlus[65] (via G2P[61]) |
| | Glycosylation, lipidation, cross-link | Binary | UniProt (via G2P[61]) |

**Supplementary Table 8 | Within-gene tracking of the 44 residue and site features by the 18 methods.** Provided as a separate spreadsheet. Tracking $T(m, f)$, the absolute value of the mean within-gene Spearman correlation between the scores of method $m$ and feature $f$

(Methods), the signed mean correlation and the number of genes in which it is defined, on the variants scored by all 18 methods.

### Supplementary Note 8 | CHIVES


Jeremy Guez, Dinan H Elsyad, Hilary K Finucane, Konrad J Karczewski


#### 8.1 Overview

CHIVES (Combined Human-variation Informed Variant Effect Score) is a missense deleteriousness score trained on population data rather than clinical labels, although some of its input predictors were trained on them (Section 8.10). It learns to predict how depleted each possible missense variant is in the human population, relative to a neutral mutational expectation, using seven residue-level features and scores from the 18 published predictors evaluated in the main text.

The model is trained on the old cohort (gnomAD v4 exomes of gnomAD v2 and UK Biobank participants) and evaluated on a separate cohort of individuals whose data were not used in training (Fig. 5; Supplementary Note 6).

#### 8.2 Training target

CHIVES is trained to predict how depleted each possible missense variant is in the human population. For each of approximately 80 million variants, we use two quantities.

**Observed (O):** whether the variant is observed in the old cohort. A variant counts as observed ($O = 1$) if it passes gnomAD quality filters and has an allele frequency of at most 0.1%; otherwise $O = 0$. Variants with an allele frequency above 0.1%, and sites with exome coverage of 19% or less, are excluded.

**Expected (E):** the probability of observing the variant under a neutral mutation model, accounting for its mutation rate and sequencing coverage.

E is calculated from the gnomAD v4.1.1 mutation rates[31,49], with the model of Supplementary Note 6.6 refitted on the old cohort. The model starts from the mutation rate of each variant's trinucleotide context, substitution type and methylation level. It then estimates the expected proportion of variants observed with a single exponential with a ceiling fitted to synonymous variants, separately for different chromosome regions, adjusts for sequencing coverage, and finally multiplies by the regional mutation rate. The mutation-rate model is fitted on MANE Select synonymous sites with at least 90% coverage, and the coverage correction on synonymous sites with 20–90% coverage.

CHIVES learns to predict the observed-to-expected ratio (O/E) with a Poisson loss, each variant weighted by E. This is equivalent to a Poisson regression on the observed count with log(E) as an offset. A lower predicted O/E indicates stronger depletion of variation and therefore stronger negative selection. The CHIVES score is this predicted O/E, lower scores indicating greater predicted deleteriousness; it was negated in all analyses so that, as for the other predictors, the top-ranked variants are the most deleterious.

Training uses only population variant counts, without ClinVar, HGMD or case–control labels. However, some of the published predictors used as inputs were themselves trained on clinical labels, so CHIVES may indirectly inherit information from these labels (Section 8.10 discusses this possible circularity and the benchmarks that avoid it).

#### 8.3 Inputs

CHIVES uses seven residue-level features and the scores of 18 published predictors:

- **Structural residue features (3):** relative solvent accessibility, FoldX $\Delta\Delta G$ and AlphaFold pLDDT[56,57].
- **Amino acid residue features (4):** change in hydropathy, change in molar mass, reference residue hydropathy and reference residue molar mass.
- **Published variant effect predictors (18):** AlphaMissense, CADD, CPT, ESM-1b, ESM-1v, EVE, gMVP, GPN-MSA, M-CAP, MisFit-D, MisFit-S, MPC, PrimateAI-3D, phyloP, PolyPhen-2, popEVE, REVEL and SIFT.

CHIVES does not use gene-level loss-of-function constraint[49]; LOEUF (gnomAD v2.1.1) is included only in the Features + LOEUF comparison model.

#### 8.4 Model

CHIVES is a gradient-boosted tree model that predicts the O/E ratio of each variant from the inputs listed above. Its algorithm, settings and training data are summarized below, together with a gene-held-out version in which no variant is scored by a model trained on its own gene.

- **Algorithm:** histogram-based gradient boosting[53] (HistGradientBoostingRegressor in scikit-learn) with Poisson loss.
- **Model settings:** 60 boosting iterations, a learning rate of 0.1, a maximum of 31 leaves per tree, no L2 regularization or early stopping, all features available at each split and a random seed of 2.
- **Training data:** a random sample of up to 10 million variants.
- **Gene-held-out version:** genes are randomly divided into three folds, and each variant is scored by a model trained on the other two folds, so that its gene is never seen in training.

ClinVar pathogenic variants are disproportionately absent from the training population ($O = 0$), so a model evaluated on genes it was trained on could benefit from memorizing these variants rather than learning patterns that generalize to unseen genes. The gene-held-out version avoids this, because no variant is scored by a model trained on its gene.

#### 8.5 Performance

We evaluated CHIVES and the published predictors on the new cohort, restricting comparisons to the 47.3 million variants scored by all methods with an expected count in that cohort. Performance was measured by the depletion of the top 5% of variants, $D = 1 - (O/E)/\rho$, where $\rho$ is the O/E ratio of all these variants. CHIVES achieved the strongest depletion within genes (0.437, 95% CI 0.430–0.444) and genome-wide (0.750, 95% CI 0.746–0.754), ahead of the best published predictors, AlphaMissense within genes (0.397; $P = 5 \times 10^{-113}$) and popEVE genome-wide (0.667; $P = 2 \times 10^{-80}$). The comparison models reached 0.348 within genes and 0.343 genome-wide with the residue features only, and 0.376 and 0.581 with the features and gene-level LoF constraint.

We then evaluated CHIVES on six independent disease cohorts, three de novo (DDD, CHD and ASD) and three case–control (SCHEMA, Epi25 and ASC), using the enrichment (positive likelihood ratio) of their case variants among the top 5% of scores genome-wide, and on balanced ClinVar, using the top 5% of scores within each gene because its genes contribute equal numbers of pathogenic and benign variants (Supplementary Table 9). CHIVES outperformed or was on par with the best published predictor in all six cohorts: its enrichment was the highest in each of them, significantly so in SCHEMA ($P < 0.0001$), Epi25 ($P = 0.0008$) and DDD ($P = 0.03$), but not in ASC ($P = 0.31$), ASD ($P = 0.34$) or CHD ($P = 0.56$; two-sided P values, paired bootstrap over genes; Supplementary Table 9).

The controls of SCHEMA and Epi25, however, are more often present in gnomAD v2 and in the old cohort than their cases, which favors methods trained on population data, and CHIVES in particular (Supplementary Note 3.3). On the variants of these two cohorts not observed in the old cohort, CHIVES remained ahead in SCHEMA (1.22 against 1.13 for MisFit-S; $P < 0.0001$) and tied for first in Epi25 with MisFit-S (1.08 each; $P = 0.93$). In a fixed-effect meta-analysis of the six cohorts, the enrichment of CHIVES was 7.5% higher than that of the best published predictor ($P = 1 \times 10^{-11}$), but SCHEMA and Epi25 carry 92% of its weight; with these filtered versions of SCHEMA and Epi25, the gain is 4.7% (95% CI 1.8–7.6%; $P = 0.001$); over the three de novo cohorts alone, the gain is 18% ($P = 0.02$).

On balanced ClinVar, CHIVES ranked second, on par with CPT (72.7 versus 76.9), a difference that is not significant (two-sided $P = 0.69$, paired bootstrap over genes). Because balanced ClinVar is drawn at random within each gene (Methods of the main text), we redrew it with 21 random seeds on the variants scored by all methods: CHIVES ranked second in 11 draws, first in 5 and third in 5, CPT was ahead of CHIVES in 16 draws, and no difference between CHIVES and CPT or AlphaMissense was significant in any draw ($P \geq 0.07$).

On fine-mapped GWAS, whose variants are common and whose top 5% is taken over the variants of the dataset (Supplementary Note 3.2), CHIVES ranked eighth of 19 methods, although not significantly below the best, REVEL (2.16 against 2.63; $P = 0.11$). Training on gnomAD depletion rewards strongly selected variants, which are too rare to be detected by association, and the methods that incorporate genome-wide population constraint likewise lose their advantage on this dataset (main text, Fig. 2f).

The difference in within-gene balanced ClinVar enrichment between CHIVES and CPT was tested on the variants scored by all methods: genes were resampled with replacement 10,000 times, and the two-sided P value was obtained from the bootstrap distribution of the log ratio of the two enrichments.

**Supplementary Table 9 | Performance of CHIVES and of the best published predictor.** gnomAD new cohort: depletion of the top 5% of variants, within genes or genome-wide, with the 95% confidence interval for CHIVES. Other datasets: enrichment (positive likelihood ratio) at the top 5% of scores, genome-wide except for balanced ClinVar (within genes). Best published predictor: highest value among the 18 published predictors. Significant: whether CHIVES and the best published predictor differ at $P < 0.05$, with the two-sided P value (delta method clustered by gene for gnomAD; paired bootstrap over genes, 10,000 replicates, for the other datasets).

| Dataset | Type | CHIVES | Best published predictor | Predictor | Significant (P) |
| --- | --- | --- | --- | --- | --- |
| gnomAD new cohort, within genes | Population | 0.437 (0.430–0.444) | 0.397 | AlphaMissense | Yes (<0.0001) |
| gnomAD new cohort, genome-wide | Population | 0.750 (0.746–0.754) | 0.667 | popEVE | Yes (<0.0001) |
| DDD | De novo | 5.62 | 4.42 | MPC | Yes (0.03) |
| CHD | De novo | 2.20 | 1.99 | MPC | No (0.56) |
| ASD | De novo | 2.53 | 2.26 | MPC | No (0.34) |
| SCHEMA | Case–control | 1.51 | 1.39 | MPC | Yes (<0.0001) |
| Epi25 | Case–control | 1.24 | 1.17 | MPC | Yes (0.0008) |
| ASC | Case–control | 1.22 | 1.17 | popEVE | No (0.31) |
| Balanced ClinVar (within genes) | Clinical | 72.7 | 76.9 | CPT | No (0.69) |

#### 8.6 Other score thresholds and metrics

Fig. 5 evaluates the models on the top 5% of scores. Supplementary Fig. 14 repeats it at the top 10%, with the same models; only the selection threshold changes, and the leave-one-method-out analysis is rerun. The conclusions hold. Comparisons are tested as in Supplementary Table 9 (two-sided P values). On gnomAD, CHIVES remains the best method within genes (0.397 against 0.355 for AlphaMissense) and genome-wide (0.644 against 0.533 for popEVE; both $P < 0.0001$). In the other datasets, CHIVES outperforms or is on par with the best published method. Its enrichment is significantly higher in DDD (3.30 against 2.72 for AlphaMissense; $P = 0.007$), SCHEMA (1.32 against 1.26 for MPC; $P < 0.0001$), Epi25 (1.13 against 1.11 for MPC; $P = 0.048$) and ASC (1.19 against 1.09 for popEVE; $P = 0.0008$), and higher but not significantly in ASD (1.82 against 1.60 for AlphaMissense; $P = 0.09$). In CHD and on within-gene balanced ClinVar, CHIVES is on par with AlphaMissense, which is ahead but not significantly (1.77 against 1.70 in CHD, $P = 0.70$; 44.6 against 38.8 on balanced ClinVar, $P = 0.15$). In the leave-one-method-out analysis, removing AlphaMissense, GPN-MSA or MPC produces the largest decreases in within-gene depletion (0.012, 0.009 and 0.006), and removing any other method changes it by at most 0.003, against 0.002 between training seeds of the complete model.

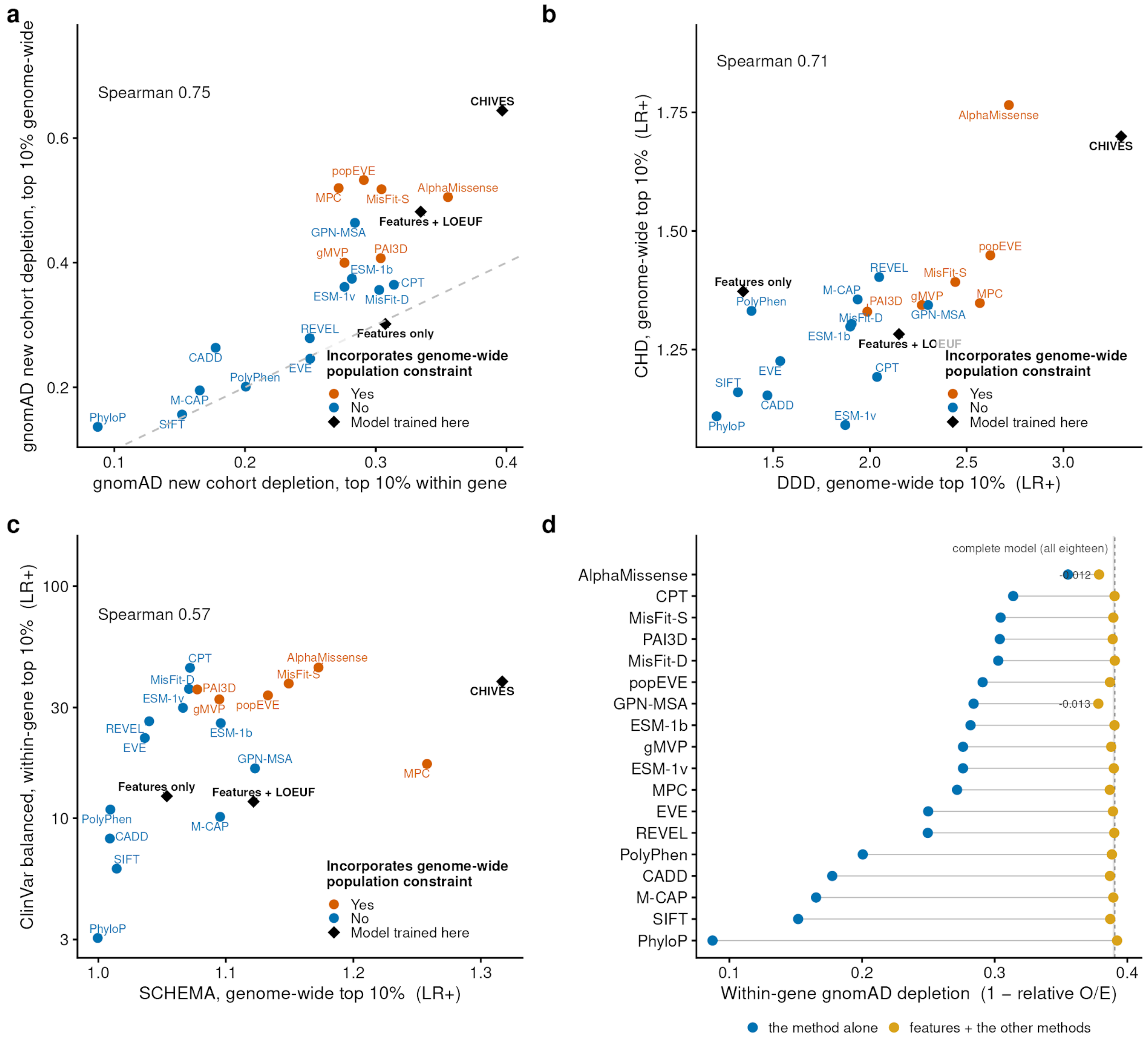


**Supplementary Figure 14 | Fig. 5 at the top 10% of scores.** As Fig. 5a–c, with the top 10% of scores instead of the top 5%. a, Depletion among the top 10% within genes and genome-wide.

b, Enrichment at the genome-wide top 10% in DDD and CHD. c, Enrichment at the genome-wide top 10% in SCHEMA and at the within-gene top 10% in balanced ClinVar (log scale). d, Leave-one-method-out analysis of CHIVES, within-gene depletion of the top 10%. The models are those of Fig. 5. Spearman $\rho$ is shown in a–c. All panels are restricted to variants scored by all 18 methods (inner merge).

Supplementary Fig. 15 repeats Fig. 5 at the top 1%, with the same models, and the conclusions again hold. On gnomAD, CHIVES remains the best method within genes (0.495 against 0.457 for AlphaMissense) and genome-wide (0.874 against 0.849 for popEVE; both $P < 0.0001$). In the six disease cohorts, CHIVES outperforms or is on par with the best published method: its enrichment is the highest in five of them, significantly so in SCHEMA (1.98 against 1.74 for MPC; $P = 0.02$), and not significantly in Epi25 (1.72 against 1.55 for popEVE; $P = 0.05$), DDD (13.0 against 12.5 for popEVE; $P = 0.89$), CHD (3.72 against 2.63 for MisFit-S; $P = 0.27$) and ASC (2.16 against 1.95 for popEVE; $P = 0.44$); in ASD, popEVE is ahead, but not significantly (4.31 against 4.19; $P = 0.92$). On within-gene balanced ClinVar, CHIVES is on par with the best published methods: it is ahead of AlphaMissense (205 against 151; $P = 0.53$), MisFit-S (148; $P = 0.62$) and CPT (126; $P = 0.46$), but not significantly, as the enrichments of the leading methods rest on 4 to 8 benign variants each at this threshold (Section 4.4.2). In the leave-one-method-out analysis, removing GPN-MSA produces the largest decrease in within-gene depletion (0.014), removing any other method decreases it by at most 0.008, and no removal increases it by more than 0.001, against 0.003 between training seeds of the complete model.

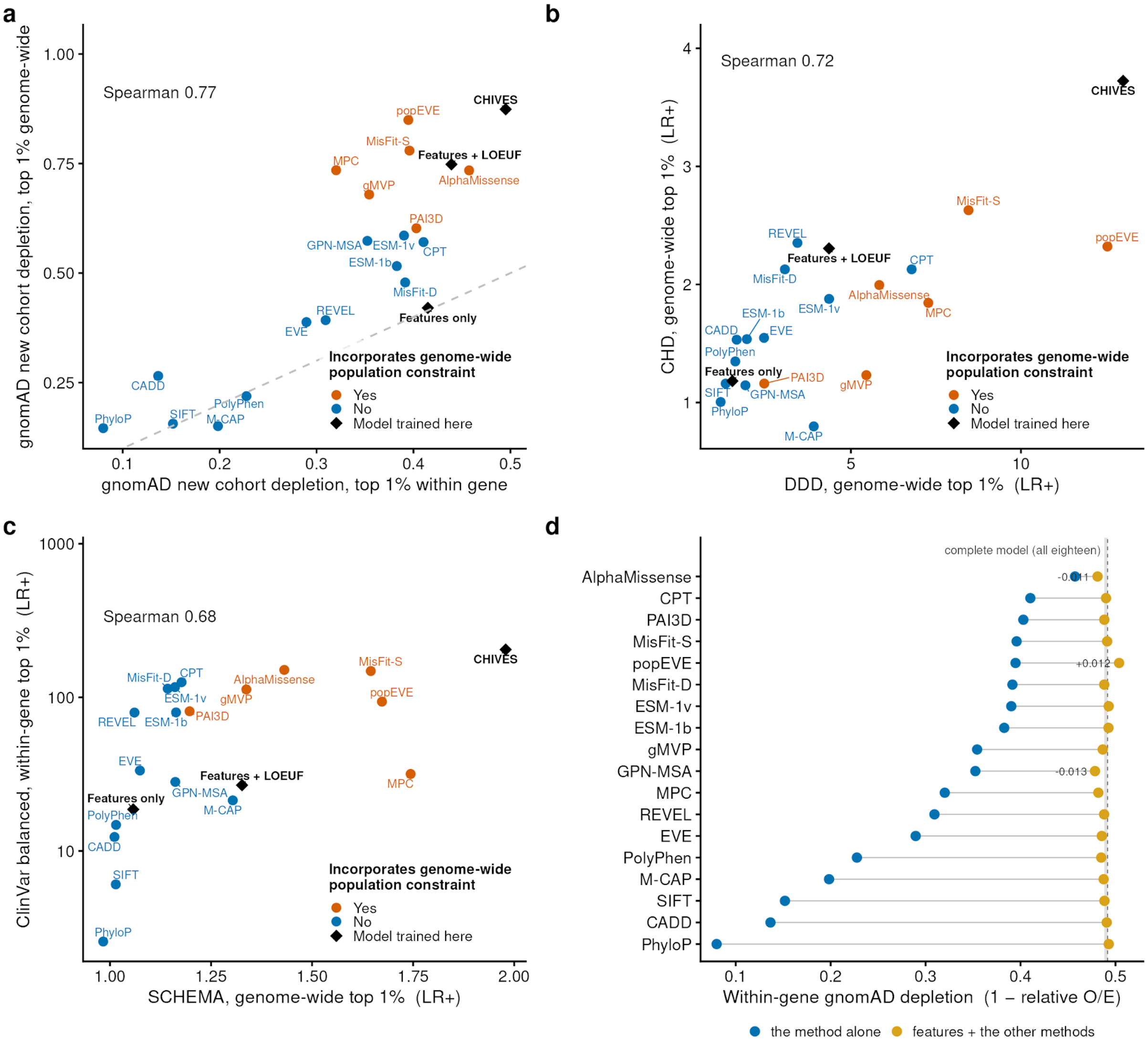


**Supplementary Figure 15 | Fig. 5 at the top 1% of scores.** As Fig. 5a–c, with the top 1% of scores instead of the top 5%. a, Depletion among the top 1% within genes and genome-wide. b, Enrichment at the genome-wide top 1% in DDD and CHD. c, Enrichment at the genome-wide top 1% in SCHEMA and at the within-gene top 1% in balanced ClinVar (log scale). d, Leave-one-method-out analysis of CHIVES, within-gene depletion of the top 1%. The models are those of Fig. 5. Spearman $\rho$ is shown in a–c. All panels are restricted to variants scored by all 18 methods (inner merge).

We also compared CHIVES with the 18 published methods by AUROC, AUPRC and partial AUROC (false-positive rate $\leq 0.05$), on the variants scored by all 19 (inner merge), against the best other method for each metric with the paired bootstrap of genes of Supplementary Table 9 (Supplementary Table 10). With the metrics that focus on the top of the ranking, CHIVES remains first or close to it in the *de novo* and case–control cohorts: it is first by partial AUROC in all six (significantly in DDD, ASC and SCHEMA) and first by AUPRC in four of them (second in ASD and sixth in CHD, not significantly different from the leader). By AUROC, in contrast, it is first in ASC, SCHEMA and Epi25 but ninth in DDD, 16th in ASD and last in CHD, significantly behind gMVP or popEVE. CHIVES therefore concentrates its advantage among the highest-scoring variants, those selected for prioritization, and ranks the bulk of variants less well than several published methods.

In the other datasets, CHIVES is first by all four metrics on gnomAD ($P < 0.0001$). On original ClinVar, it leads by enrichment (176 against 143 for AlphaMissense; $P = 0.04$) but ranks 15th, 10th and 5th by AUROC, AUPRC and partial AUROC, behind REVEL. In fine-mapped GWAS, it ranks 8th to 17th by the four metrics, consistent with its training on the depletion of strongly selected variants (Supplementary Note 8.5).

**Supplementary Table 10 | Rank of CHIVES among 19 methods by four performance metrics.** Inner merge (variants scored by CHIVES and the 18 published methods). Enrichment at the top 5% of scores, genome-wide (within the dataset for fine-mapped GWAS); partial AUROC up to a false-positive rate of 0.05. In parentheses, the best other method (the second-ranked when CHIVES is first) and the two-sided P value of the difference (paired bootstrap of genes, 10,000 replicates). ClinVar: original version. gnomAD: binary version on chromosome 20 (Supplementary Note 6.6).

| Dataset | Enrichment | AUROC | AUPRC | Partial AUROC |
| --- | --- | --- | --- | --- |
| DDD | 1 (MPC; $P = 0.03$) | 9 (gMVP; $P = 0.03$) | 1 (popEVE; $P = 0.69$) | 1 (popEVE; $P < 0.0001$) |
| ASD | 1 (MPC; $P = 0.34$) | 16 (gMVP; $P = 0.04$) | 2 (MisFit-S; $P = 0.82$) | 1 (MisFit-S; $P = 0.26$) |
| CHD | 1 (MPC; $P = 0.56$) | 19 (popEVE; $P = 0.0002$) | 6 (AlphaMissense; $P = 0.18$) | 1 (AlphaMissense; $P = 0.49$) |
| ASC | 1 (popEVE; $P = 0.30$) | 1 (AlphaMissense; $P = 0.94$) | 1 (popEVE; $P = 0.22$) | 1 (popEVE; $P = 0.009$) |
| SCHEMA | 1 (MPC; $P < 0.0001$) | 1 (MPC; $P < 0.0001$) | 1 (MPC; $P < 0.0001$) | 1 (MPC; $P = 0.003$) |
| Epi25 | 1 (MPC; $P = 0.003$) | 1 (GPN-MSA; $P = 0.53$) | 1 (MPC; $P < 0.0001$) | 1 (MPC; $P = 0.44$) |
| ClinVar | 1 (AlphaMissense; $P = 0.04$) | 15 (REVEL; $P < 0.0001$) | 10 (REVEL; $P < 0.0001$) | 5 (REVEL; $P < 0.0001$) |
| Fine-mapped GWAS | 8 (REVEL; $P = 0.12$) | 17 (gMVP; $P < 0.0001$) | 14 (gMVP; $P < 0.0001$) | 10 (AlphaMissense; $P = 0.008$) |

| | | | | |
|---|---|---|---|---|
| gnomAD (chr20) | 1 (popEVE; $P < 0.0001$) | 1 (GPN-MSA; $P < 0.0001$) | 1 (GPN-MSA; $P < 0.0001$) | 1 (GPN-MSA; $P < 0.0001$) |

#### 8.7 Contribution of individual predictors

To understand what drives the performance of CHIVES, we examined how much each published predictor contributes to the model.

To group the inputs (Fig. 5d), we computed Spearman correlations between the 18 methods, CHIVES and the seven residue features on 3 million variants sampled among those scored by all of them, and clustered them by average linkage on $1 - |\rho|$; cluster stability was assessed by resampling genes with replacement 200 times. The eight groups of Fig. 5d were not obtained by cutting the tree at a fixed height: each is a complete branch of the tree whose members share a source of information (CHIVES itself falls in the branch of human population constraint), and phyloP, which belongs to none of these branches, forms a group alone. We refitted CHIVES leaving out each group in turn, each of the 18 methods and seven residue features alone, all residue features, and the four methods trained on clinical variants, with the training settings of the complete model (Fig. 5e and Extended Data Fig. 10). Each refit was compared with CHIVES on the same variants: gnomAD depletion by the delta method with standard errors clustered on genes; enrichments by resampling genes 10,000 times, with the two-sided P value and 95% interval from the bootstrap distribution of the log ratio.

In the leave-one-method-out analysis (Fig. 5e and Extended Data Fig. 10a), removing any individual published predictor has little effect on within-gene depletion. The largest decreases follow the removal of AlphaMissense (0.011, 2.5%), GPN-MSA (0.009, 2.0%) and MPC (0.006, 1.5%); removing any other predictor changes it by at most 0.003. For comparison, depletion varies by 0.002 across three refits with different random seeds.

The published predictors therefore provide largely overlapping information once combined.

#### 8.8 Calibration of CHIVES for clinical variant classification

We calibrated CHIVES scores to determine whether they could support the PP3 (pathogenic) and BP4 (benign) computational evidence criteria of the ACMG/AMP guidelines[37]. We followed the ClinGen procedure developed by Pejaver et al.[38], previously applied to REVEL and other predictors. The CHIVES score is the predicted observed-to-expected (O/E) ratio, with lower scores indicating greater predicted deleteriousness. For variants assigned to multiple genes, we used the lowest score.

**Calibration data:** We selected ClinVar missense variants classified as pathogenic/likely pathogenic (P/LP) or benign/likely benign (B/LB), requiring at least one review star, a gnomAD allele frequency below 1%, and membership in a gene with at least one P/LP missense variant (Section 4.9). The September 2026 release contained 62,939 P/LP and 87,800 B/LB variants scored by CHIVES. We also analyzed the December 2019 release (18,439 P/LP and 18,846 B/LB variants) to compare our results with the published ClinGen calibrations.

**Calibration procedure:** For each CHIVES score, we estimated the probability of pathogenicity using nearby ClinVar variants. The score window was expanded until it contained at least 100 ClinVar variants and 3% of the rare gnomAD variants from the same genes. We reweighted the B/LB variants to reflect a prior pathogenicity probability of 4.41%.

We then identified score thresholds corresponding to the ACMG/AMP evidence strengths. The target likelihood ratios were 2.41, 5.79, 33.5 and 1,124 for Supporting, Moderate, Strong and Very Strong pathogenic evidence, respectively, and their inverses for benign evidence. To account for uncertainty, we used 1,000 bootstrap samples. PP3 thresholds required the one-sided 95% lower confidence bound of the estimated pathogenicity probability to remain above the target probability for that evidence strength; BP4 thresholds were defined analogously using the upper confidence bound.

**Implementation check:** To verify our implementation, we recalibrated REVEL using the December 2019 ClinVar release. Our PP3 thresholds closely matched those reported by Pejaver et al.[38]: 0.687, 0.788 and 0.928 for Supporting, Moderate and Strong evidence, compared with their published thresholds of 0.644, 0.773 and 0.932. Our BP4 thresholds were less stringent (0.396, 0.269 and 0.042 versus 0.290, 0.183 and 0.016), potentially because we did not exclude variants used to train the predictors.

**CHIVES calibration results:** CHIVES reached Strong evidence for pathogenicity (PP3) and Moderate evidence for benignity (BP4; Supplementary Table 11). Using the September 2026 release, 22% of P/LP variants reached Strong PP3 evidence (CHIVES score ≤ 0.305), and 45% reached at least Moderate evidence. Only 0.2% and 1.9% of B/LB variants, respectively, reached those thresholds. For benign evidence, 65% of B/LB variants reached Supporting BP4 and 10% reached Moderate BP4. No CHIVES score reached Very Strong PP3 or Strong BP4 evidence, as the estimated probability of pathogenicity remained above approximately 0.5% even at the highest scores.

The Supporting and Moderate PP3 thresholds were similar when calibrated using the December 2019 release (0.731 and 0.644, against 0.754 and 0.599), whereas the Strong threshold was less stringent (0.387 against 0.305). REVEL provided evidence for a larger proportion of ClinVar variants when calibrated using the same procedure, reaching Strong PP3 for 43% of P/LP variants and Strong BP4 for 20% of B/LB variants. This is consistent with REVEL's training on clinical labels and the potential influence of computational predictors on ClinVar classifications (Section 4.8).

**Robustness checks:** We performed two analyses to assess whether the calibrated thresholds retained their evidence strengths.

First, we calibrated thresholds using the January 2024 ClinVar release and evaluated them on variants first classified afterward (20,783 P/LP and 37,795 B/LB). Every evidence interval exceeded its target likelihood ratio. For example, Strong PP3 evidence achieved a likelihood ratio of 90.9 (95% CI 74.5–113.0), exceeding the target of 33.5.

Second, we tested sensitivity to the choice of benign controls by replacing ClinVar B/LB variants with rare gnomAD variants from the same genes, assuming a pathogenic fraction of 4.41% (Section 4.9). The Strong PP3 and BP4 intervals retained their evidence strengths, while Moderate PP3 remained close to its target (5.0 versus 5.79). However, Supporting PP3 fell below its target (1.5 versus 2.41; 1.8 for REVEL). This analysis is not fully independent for CHIVES, because CHIVES was trained to predict depletion in gnomAD, making the population-based controls particularly favorable to its training objective.

**Limitations:** These thresholds remain subject to the biases of ClinVar-based calibration discussed in Section 4.9. Furthermore, although CHIVES is trained without clinical labels, some of its input predictors were trained on them (Section 8.10). The thresholds should therefore be validated using independent clinical data before being applied to variant classification.

**Supplementary Table 11 | Calibration of CHIVES for the PP3 and BP4 criteria.** Required LR: likelihood ratio of the evidence strength[46] (its inverse for BP4). Thresholds: CHIVES score (predicted O/E) from the September 2026 and December 2019 ClinVar releases. P/LP and B/LB: percentage of the 2026 calibration variants that reach at least this strength. New variants: likelihood ratio (95% bootstrap confidence interval) of each evidence interval, defined between consecutive thresholds calibrated on the January 2024 ClinVar release, among the variants first classified after January 2024. Population reference: likelihood ratio of the interval with the 2026 thresholds when B/LB variants are replaced by rare gnomAD variants of the same genes, assuming that 4.41% of them are pathogenic (range for 2–10%); this reference is not independent of the training of CHIVES. Not reached: no score reaches this strength.

| Evidence | Required LR | Threshold (2026) | Threshold (2019) | P/LP / B/LB (%) | New variants, LR (95% CI) | Population reference, LR |
| --- | --- | --- | --- | --- | --- | --- |
| PP3 Very Strong | 1,124 | Not reached | Not reached | – | – | – |
| PP3 Strong | 33.5 | ≤ 0.305 | ≤ 0.387 | 22.0 / 0.2 | 90.9 (74.5–113.0) | ≥ 55 |
| PP3 Moderate | 5.79 | ≤ 0.599 | ≤ 0.644 | 45.5 / 1.9 | 12.3 (11.4–13.3) | 5.02 (4.56–6.68) |
| PP3 Supporting | 2.41 | ≤ 0.754 | ≤ 0.731 | 58.7 / 5.4 | 3.77 (3.54–4.04) | 1.51 (1.49–1.56) |
| BP4 Supporting | 0.416 | ≥ 0.948 | ≥ 1.055 | 16.4 / 64.7 | 0.268 (0.259–0.276) | 0.368 (0.354–0.374) |
| BP4 Moderate | 0.173 | ≥ 1.152 | ≥ 1.318 | 1.2 / 10.5 | 0.087 (0.074–0.102) | 0.143 (0.136–0.146) |
| BP4 Strong | 0.030 | Not reached | Not reached | – | – | – |

#### 8.9 Released model

Five inputs of CHIVES, the predictors CADD, M-CAP, PrimateAI-3D and REVEL and the residue feature FoldX $\Delta\Delta G$, are distributed under terms that restrict their redistribution or reuse (Supplementary Table 12), and are left out of the open data bundle (Code and data availability of the main text). We therefore trained a second model without them, on the 14 other published predictors and the six other residue features, and it is the scores of this model that we release. It is trained as CHIVES (Sections 8.2 and 8.4), with the same target, algorithm, settings and random seed, so that the two models differ only in their inputs. In this section, CHIVES refers to the model analyzed in the main text and in Sections 8.5 to 8.8.

**Performance:** The released model performs similarly to CHIVES (Supplementary Table 13). On the new cohort, the depletion of its top 5% of variants is 0.435 within genes and 0.748 genome-wide, against 0.437 and 0.750 for CHIVES. These differences are small but significant ($P = 0.02$ and $P < 0.0001$), and the released model remains ahead of the best published predictors (0.397 for AlphaMissense within genes and 0.667 for popEVE genome-wide; both $P < 0.0001$). In the six disease cohorts, its enrichment at the genome-wide top 5% does not differ significantly from that of CHIVES ($P \geq 0.08$) and is, as for CHIVES, the highest of the 19 methods in each cohort. This lead over the best published predictor is significant in SCHEMA ($P < 0.0001$) and Epi25 ($P = 0.0006$), but no longer in DDD (5.34 against 4.42 for MPC, $P = 0.08$; 5.62 and $P = 0.03$ for CHIVES). Over the three *de novo* cohorts, the gain over the best published predictor is 11% (95% CI −4 to 28%; $P = 0.14$), against 18% ($P = 0.02$) for CHIVES. On balanced ClinVar, the released model ranks second, on par with CPT (69.0 against 76.9; $P = 0.50$); on original ClinVar it ranks first and on fine-mapped GWAS eighth, as CHIVES.

**Other score thresholds and metrics:** At the top 10% and the top 1% of scores, no difference between the two models is significant in the six disease cohorts ($P \geq 0.24$), and their depletions on the new cohort differ by at most 0.004 (top 10%: 0.394 within genes and 0.643 genome-wide for the released model, against 0.397 and 0.644; top 1%: 0.492 and 0.874, against 0.495 and 0.874). By AUROC, AUPRC and partial AUROC (Section 8.6), the rank of the released model among the 19 methods is within two places of that of CHIVES on every dataset.

**Agreement with CHIVES:** The scores of the two models are highly correlated (Spearman $\rho = 0.98$ over all variants). Among the variants scored by all methods, 95% of the variants in the genome-wide top 5% of CHIVES are also in that of the released model, and 87% of those in its within-gene top 5%. The two models can therefore prioritize different variants within a gene, although their performance is similar.

**Calibration:** We calibrated the released model for the PP3 and BP4 criteria as in Section 8.8 (Supplementary Table 14). Like CHIVES, it reaches Strong evidence for pathogenicity and

Moderate evidence for benignity. Its PP3 thresholds are close to those of CHIVES (0.300, 0.603 and 0.753 for Strong, Moderate and Supporting evidence, against 0.305, 0.599 and 0.754), and 21.5% of P/LP variants reach Strong PP3 evidence, against 22.0% with CHIVES. Its BP4 thresholds differ more (0.971 and 1.120 for Supporting and Moderate evidence, against 0.948 and 1.152): 56% of B/LB variants reach Supporting BP4 evidence, against 65% with CHIVES, and 14% reach Moderate evidence, against 10%. The two robustness checks of Section 8.8 give the same results as for CHIVES: every evidence interval exceeds its target likelihood ratio among the variants first classified after January 2024, and with the population reference Moderate PP3 remains close to its target (4.9 against 5.79) while Supporting PP3 falls below it (1.5 against 2.41). Because the thresholds differ between the two models, those of Supplementary Table 14, and not those of Supplementary Table 11, apply to the released scores; the limitations of Section 8.8 apply to both.

**Availability:** The scores of the released model for all possible missense variants are distributed with the data bundle (Code and data availability of the main text).

**Supplementary Table 12 | Availability and terms of use of the predictors, datasets and features.** Terms of use: license or terms stated by the source for the scores or data used in this study; in the bundle, each source keeps its own terms and should be cited when used. Open bundle (✓): distributed in the open data bundle (Code and data availability of the main text); –: not distributed, to be obtained from its source (Supplementary Tables 2, 5 and 7), except the expected counts, which will be released with a forthcoming version of gnomAD.

| Category | Resource | Terms of use | Open bundle |
|---|---|---|---|
| Published predictors (Supplementary Table 2) | AlphaMissense | CC BY 4.0 | ✓ |
| | CADD | Free for non-commercial use; commercial use requires a license | – |
| | CPT | CC BY 4.0 | ✓ |
| | ESM-1b | CC BY-NC 4.0 | ✓ |
| | ESM-1v | MIT | ✓ |
| | EVE | MIT | ✓ |
| | gMVP | MIT (code); no license stated for the scores | ✓ |

| | | | |
|---|---|---|---|
| | GPN-MSA | MIT | ✓ |
| | M-CAP | CC BY-NC 4.0 | – |
| | MisFit-D, MisFit-S | CC BY 4.0 | ✓ |
| | MPC | No license stated for the scores | ✓ |
| | phyloP | Freely usable (UCSC Genome Browser) | ✓ |
| | PolyPhen-2 | Free for academic research use | ✓ |
| | popEVE | No license stated for the scores | ✓ |
| | PrimateAI-3D | Illumina academic license, which restricts reuse | – |
| | REVEL | Free for non-commercial use; other uses require the authors' agreement | – |
| | SIFT | GPL-3.0 (code); no license stated for the scores | ✓ |
| Additional predictors (Supplementary Table 5) | VEST4 | Free for non-commercial use (dbNSFP academic release) | – |
| | BayesDel, ClinPred, MetaRNN | dbNSFP academic release (CC BY-NC-ND 4.0) | – |
| | VARITY | No license stated for the scores | – |
| Benchmarks and counts (Supplementary Table 3) | ClinVar | Public domain | ✓ |
| | gnomAD (observed counts, mutation rates, LOEUF) | CC0 | ✓ |
| | Expected counts (gnomAD and de novo cohorts) | To be released with a forthcoming version of gnomAD | – |
| | UK Biobank (aggregate counts of the old cohort) | Aggregate data, under the UK Biobank access procedures | ✓ |
| | DDD, CHD, ASD | De novo variants from the supplementary tables of the original studies | ✓ |
| | SCHEMA, Epi25 | Variant-level results from the consortium browsers | ✓ |
| | ASC | CC BY 4.0 | ✓ |
| | Fine-mapped GWAS | Public fine-mapping results | ✓ |
| | ProteinGym | MIT; each assay keeps the terms of its publication | ✓ |
| Residue features (Supplementary Table 7) | AlphaFold (pLDDT, solvent accessibility) | CC BY 4.0 | ✓ |
| | FoldX $\Delta\Delta G$ | FoldX academic license | – |
| | MobiDB (disorder) | CC BY 4.0 | ✓ |

| | | | |
|---|---|---|---|
| | AF2BIND (binding pockets) | MIT | ✓ |
| | UniProt (domains, regions, sites, modifications) | CC BY 4.0 | ✓ |
| | G2P portal (secondary structure, interactions, druggability) | No license stated | ✓ |
| | PhosphoSitePlus, via the G2P portal (post-translational modifications) | Non-commercial use; redistribution requires the provider's agreement | – |
| | Amino-acid properties | Computed from the sequence | ✓ |
| CHIVES | Released model (Supplementary Note 8.9) | CC BY 4.0 | ✓ |

**Supplementary Table 13 | Performance of the released model and of CHIVES.** Released model: CHIVES trained without CADD, M-CAP, PrimateAI-3D, REVEL and FoldX $\Delta\Delta G$. Values as in Supplementary Table 9 (top 5% of scores, variants scored by all 18 published predictors), with two more datasets: original ClinVar (genome-wide) and fine-mapped GWAS (top 5% of the dataset). P, between models: two-sided P value of the difference between the released model and CHIVES. Best published predictor: highest value among the 18 published predictors, with the two-sided P value of its difference from the released model. Tests as in Supplementary Table 9 (delta method clustered by gene for gnomAD; paired bootstrap over genes, 10,000 replicates, for the other datasets).

| Dataset | CHIVES | Released model | P, between models | Best published predictor | Predictor | P, released model vs best published |
|---|---|---|---|---|---|---|
| gnomAD new cohort, within genes | 0.437 | 0.435 | 0.02 | 0.397 | AlphaMissense | <0.0001 |
| gnomAD new cohort, genome-wide | 0.750 | 0.748 | <0.0001 | 0.667 | popEVE | <0.0001 |
| DDD | 5.62 | 5.34 | 0.30 | 4.42 | MPC | 0.08 |
| CHD | 2.20 | 2.00 | 0.08 | 1.99 | MPC | 0.98 |
| ASD | 2.53 | 2.38 | 0.25 | 2.26 | MPC | 0.66 |
| SCHEMA | 1.51 | 1.52 | 0.32 | 1.39 | MPC | <0.0001 |
| Epi25 | 1.24 | 1.24 | 0.66 | 1.17 | MPC | 0.0006 |
| ASC | 1.22 | 1.24 | 0.40 | 1.17 | popEVE | 0.17 |
| Balanced ClinVar (within genes) | 72.7 | 69.0 | 0.59 | 76.9 | CPT | 0.50 |

| | | | | | | |
|---|---|---|---|---|---|---|
| ClinVar | 176 | 175 | 0.92 | 143 | AlphaMissense | 0.04 |
| Fine-mapped GWAS | 2.16 | 2.16 | 1.00 | 2.63 | REVEL | 0.10 |

**Supplementary Table 14 | Calibration of the released model for the PP3 and BP4 criteria.** As Supplementary Table 11, for the scores of the released model (predicted O/E). These thresholds, and not those of Supplementary Table 11, apply to the released scores.

| Evidence | Required LR | Threshold (2026) | Threshold (2019) | P/LP / B/LB (%) | New variants, LR (95% CI) | Population reference, LR |
|---|---|---|---|---|---|---|
| PP3 Very Strong | 1,124 | Not reached | Not reached | – | – | – |
| PP3 Strong | 33.5 | ≤ 0.300 | ≤ 0.384 | 21.5 / 0.2 | 93.3 (76.6–116.7) | ≥ 58 |
| PP3 Moderate | 5.79 | ≤ 0.603 | ≤ 0.626 | 45.9 / 2.0 | 12.1 (11.2–13.0) | 4.92 (4.49–6.51) |
| PP3 Supporting | 2.41 | ≤ 0.753 | ≤ 0.749 | 59.1 / 5.4 | 3.78 (3.57–4.05) | 1.54 (1.52–1.60) |
| BP4 Supporting | 0.416 | ≥ 0.971 | ≥ 0.977 | 12.4 / 56.1 | 0.225 (0.216–0.233) | 0.343 (0.329–0.348) |
| BP4 Moderate | 0.173 | ≥ 1.120 | ≥ 1.349 | 1.6 / 14.1 | 0.063 (0.048–0.079) | 0.145 (0.137–0.148) |
| BP4 Strong | 0.030 | Not reached | Not reached | – | – | – |

#### 8.10 Limitations and potential sources of bias

Although CHIVES is trained without clinical labels, some of its inputs may indirectly carry information from clinical or disease datasets.

- **ClinVar circularity:** ClinVar benign classifications often rely on gnomAD allele frequencies, creating an indirect overlap with the training data of CHIVES. In addition, several input predictors use clinical labels (Supplementary Table 2): MPC and gMVP were trained on ClinVar labels and AlphaMissense was tuned on them, REVEL, M-CAP and PolyPhen-2 were trained on other curated disease mutations, CADD uses PolyPhen-2 as an input, and MPC also uses DDD-derived gene labels, so CHIVES may inherit information from these datasets through its inputs.
- **Independent evaluation:** the *de novo* (DDD, CHD, ASD) and case–control (SCHEMA, Epi25, ASC) cohorts avoid the ClinVar–gnomAD circularity described above, making

them the cleanest independent benchmarks, although some input predictors have used DDD information. The controls of SCHEMA and Epi25, however, overlap gnomAD v2 and the old cohort more than their cases, which favors CHIVES; these two cohorts are therefore also evaluated on the variants absent from the old cohort (Supplementary Note 3.3).
