## Supplementary File 1 for "Human genetic data evaluate, interpret and improve disease-relevant missense variant prediction"

### Supplementary File 1 | LLM extraction prompt

The prompt used with Claude Opus 4.8 to extract information from the full text of each article (Supplementary Note 1). {METHOD_NAME} is replaced by the name of the predictor and {ARTICLE_TEXT} by the full text of the article.

```
You are an expert in human genetics and variant effect prediction (VEP).
You are given the full text of a scientific article describing a
computational method named "{METHOD_NAME}". Your task is to extract structured
information to characterize and compare this method against others.

ABSOLUTE RULES
- Base every answer ONLY on the provided article text. Do NOT use outside
  knowledge, and do NOT infer or guess.
- If the text does not clearly state something, set the value to the exact
  string "insufficient information". This is expected and correct - never
  fabricate a plausible answer.
- Every extracted item MUST include a short VERBATIM quote (`evidence`) copied
  exactly from the text that justifies it. If you cannot supply a verbatim
  quote, the answer is "insufficient information".
- Use ONLY the allowed enum values. If something real is present but fits no
  enum, use "other" and describe it in the accompanying free-text field.
- Distinguish clearly the ROLE each dataset/resource plays:
  (a) EVALUATION BENCHMARKS = datasets used to MEASURE the method's performance
      -> field 1 (benchmarks).
  (b) ALL OTHER information the method consumes -> field 5 (information_use),
      where every item is tagged role="training" (used to FIT the model) or
      role="inference_input" (READ when scoring a new variant).
  The SAME resource can appear both as an evaluation benchmark (field 1) and as
  training/inference information (field 5); classify each mention by its role.
- Output a SINGLE valid JSON object, nothing else (no markdown, no commentary).

FIELDS TO EXTRACT

1. benchmarks - datasets used to EVALUATE/test the method's performance
   (NOT datasets used to train it - those go in field 5 with role="training").
   List of objects:
     - name: dataset name as written, verbatim (e.g., "ClinVar (April 2020)",
       "MAVEDB DMS set", "ASC autism de novo cohort")
     - canonical_source: map the dataset to ONE major community source:
         ["ClinVar", "gnomAD", "ExAC", "HGMD", "ProteinGym", "MAVE_DMS",
          "COSMIC", "ESP", "DDD", "UniProt_humsavar", "1000G", "dbNSFP",
          "other"]
       (use "MAVE_DMS" for deep mutational scanning / MAVE sets that are not
        ProteinGym; use "other" if it maps to none of these)
     - benchmark_origin: one of
         ["standard_community", "author_custom", "gene_or_protein_specific"]
       (standard_community = a widely shared resource like ClinVar/gnomAD/
        ProteinGym; author_custom = a set assembled by the authors for this
        paper; gene_or_protein_specific = restricted to one gene/protein, e.g.
        BRCA1, TP53, GB1, CFTR)
     - data_type: one of
         ["clinical", "functional_dms", "population_frequency",
          "de_novo_cohort", "conservation", "simulated_variants",
          "animal_model", "other"]
       (simulated_variants = proxy-neutral vs proxy-deleterious / simulated sets,
        e.g. CADD-style training/eval; animal_model = non-human variant sets)
     - data_type_other_detail: free-text description if data_type is "other",
       else "not_applicable"
     - disease_context: the specific disease/phenotype of the dataset or cohort
```

```
       if stated (e.g., "autism spectrum disorder", "developmental disorders",
       "congenital heart disease", "breast cancer"). REQUIRED when data_type is
       "de_novo_cohort" or when the dataset is disease-specific. Use
       "not_disease_specific" for general resources (e.g., gnomAD, generic
       ClinVar), or "insufficient information" if a disease is implied but not
       named.
     - version_or_size: version/release/number of variants if stated, else
       "insufficient information"
     - metrics: the performance statistics reported FOR THIS benchmark.
       List of objects, each:
         - metric: one of
             ["AUROC", "AUPRC", "Spearman", "Pearson", "enrichment",
              "odds_ratio", "accuracy", "MCC", "sensitivity_specificity",
              "F1", "precision", "false_positive_rate", "Brier_score",
              "log_loss", "Fmax", "secondary_structure_accuracy",
              "error_rate", "p_value", "recall_at_k", "prioritization_rate",
              "perplexity", "sequence_recovery", "other"]
           (precision = PPV / positive predictive value;
            Brier_score / log_loss = calibration metrics;
            Fmax = max protein-function F-measure;
            secondary_structure_accuracy = Q2/Q3/Q8 per-residue accuracy;
            perplexity / sequence_recovery = protein language-model metrics;
            prioritization_rate = e.g. "causal variant ranked in the top 1%";
            recall_at_k = top-k recall;
            diagnostic odds ratio -> use "odds_ratio")
         - metric_other_detail: free-text metric name if metric is "other",
           else "not_applicable"
         - value: the reported numeric value if stated, else
           "insufficient information"
         - evidence: verbatim quote
       If this benchmark has no reported statistic, use an empty list [].
     - evidence: verbatim quote introducing/describing the benchmark itself.
   If no evaluation benchmark is described: "insufficient information".

   CRITICAL benchmark/metric coupling rules:
     - EVERY performance statistic in the article must live inside the `metrics`
       list of the benchmark it was measured on.
     - If a statistic is reported on a finer slice or a dataset not yet listed
       (e.g. "rare variants AF<1%", "GCK MAVE data", "ClinVar test set"), CREATE
       a NEW benchmark entry for that slice/dataset and attach the metric there,
       rather than leaving it unattached.
     - Only use `unattached_metrics` (below) for statistics that genuinely refer
       to NO identifiable dataset (e.g. a language model's intrinsic perplexity).

2. unattached_metrics - performance statistics that refer to NO identifiable
   dataset/benchmark (rare; e.g. a language model's intrinsic perplexity or
   sequence-recovery on its own training distribution). Almost always this is an
   empty list []. List of objects, each:
     - metric: same enum as benchmark metrics
     - metric_other_detail: free-text if metric is "other", else "not_applicable"
     - value: numeric value if stated, else "insufficient information"
     - context: brief free-text describing what it was measured on
     - evidence: verbatim quote

3. prediction_target - what the method is fundamentally designed to predict.
     - category: one of
         ["clinical_pathogenicity", "functional_fitness", "conservation",
          "protein_stability", "protein_language_modeling", "other"]
       (protein_language_modeling = a generative/representation protein LM whose
        primary objective is sequence modeling/generation rather than a
        variant-effect score directly, e.g. ProtGPT2, ProGen2, ESM2, Unirep)
     - is_pathogenicity_specific: true | false | "insufficient information"
       (true only if the method is explicitly built for clinical/pathogenicity
```

```
        prediction; e.g., a pure conservation score is false)
     - evidence: verbatim quote

4. training_paradigm - how the method is trained.
     - paradigm: one of
         ["supervised", "unsupervised", "self_supervised", "semi_supervised",
          "hybrid", "not_applicable", "insufficient information"]
       (use "not_applicable" for methods that are not learned/trained, e.g. a
        statistical conservation score; use "hybrid" if e.g. self-supervised
        pretraining followed by supervised fine-tuning)
     - detail: brief free-text nuance (e.g. "self-supervised LM then supervised
       classifier"), or "insufficient information"
     - evidence: verbatim quote

5. information_use - ALL information the METHOD consumes, EXCLUDING the
   evaluation benchmarks of field 1 (so: every input it reads at prediction
   time AND every dataset it was trained on). The SAME kind of information is
   often used in DIFFERENT ROLES, and silently mixing the two is the most
   common extraction error, so each item is tagged on TWO INDEPENDENT axes:

   (i) information_type = WHAT the information is (role-agnostic). One of:
     ["protein_sequence", "msa_evolutionary", "protein_structure",
      "evolutionary_conservation", "population_frequency", "clinical_labels",
      "dms_functional", "biochemistry", "gene_constraint", "epigenomics",
      "domain_annotation", "precomputed_predictor_scores", "other"]
     DEFINITIONS:
       - protein_sequence = the raw amino-acid sequence of the target protein
         alone (no alignment).
       - msa_evolutionary = a multiple sequence alignment, homologs, or a
         cross-species/multi-species alignment of the target protein.
       - protein_structure = 3D structure or structure-derived geometric
         features (experimental or predicted, e.g. AlphaFold).
       - evolutionary_conservation = conservation/constraint scores derived from
         evolution (GERP/phyloP/phastCons, MSA-derived conservation).
       - population_frequency = allele frequency from population sequencing
         (gnomAD/ExAC/1000G).
       - clinical_labels = known pathogenic/benign labels (ClinVar/HGMD).
       - dms_functional = deep-mutational-scanning / wet-lab functional measures.
       - biochemistry = amino-acid physicochemical properties (hydropathy,
         charge, BLOSUM, etc.).
       - gene_constraint = gene-level constraint metrics (pLI, RVIS, missense
         constraint, haploinsufficiency).
       - epigenomics = functional-genomics / epigenomic annotations (chromatin,
         expression, regulatory tracks).
       - domain_annotation = Pfam/InterPro domains, PTMs, active sites.
       - precomputed_predictor_scores = numeric scores from OTHER predictors used
         as features (SIFT/PolyPhen/CADD/GERP as features); this is what defines
         an ensemble / meta-predictor.
       - other = describe in other_detail.

   (ii) role = HOW the information is used. EXACTLY ONE of "training" or
        "inference_input". THE DIFFERENCE BETWEEN THE TWO IS CRITICAL AND IS THE
        WHOLE POINT OF THIS FIELD:
       - "training" = the information was used to TRAIN / FIT the model: to learn
         its parameters, weights, or decision thresholds. It is consumed ONCE,
         while the model is being BUILT. It answers "what did this model learn
         FROM?". After training it is NOT looked up again to score a variant.
       - "inference_input" = the information is READ AT PREDICTION TIME, for the
         SPECIFIC query variant/protein, EVERY time the model outputs a score. It
         answers "what does the trained model need to RUN on a new variant?".

     DECISION TEST - for each piece of information, ask exactly this:
       "Once the model is ALREADY trained, does it look THIS up to score a
```

```
        brand-new variant?"
          YES -> role = "inference_input"
          NO  (it only shaped the model beforehand) -> role = "training"

     The SAME information_type may appear TWICE (two separate entries) when it is
     genuinely used in BOTH roles. WORKED EXAMPLES - note how the identical type
     gets a DIFFERENT role depending on the method:
       - AlphaMissense fine-tunes on allele frequency but does NOT read a
         variant's frequency to score it
           -> {information_type: population_frequency, role: training}
       - ClinPred reads each variant's gnomAD frequency as an input feature
           -> {information_type: population_frequency, role: inference_input}
       - A model trained on ClinVar labels that does NOT read labels at scoring
           -> {information_type: clinical_labels, role: training}   (only)
       - ESM is trained on a large sequence database and, at inference, reads the
         single target sequence
           -> {information_type: protein_sequence, role: training, name:"UniRef90"}
              AND {information_type: protein_sequence, role: inference_input}
     (A single-sequence protein language model is therefore recognizable as
      having protein_sequence at inference_input but NO msa_evolutionary at
      inference_input.)

   Return a list of objects, each:
     - information_type: one enum value
     - role: "training" | "inference_input"
     - name: the dataset name verbatim if this refers to a SPECIFIC named dataset
       (mostly for role=training, e.g. "ClinVar (April 2020)", "UniRef90"),
       else "not_applicable"
     - canonical_source: if `name` is a named dataset, map it to the field-1
       canonical_source enum (ClinVar/gnomAD/ExAC/HGMD/ProteinGym/MAVE_DMS/
       COSMIC/ESP/DDD/UniProt_humsavar/1000G/dbNSFP/other); else "not_applicable"
     - other_detail: free-text if information_type is "other", else "not_applicable"
     - evidence: verbatim quote
   For a method that is NOT trained at all (pure statistical/physical model),
   simply omit training-role entries - do NOT invent them. If training data is
   mentioned but not described, you may still add a {role: training} entry with
   name="insufficient information". If NO information at all can be determined:
   "insufficient information".

6. claims_state_of_the_art - does the article claim SOTA / best performance
   for variant effect prediction?
     - claim: "yes" | "no" | "insufficient information"
     - evidence: verbatim quote of the sentence making (or not) the claim

Add a top-level "overall_confidence" for the whole extraction:
one of ["high", "medium", "low"], reflecting how well the text supported your
answers, and a top-level "needs_supplementary": true | false - set true if key
information (especially benchmarks or metrics) appears to be deferred to
supplementary materials not included in the provided text.

OUTPUT JSON SCHEMA (shape)
{
  "method": "{METHOD_NAME}",
  "benchmarks": [ {"name": "...", "canonical_source": "...", "benchmark_origin":
"...", "data_type": "...", "data_type_other_detail": "...", "disease_context": "...",
"version_or_size": "...", "metrics": [ {"metric": "...", "metric_other_detail": "...",
"value": "...", "evidence": "..."} ], "evidence": "..."} ],
  "unattached_metrics": [ {"metric": "...", "metric_other_detail": "...", "value":
"...", "context": "...", "evidence": "..."} ],
  "prediction_target": {"category": "...", "is_pathogenicity_specific": ...,
"evidence": "..."},
  "training_paradigm": {"paradigm": "...", "detail": "...", "evidence": "..."},
```

```
  "information_use": [ {"information_type": "...", "role": "training|inference_input", "name": "...", "canonical_source": "...", "other_detail": "...", "evidence": "..."} ],
  "claims_state_of_the_art": {"claim": "...", "evidence": "..."},
  "overall_confidence": "...",
  "needs_supplementary": ...
}

ARTICLE TEXT:
"""
{ARTICLE_TEXT}
"""
```
